# Broad and deep dissection of Alzheimer’s disease loci through integrative xQTL modeling

**DOI:** 10.64898/2026.12.10.26370174

**Authors:** Gao. Wang, Philip L. De Jager

**Affiliations:** The Alzheimer’s Disease Functional Genomics (FunGen-AD) Consortium

## Abstract

Genome-wide association studies (GWAS) identify disease-associated regions but often leave unclear which variants act through which genes, molecular traits and cell types. To connect disease signals to molecular changes, we analyzed 77 datasets across eight modalities through *FunGen-xQTL* and its 15 companion studies. Here we use new fine-mapping and multi-trait colocalization methods to localize regulatory effects to variant sets and propose defining each effect as one molecular quantitative trait locus (xQTL) discovery. Using this unit reduced the reported xQTL count 169-fold relative to significant marginal associations, yet standardized effects on Alzheimer’s disease (AD) heritability were 10 times as large for fine-mapped xQTL annotations as for matched marginal annotations. Joint models improved localization, yielded 51-fold enrichment of AD heritability, and distinguished shared regulation from spurious sharing due to linkage disequilibrium. By combining GWAS fine-mapping with joint GWAS–xQTL analysis, we identified 226 candidate AD loci, 95 beyond GWAS alone. Suggestive GWAS loci prioritized by xQTL showed 9.9-fold enrichment for genome-wide significance in a larger GWAS versus matched controls. Across all candidate loci, 198 had localized molecular support, and we prioritized 187 candidate genes. At *TMEM106B*, the AD signal linked cortical protein abundance to *CTSB* expression and lysosomal gene programs in excitatory neurons. Near *APOE*, xQTL-guided mapping supported previously reported modifiers and linked an age-at-onset modifier to *APOC1* mediation.

## Introduction

Biobank-scale genome-wide association studies (GWAS) now generate many association summaries across correlated variants for complex traits such as disease susceptibility. Studies of molecular quantitative trait loci (QTL) in the human brain have mapped genetic effects on gene expression in bulk tissue and individual cell types^1,2^, as well as on RNA splicing^3^, protein abundance^4^ and chromatin accessibility^5^. Many molecular traits remain unmeasured in relevant cell types, and integration across modalities remains limited (**Table S1**). The molecular mechanisms underlying many Alzheimer’s disease (AD) susceptibility loci remain largely unresolved^6,7^.

Even when the relevant traits are measured, conventional analyses still count significant marginal associations as QTL discoveries and follow up GWAS loci one molecular trait at a time using pairwise colocalization^8^ or standard transcriptome-wide association studies (TWAS)^9^. These analyses can nominate several genes at a locus without distinguishing a shared variant from distinct variants in linkage disequilibrium (LD)^10^. At *APOE*, even small errors in the LD reference can produce spurious signals near the large *ε*4 effect^11^. Resolving candidate molecular cascades requires separating shared regulation from LD-induced pleiotropy.

Building on an earlier xQTL map of the dorsolateral prefrontal cortex^12^, the FunGen-AD Consortium launched *FunGen-xQTL* to link GWAS signals to specific molecular effects. In this report and 15 companion studies, we assembled a population-scale, multimodal brain and immune resource^13^ (**Figure 1b**; **Table S2**). We profiled molecular traits such as site-specific glycopeptide abundance^14^, defined additional phenotypes from RNA data, including cell-type-specific splice-site usage and gene expression programs^15,16^, and developed statistical methods to localize genetic effects and test which effects are shared across traits. We propose counting one *xQTL* discovery whenever a regulatory effect on any molecular trait can be localized to a set of tightly linked variants likely to contain the variant underlying the signal (**Figure 1a**). First, we fine-map GWAS and both *cis* and *trans* xQTL signals to *credible sets*, accounting for LD reference mismatch in GWAS so that disease and molecular signals can be compared at the variant level^17–19^. Second, we jointly analyze molecular traits to distinguish shared regulation from context-specific effects and LD-induced pleiotropy, and report each shared signal as a *colocalization confidence set* of candidate variants^16,20^. Third, we reuse posterior probabilities, variant sets and effect estimates to identify candidate disease loci and prioritize variants and genes^13,21,22^ (**Figure 1e**).

**Figure 1:**
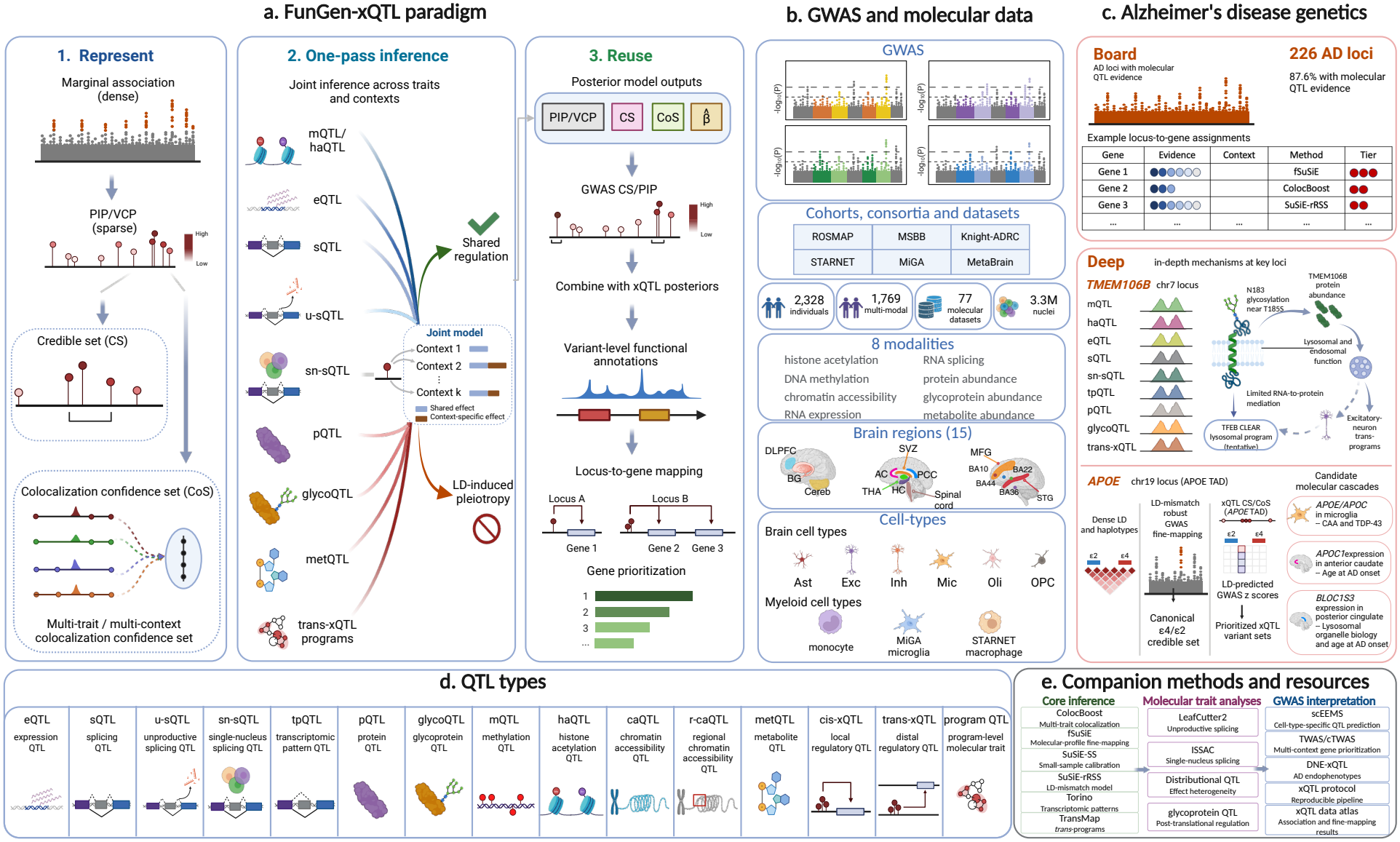
FunGen-xQTL paradigm for broad and deep interpretation of GWAS loci. **a**, Fine-mapping reports posterior inclusion probabilities (PIPs) and credible sets (CS) for individual effects; colocalization reports variant colocalization probabilities (VCPs) and colocalization confidence sets (CoS) for shared effects. MaxPIP and MaxVCP summarize variant-level evidence across traits and contexts. Posterior probabilities, sets and effect estimates are used with fine-mapped GWAS to interpret variants, loci and genes. **b,** AD GWAS datasets and molecular data by cohort, modality, brain region and cell type. Ast, astrocytes; Exc, excitatory neurons; Inh, inhibitory neurons; Mic, microglia; Oli, oligo-dendrocytes; OPC, oligodendrocyte precursor cells. **c,** AD locus coverage and mechanistic examples at *TMEM106B* and *APOE*. **d,** QTL terminology. **e,** Companion studies grouped by statistical methods, molecular trait analyses and resources for GWAS interpretation.

AD offers a demanding but tractable setting to demonstrate our approach because AD GWAS have implicated about a hundred regions, many with noncoding signals^6,7,23–25^. This is enough to warrant genome-wide integration with brain and immune xQTL data^2,12^ yet few enough to examine each signal individually. Although some brain eQTL effects vary with disease status^26^, xQTL maps from the aging brain remain informative for interpreting AD risk loci^8^. By fine-mapping GWAS signals and integrating xQTL evidence, we distinguished multiple signals within some regions and localized 226 candidate loci, including loci not resolved by GWAS alone. We prioritized 187 candidate genes with localized *cis*-xQTL support, including candidates not nominated by existing AD gene catalogs or brain QTL resources^2,9,27^. At *TMEM106B*, the AD signal linked protein abundance in human cortex to gene programs in excitatory neurons. At *APOE*, we nominated target genes and cell types for regulatory signals beyond the canonical *ε*4 and *ε*2 effects (**Figure 1c**).

## Results

### What counts as a molecular QTL?

The FunGen-xQTL Atlas, described as our companion resource^13^, provides xQTL data across brain regions and cell types. Here, we incorporated peripheral immune-cell data and additional molecular measurements, reanalyzing 77 datasets from 2,328 participants across eight molecular modalities with single- and multi-trait models (**Figure 1b,d**; **Methods**). The RNA analyses included bulk and single-nucleus expression and splicing, transcriptomic patterns and gene expression programs; the other datasets covered DNA methylation, histone acetylation, chromatin accessibility, protein and glycoprotein abundance, and brain metabolites. QTL types and methods are summarized in **Table S3**. Alongside the atlas summaries, we provide fitted xQTL and AD GWAS models for reanalysis, as well as variant annotations and the integrated AD locus-to-gene table (see **Data Availability**).

Across these datasets, we defined a molecular QTL discovery as a regulatory effect localized to a set of candidate variants instead of an individual marginal variant–trait association (**Figure 1a**). We used the same representation for *cis* and *trans* xQTL. For each regulatory effect, fine-mapping returned posterior inclusion probabilities (PIPs), posterior effect estimates and a 95% credible set (CS). To localize effects shared across molecular traits, we developed *ColocBoost*^20^, a multi-trait colocalization method that estimates variant colocalization probabilities (VCPs) and reports a 95% colocalization confidence set (CoS) for each shared effect. We call a QTL *detectable* when its 95% CS or CoS is localized to a high-LD variant set (*|r| >* 0.8), and *mappable* when the detectable set contains *three or fewer* variants, narrowing experimental follow-up (**Methods**; **Figure 2a**). Unless otherwise noted, we counted each detectable set as one xQTL discovery.

**Figure 2:**
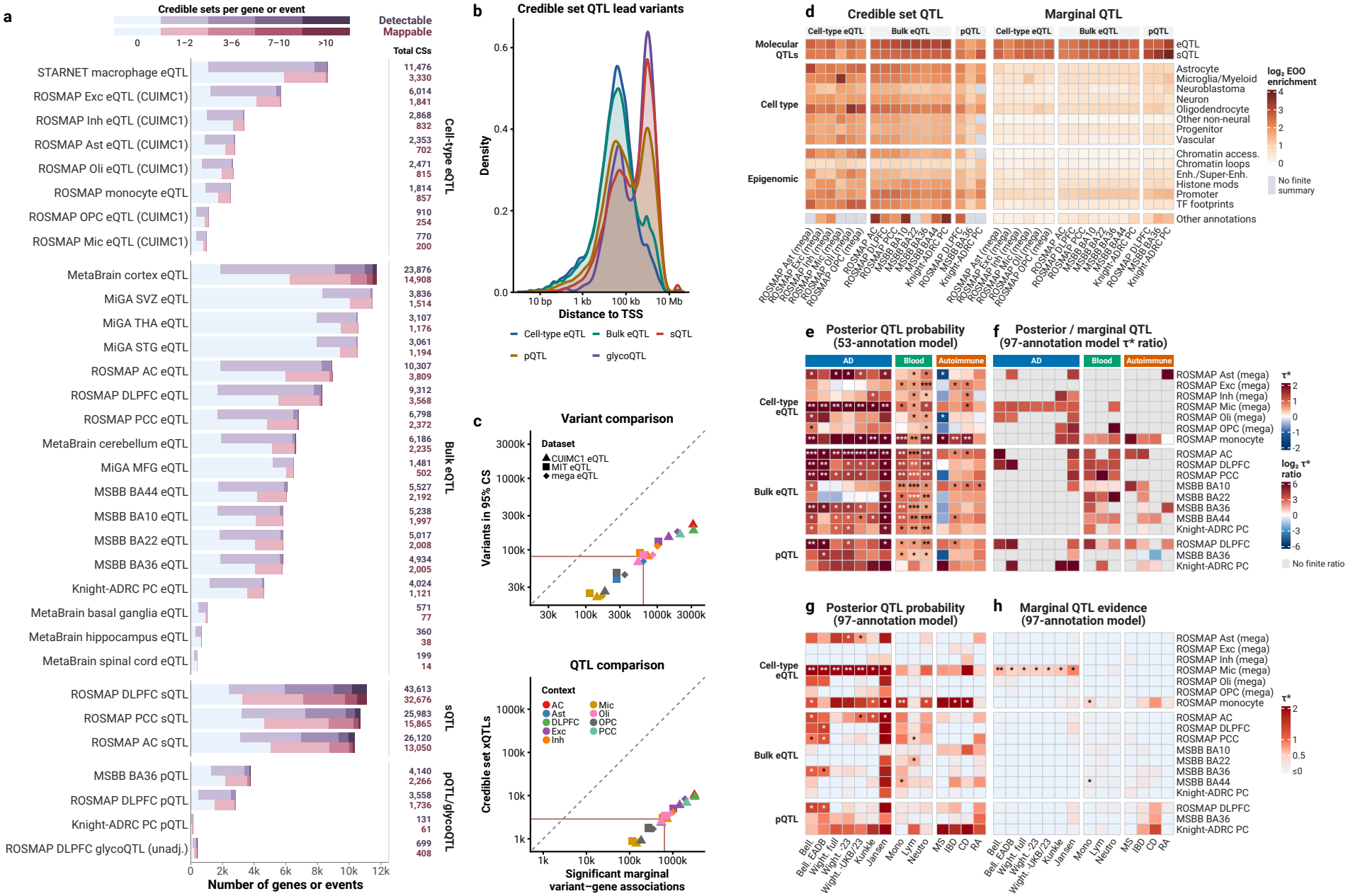
Credible set xQTL localize regulatory variation across molecular modalities. **a**, Bars count genes or events; numbers at right count credible sets. Purple marks detectable QTL and red the mappable subset (*≤* 3 variants per set). Shades indicate sets per gene or event; light blue marks cumulative PIP *≥* 0.95 without a set in that category. **b,** Density of log_10_(*d* + 1), where *d* is the absolute distance (bp) from the highest-PIP variant in each 95% credible set to the target gene’s transcription start site (TSS). **c,** Marginally significant variant–gene associations versus variant records in 95% credible sets (upper) or credible set QTL (lower). Color denotes context and shape denotes expression dataset. Dashed diagonals mark equal counts; red lines mark medians across contexts. See **Extended Data** Figure 1d and **Figure S1a**. **d,** Mean log_2_ excess-of-overlap (EOO) enrichment in functional annotations for credible set and matched marginal QTL. Gray indicates no track in the category with finite log_2_ EOO and nominal *P <* 0.05. **e,** Standardized stratified LD score regression coefficients (*τ^∗^*) for posterior QTL annotations weighted by PIP or VCP under the 53-annotation baseline model. **f,** log_2_ ratio of posterior to matched marginal QTL *τ^∗^* from **g,h**. Gray indicates that either estimate is nonfinite or non-positive. **g,h,** *τ^∗^* for posterior QTL (**g**) and matched binary marginal QTL (**h**) under the 97-annotation model. Asterisks denote absolute coefficient z scores *>* 1.96 (*), *>* 3.3 (**) and *>* 4.4 (***) in **e,g,h**. See **Figure S2.**

*SuSiE*^28^ and *mvSuSiE*^29^ provided the default gene-level fine-mapping model, while companion methods addressed calibration in small-sample xQTL studies^18^ and fine-mapped spatially structured molecular profiles with *fSuSiE*^17^. To summarize the evidence for each variant across genes, contexts and modalities, we used its maximum PIP across molecular traits (MaxPIP) and its maximum VCP across *ColocBoost* colocalization events (MaxVCP; **Methods**).

### Posterior xQTL models localize regulatory effects and annotate variants

With localized effects as the unit of discovery, we used credible sets to narrow the list of candidate variants and posterior probabilities to annotate variants beyond those sets. Among 695,627 molecular features analyzed by single-context fine-mapping, 312,307 across 18,195 coding genes showed evidence of *cis* regulation (summed variant PIPs *≥* 0.95), and we identified 266,084 detectable *cis*-xQTL (**Table S4**). Gene-level credible sets had a median size of four variants; 48.7% contained three or fewer and were classified as mappable (**Figure S1b**). For the gene-level traits summarized in **Figure 2a**, the search space combined the conventional *±*1 Mb *cis*-window with DLPFC- and hippocampus-informed topologically associating domains (TADs, discrete chromatin regions) and their boundary regions^13,30^. Approximately 8% of gene-level credible sets were captured in the TAD-informed search regions outside the conventional *±*1 Mb window (**Figure 2b**). To capture shared regulation of neighboring genes, we used *mvSuSiE*^29^ to jointly fine-map genes within the same TAD-informed regions (**Methods**), identifying 7,537 multi-gene xQTL compared with 5,408 implied by overlapping single-gene credible sets. Of these multi-gene xQTL, 40.2% were linked to three or more genes, consistent with coordinated *cis* regulation of neighboring genes.

To benchmark credible set QTL against conventional marginal QTL discovery, we compared fine-mapping with permutation-based testing and the two-stage Bonferroni-FDR procedure^13^ (**Figure S1c**). At the gene–context level, fine-mapping yielded 71.0% as many discoveries as permutation testing and recovered 80.7% of those detected by Bonferroni-FDR (**Extended Data Figure 1a**). The gene–context pairs not recovered by fine-mapping still had a median PIP sum of 0.80 (**Extended Data Figure 1b**). Phenotype permutations in ROSMAP gave an empirical FDR of 0.8–1.1% for *cis* credible set QTL, consistent with a conservative discovery rule (**Supplementary Methods**). Conversely, among genes with credible set QTL, 5.7% were not called by Bonferroni-FDR, and of the 692 that permutation testing did not detect and for which we had matched *P* values, 81.4% had nominal *P <* 10*^−^*^5^ at the highest-PIP credible set variant in at least one context (**Extended Data Figure 1c**). At the variant–gene level, a single regulatory effect can produce several significant marginal associations with the same gene through LD. Fine-mapping modeled the correlated variants jointly, yielding 6.45-fold fewer candidate variant records in 95% credible sets and 169-fold fewer credible set QTL than the number of significant marginal variant–gene associations from Bonferroni-FDR (**Methods**; **Extended Data Figure 1d**). These credible set discoveries focused functional follow-up on individual regulatory effects and their candidate variants.

We fine-mapped *trans* effects on individual molecular traits genome-wide but found in permutation tests that this approach did not consistently achieve nominal FDR control^16^. We therefore developed *TransMap*, which improves power to detect weak *trans* effects by representing co-regulatory activity across genes as quantitative program-level traits and uses multi-trait colocalization to identify shared *trans*-xQTL, yielding an empirical FDR of 0.4–1.34% in ROSMAP, where the sample size is sufficiently large for *trans*-xQTL mapping (**Supplementary Methods**). Genome-wide fine-mapping still provided continuous MaxPIP annotations, including for variants outside reported sets. These annotations were concordant across donor splits and captured complex-trait heritability^16^.

To assess whether localization increased functional specificity, we compared excess of overlap (EOO) for credible set and marginal xQTL across 1,150 neural and immune annotation tracks from FILER, including ChIP-seq and ATAC-seq peaks, chromatin contacts and existing QTL annotations^31^ (**Methods**). Credible set xQTL showed higher relative EOO in brain-specific functional categories across bulk and cell-type-specific contexts, with the largest gains in cell-type-specific annotations (**Figure 2d**). The EOO ratio for credible set versus marginal xQTL had a median of 2.7 (maximum 4.8) for microglia-related annotations and 2.9 (maximum 4.5) for astrocyte-related annotations. Multi-gene xQTL were more enriched at enhancers (e.g., 49.3-fold for microglial eQTL in a PU.1 track, *P* = 6.04 *×* 10*^−^*^4^) than promoter-enhancer contact regions (28.3-fold in the corresponding track, *P* = 1.57 *×* 10*^−^*^6^; **Figure S2d**).

Using PIPs and VCPs as continuous annotations that extend beyond the reported sets, we quantified their association with GWAS heritability and assessed what they added beyond established functional annotations. Stratified LD score regression showed strong positive standardized effects after adjustment for the 53-annotation baseline model (v1.2), which includes coding regions, conserved sequences and regulatory elements^32^ (**Methods**; **Figure 2e**). Higher posterior xQTL scores were still associated with greater per-SNP heritability for AD and other brain, blood and autoimmune traits, even after accounting for 97 existing annotations in baseline-LD (v2.2)^33^, including those from earlier eQTL fine-mapping studies^34^ (**Figure 2g**; **Figure S2**). Under the same model, matched marginal QTL annotations showed weaker effects, with the AD signal largely limited to microglia (**Figure 2h**), and posterior xQTL annotations had a median 9.06-fold higher *τ^∗^* (conditional standardized effect on heritability) across annotation-trait pairs with positive estimates for both annotation types (**Figure 2f**). For brain single-context eQTL annotations across seven AD GWAS, the median was 9.88-fold.

To use this information to improve xQTL localization and link more molecular traits to GWAS loci, we developed *scEEMS*, which uses functional annotations to score candidate variants for each gene in each cell type with training labels derived from eQTL PIPs^35^. Variants with high *scEEMS* scores were enriched for AD heritability, and using these scores as eQTL fine-mapping priors increased the number of cell type–gene pairs colocalizing with signals from the AD GWAS by Bellenguez et al.^6^ from 43 with a uniform prior to 52.

### Multi-trait models localize effects and separate shared regulation from LD-induced pleiotropy

We used two complementary multi-trait methods, *mvSuSiE* to localize variants affecting at least one trait and *ColocBoost* to identify which traits share a genetic signal. By borrowing information across bulk and single-nucleus ROSMAP expression contexts, *mvSuSiE*^29^ detected 2.2-fold more 95% eQTL credible sets and 1.4-fold more mappable sets than single-context fine-mapping (**Figure 3a,b**). The resulting multi-context posterior annotation showed a mean 27-fold enrichment of SNP heritability across 74 GWAS and 51-fold enrichment across the seven AD GWAS (**Extended Data Figure 2**). Multi-context annotations remained associated with per-SNP heritability after accounting for matched single-context annotations (**Methods**; **Figure 3d**). Among ROSMAP molecular traits, we identified 37,673 colocalization events spanning 12,623 genes (**Figure 3a**). Events involved a mean of 3.7 molecular traits and had a median CoS size of three variants; 53.6% were mappable, and 7.4% lay in TAD-informed search regions outside the conventional *±*1 Mb *cis*-window.

**Figure 3:**
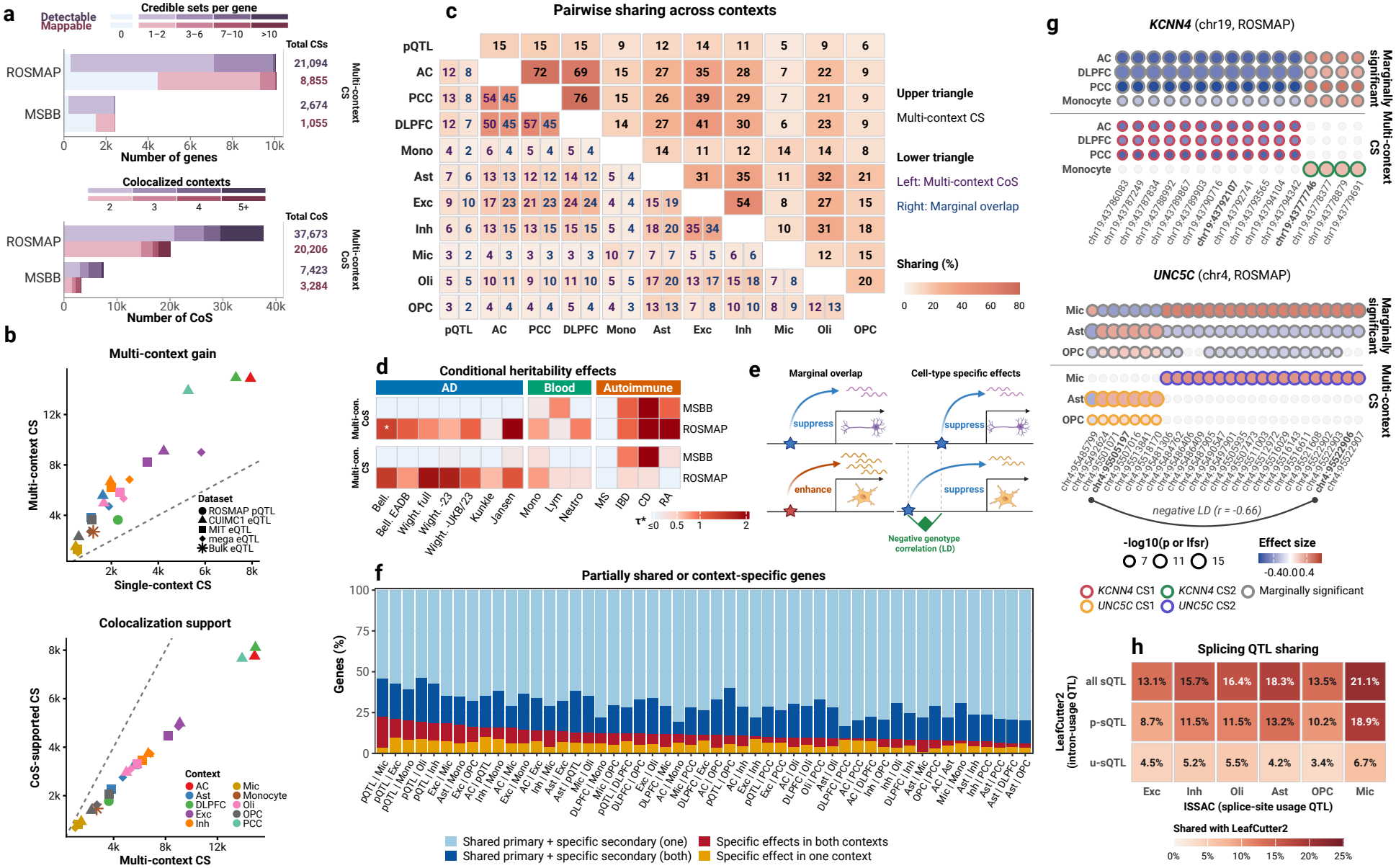
Multi-context inference increases regulatory discovery and separates shared regulation from LD-induced pleiotropy. **a**, Upper bars count genes and lower bars count CoS; numbers at right give set totals. Purple marks detectable QTL and red the mappable subset. Light blue marks cumulative PIP *≥* 0.95 without a CS in that category. **b,** In the lower plot, CoS support requires a shared variant between a CS and a CoS for the same gene. Color denotes context and shape denotes dataset and trait. Dashed diagonals mark equal counts. **c,** Pairwise sharing in ROSMAP. The upper triangle shows CS sharing; lower cells show CoS sharing (purple, left) and marginal overlap (blue, right). **d,** Standardized heritability coefficients (*τ^∗^*) for multi-context annotations, adjusted for matched single-context annotations and the 97-annotation model. Blue marks non-positive estimates and red positive estimates. Asterisk cutoffs follow Figure 2g**,h**. **e,** Distinct cell-type-specific effects at variants in LD can appear as a shared signal with opposite marginal directions. **f,** For each context pair, bars show the proportions of genes with at least one significant marginal variant–gene association in common and an active CS in at least one context, excluding genes for which all active CSs were shared. **g,** Marginal and multi-context effects at *KCNN4* and *UNC5C*. Fill shows effect size. Point size represents *−* log_10_(*P*) in marginal plots and *−* log_10_(lfsr) in multi-context plots (lfsr, local false sign rate). Gray outlines mark marginally significant variants; colored outlines distinguish CSs. See **Figure S4** for *NEO1*. **h,** Percentage of single-nucleus *ISSAC* CoS events per cell type sharing a variant with a bulk-brain *LeafCutter2* 95% CS. Rows distinguish all, productive and unproductive bulk splicing QTL.

In multi-trait fine-mapping, the fraction of localized effects shared across contexts was about 1.8 times the gene-level sharing fraction based on overlapping significant marginal associations, consistent with improved detection in contexts with weaker signals (**Figure 3c**). But associations can overlap even when different variants in LD affect different traits. Using multi-trait colocalization^20^ to distinguish shared from distinct effects across modalities and cohorts, we found support for sharing in 81.8% of multi-context credible set QTL at 9,099 genes with overlapping xQTL (**Methods**; **Figure 3b,c**). Among QTL without colocalization support, some showed context-specific effects at distinct variants in LD^10^, whereas for others the evidence was insufficient to determine whether the effects were shared (**Figure 3e,f**). At the immune-related AD gene *KCNN4*^5^, multi-context inference separated an effect shared across brain regions from a monocyte-specific effect. At *UNC5C*, an AD gene implicated in neuronal cell death^36^, opposite marginal directions across glial contexts reflected cell-type-specific effects at variants in negative LD (**Figure 3g**).

The fitted multi-context models could also be queried without refitting. Single-nucleus splice-site-usage CoS from *ISSAC*^15^ shared variants with bulk-brain intron-usage credible sets from *LeafCutter2*^37^, despite differences in data and event definitions (**Figure 3h**). Queries of splicing–expression sharing identified a median of 4.0 splicing events per gene colocalizing with an eQTL across bulk brain regions; 22.2% of these shared events were unproductive splicing events predicted to trigger nonsense-mediated decay. In cell-type-specific analyses, 38.4% of 2,953 sQTL colocalization events were shared across cell types, compared with 46.7% cross-cell-type sharing for eQTL. Of the sQTL colocalization events, 14.8% colocalized with eQTL. Finally, genome-wide fine-mapping of 656 brain metabolites yielded 3,283 metQTL, and querying the fitted models identified signals shared by gene expression and metabolites across the atlas (**Figure S3**).

### Robust GWAS fine-mapping and xQTL evidence expand AD locus discovery and prioritize variants

To localize AD GWAS signals for integration with xQTL, we developed *SuSiE-rRSS* to reduce false positives from LD reference mismatch and applied it to 12 AD GWAS datasets, identifying 17 regions with multiple credible sets in at least one dataset. To test whether weak marginal signals gained support after accounting for other signals in the same region, we fitted regional COJO models with one highest-PIP variant per credible set. All 11 representatives from sets in which no variant met the suggestive threshold (*P <* 10*^−^*^5^) in marginal tests reached that threshold jointly, and six reached genome-wide significance (*P <* 5 *×* 10*^−^*^8^)^19^. In this report, we used a subset of eight earlier AD GWAS datasets for locus discovery and reserved the larger 2026 EADB meta-analysis to test whether xQTL-prioritized loci with suggestive associations reached genome-wide significance. Across the eight discovery datasets, the highest-PIP variant had marginal associations meeting the suggestive threshold in 95.4% of study-specific GWAS credible sets and the genome-wide threshold in 77.6%.

We defined AD candidate loci from 95% GWAS credible sets or 95% CoS from multi-GWAS or AD-xQTL colocalization, using localized posterior support without requiring genome-wide marginal significance (**Methods**). Using GWAS data alone, fine-mapping individual datasets identified 90 loci, and multi-GWAS colocalization identified 86 by combining evidence for shared signals across datasets. The two analyses overlapped at 45 loci, giving 131 distinct AD loci (**Figure 4a**).

**Figure 4:**
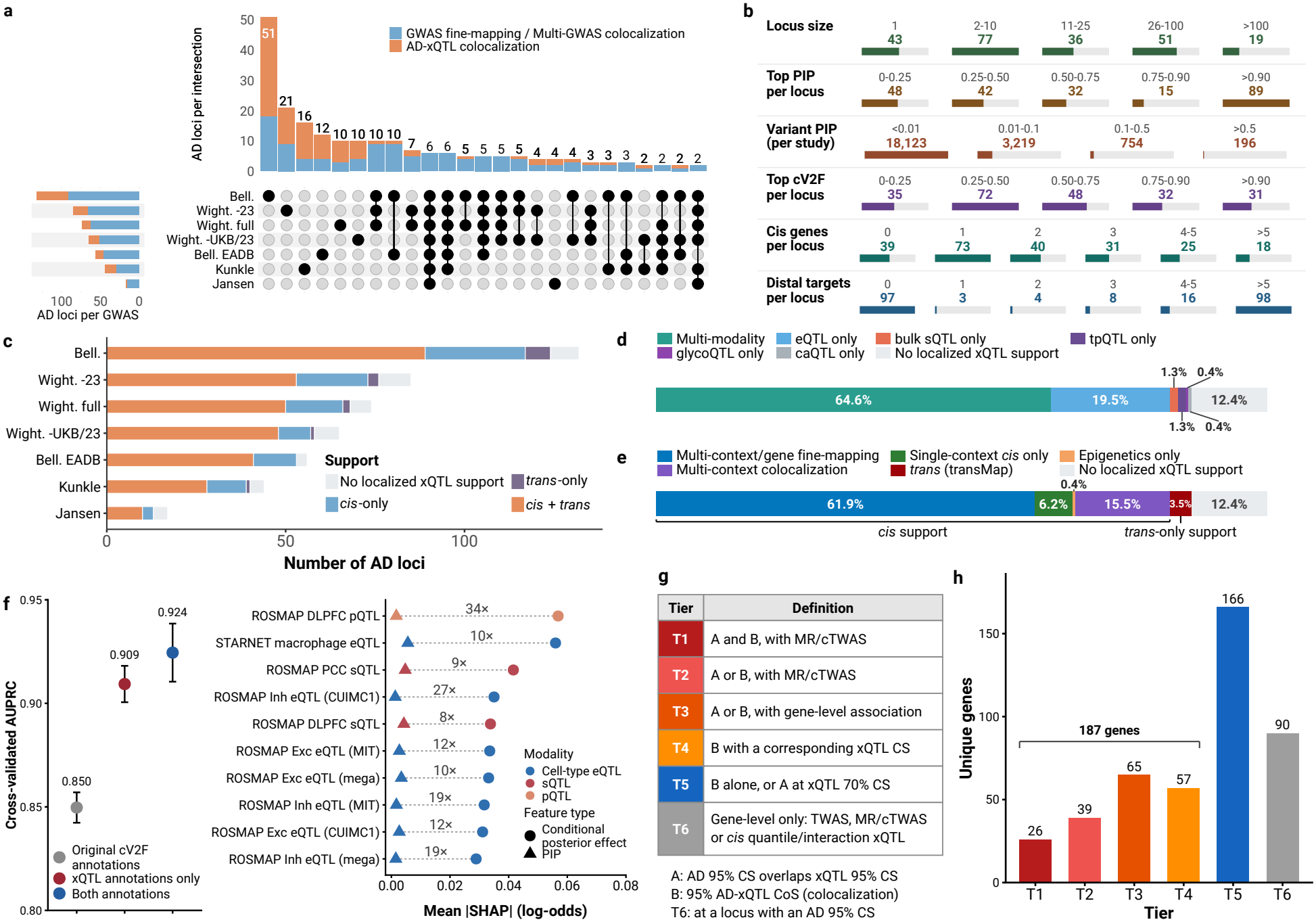
A molecularly annotated AD locus map enables variant and gene prioritization. **a**, The 25 largest GWAS intersections, covering 208 loci. Loci from individual-GWAS fine-mapping or multi-GWAS *ColocBoost* are distinguished from those added by AD-xQTL colocalization. **b,** Binned locus, variant and gene summaries. Bar lengths are scaled to the largest bin in each row. **c,** Locus coverage by dataset for *cis*-only, *trans*-only and combined support, based on overlapping 95% GWAS and xQTL credible sets or a 95% AD-xQTL CoS (**Methods**). **d,** AD loci supported by a single molecular modality or by multiple modalities. **e,** *Cis* support by method and *trans*-only support from *TransMap*. **f,** AD-trained *cV2F* with original annotations, FunGen-xQTL features or both. Points and error bars show mean area under the precision-recall curve (AUPRC) *±* s.d. across five cross-validation folds. Mean absolute Shapley additive explanation (SHAP) values rank xQTL-only features (**Methods**). Circles mark conditional posterior effect features and triangles PIP features; labels give the effect-to-PIP ratio of mean absolute SHAP values. **g,** Five tiers with localized *cis* support (T1–T5) and one with gene-level evidence alone (T6; **Methods**). **h,** Unique genes by support tier.

Adding AD GWAS data to the fitted xQTL models with *ColocBoost* identified shared signals at 176 loci, including 88 beyond the 131 localized from GWAS alone^16,20^. Colocalization of regional epigenomic QTL mapped with *fSuSiE* added seven further loci^17^, bringing the union to 226 (**Figure 4a**), with locus size and PIP distributions summarized in **Figure 4b**. Of the 226 loci, 198 (87.6%) carried localized molecular support across modalities and contexts (**Figure 4c–e**; **Table S5**; **Methods**). The *cis* evidence included transcriptomic pattern QTL (tpQTL) from *Torino*, which jointly modeled RNA-seq coverage within genes to define molecular traits^38^. LD between nearby loci was generally limited, with no cross-locus *r*^2^ above 0.25 detected in 154 of the 186 locus pairs within 1 Mb (82.8%).

Of 33 xQTL-prioritized loci with suggestive associations (5 *×* 10*^−^*^8^ *< P <* 10*^−^*^5^) in the AD GWAS by Bellenguez et al.^6^, 10 (30.3%) reached genome-wide significance in the larger EADB meta-analysis^25^. The corresponding weighted rate was 3.1% in controls with matching *P* values and MAF (9.9-fold enrichment; **Table S6**). Integrating genetic and molecular evidence therefore helped identify AD loci without increasing the original GWAS sample size.

To test whether posterior xQTL evidence improved variant prioritization at AD loci beyond existing functional annotations, we extended the consensus variant-to-function (*cV2F*) framework with cross-modality PIP, multi-trait colocalization VCP and conditional posterior effect estimates^39^ (**Methods**). Five-fold cross-validated AUPRC reached 0.850 with the full original annotation model, 0.909 with FunGen-xQTL features alone and 0.924 after combining both (**Figure 4f**; **Figure S5**). Because the original *cV2F* already includes curated regulatory assays, sequence-based predictions and existing fine-mapped eQTL resources, the xQTL-only improvement indicates that FunGen-xQTL captures AD-relevant variant-level information not captured by those functional and eQTL resources. By integrating xQTL evidence across molecular modalities with existing functional annotations, the combined *cV2F* model provided a single score for ranking variants within each AD locus, prioritizing 2,205 candidate variants in the FunGen-xQTL AD locus-to-gene table (**Methods**; **Table S7**; see **Data Availability**).

### Localized xQTL evidence prioritizes AD target genes

We used localized *cis*-xQTL to link AD signals to candidate genes and *trans*-xQTL to annotate distal molecular effects^16,17,20^. Of the loci with localized molecular support, 69 had only *cis* support, 8 had only *trans* support from *TransMap*, and 121 had both (**Figure 4c–e**).

We grouped gene assignments into six evidence tiers, with T1–T5 requiring localized *cis*-xQTL evidence linking the gene to an AD signal. T1 and T2 required gene-level statistical support from Mendelian randomization or causal TWAS, with both credible set overlap and AD-xQTL colocalization for T1 and either for T2. T3 paired either form of localization with a gene-level association^21^. For T4, AD–xQTL colocalization and a corresponding xQTL credible set were sufficient without a gene-level association. These four tiers comprised 187 candidate genes (**Figure 4g,h**; **Methods**). We report 166 additional candidates with localized support that did not meet the T1–T4 criteria (T5; **Table S8**) and 90 genes with other evidence, including distributional and interaction QTL evidence^40^, separately (T6; **Methods**).

Of the 112 AD loci with T1–T4 support, 37.5% implicated more than one gene in these tiers, most involving two or three genes, and 33.9% had support for multiple cell types. Including T5 evidence at these same loci increased these fractions to 59.8% and 49.1%, respectively. Myeloid-cell xQTLs from microglia, monocytes or macrophages provided T1–T4 support at 37.5% of these loci. Of the 187 prioritized genes, 14 were supported at more than one AD locus (**Table S7**). Our locus-to-gene assignments recovered established AD genes and nominated genes at loci below conventional GWAS significance (**Figure 5a,d**; **Supplementary Note 1**).

**Figure 5:**
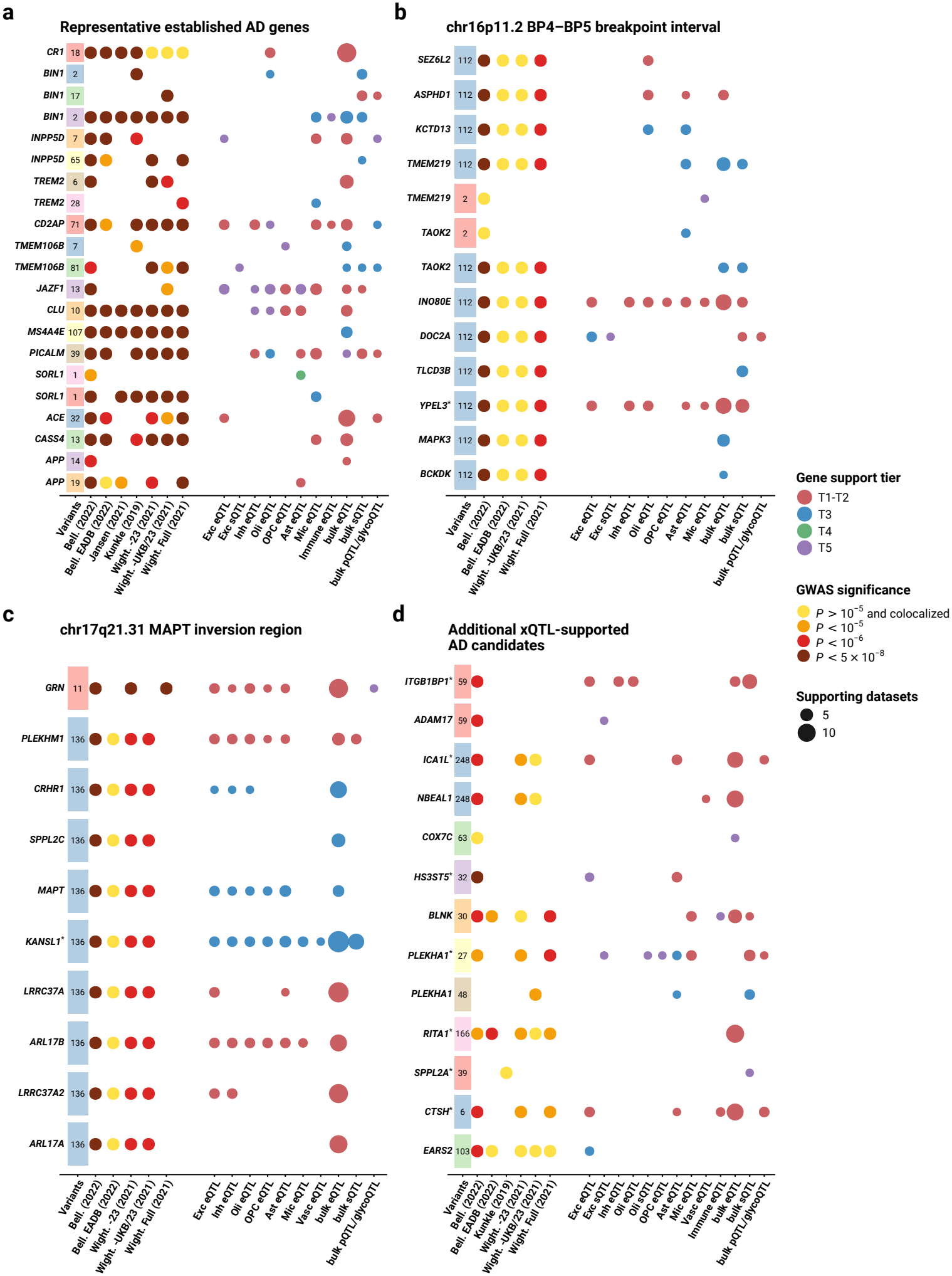
Selected panels from the unified AD locus-to-gene evidence table. **a–d**, Rows show locus-to-gene assignments. Numbers beside gene names count variants with an inclusion score above 0.005 at each locus. GWAS point color indicates significance; xQTL point color indicates support tier (T1 and T2 share a color), and size gives the number of supporting datasets. Asterisks mark the top-ranked gene per locus. See **Table S8** for gene tiers and **Table S7** for the full evidence. **a,** Representative established AD genes from T1–T4. **b,** Multiple gene assignments in the chr16p11.2 BP4–BP5 interval. **c,** Prioritized genes in the chr17q21.31 inversion region alongside genes implicated by the inversion haplotype, including *MAPT* and *KANSL1*. **d,** Additional xQTL-supported genes across GWAS significance levels, including subthreshold associations and lower-stringency loci. Cell-type abbreviations follow Figure 1b. Vasc, vascular cells; epiQTL, DNA methylation and histone acetylation QTL.

Although our analysis focused on resolving AD loci, the genes nominated from those loci captured a broad range of AD biology. We compared our AD gene nominations with those from two recent brain QTL atlases that analyzed larger single-nucleus RNA-seq datasets but relied on gene expression for molecular evidence (**Table S9**). One aggregated variant effects within each gene’s *cis* window into a gene-level test (TWAS)^9^; the other used pairwise colocalization between gene-level eQTLs and genome-wide significant AD loci, assuming at most one causal variant per trait, with Mendelian randomization support for a subset of genes^2^. Our two highest tiers were enriched in 31 of 35 selected AD-related biological processes, compared with 29 for genes prioritized by variant aggregation and eight for genes prioritized by colocalization (**Figure S6a**). STRING interaction counts for T1, T2 and T3 were 7.9, 6.9 and 2.5 times the respective means for degree-matched random gene sets from AD loci (**Figure S6e**; **Figure S7**; **Supplementary Methods**).

The ADSP Gene Verification Committee (GVC) catalog provides a third reference based on expert review of genetic evidence across studies^27^. Twenty of our 26 T1 genes were also in the GVC’s two highest tiers (**Figure S6d**). We linked 37 additional genes in T2 and T3 to specific AD signals. These genes, including *FCER1G*, *SIRPA* and *HTRA1*, were absent from the GVC catalog and from both AD gene lists we used for the other two atlases (**Figure S6c,f–h**; **Supplementary Note 2**).

Localized molecular evidence also helped prioritize candidate genes in regions where gene density or extended LD complicates GWAS interpretation. At the BP4–BP5 region of chr16p11.2, we prioritized *YPEL3*, *INO80E*, *DOC2A* and *MAPK3* among multiple neighboring genes (**Figure 5b**), with mediation analyses described in our *TransMap* companion study^16^. At the chr17q21.31 inversion region, *ARL17A* carried the strongest support tier among candidate genes implicated by the inversion haplotype, including *MAPT* and *KANSL1* (**Figure 5c**; **Supplementary Note 1**). For other genes discussed in the companion studies, see **Table S2**. Regional chromatin analyses at *APP* and *ZYX* are described in **Supplementary Note 3**. We next examined *TMEM106B* and *APOE* in depth to trace candidate molecular cascades at two established AD loci.

### *TMEM106B* protein abundance and gene programs in excitatory neurons

*TMEM106B* is an established AD and frontotemporal dementia risk locus^6,41,42^. Previous work identified *cis*-eQTLs, pQTLs and widespread *trans* associations at *TMEM106B*, including with lysosomal genes^1,43^. The rs1990621 variant was associated with a higher estimated neuronal proportion in cortex^44^, and CSF pQTL analyses implicated *TMEM106B* in AD^45^. Which molecular trait connects the AD signal to downstream gene expression remained unclear. Across modality–context pairs, 16 had xQTL that colocalized with AD and 25 had credible set xQTL that did not (**Figure 6a**; **Table S10**). Bulk eQTL in parietal cortex and posterior cingulate cortex colocalized with AD GWAS, whereas cell-type-specific eQTL in excitatory and inhibitory neurons did not. Neither expression nor splicing showed significant mediation of *TMEM106B* protein abundance in either bulk or single-nucleus analyses (**Figure 6b**; **Figure S10**).

**Figure 6:**
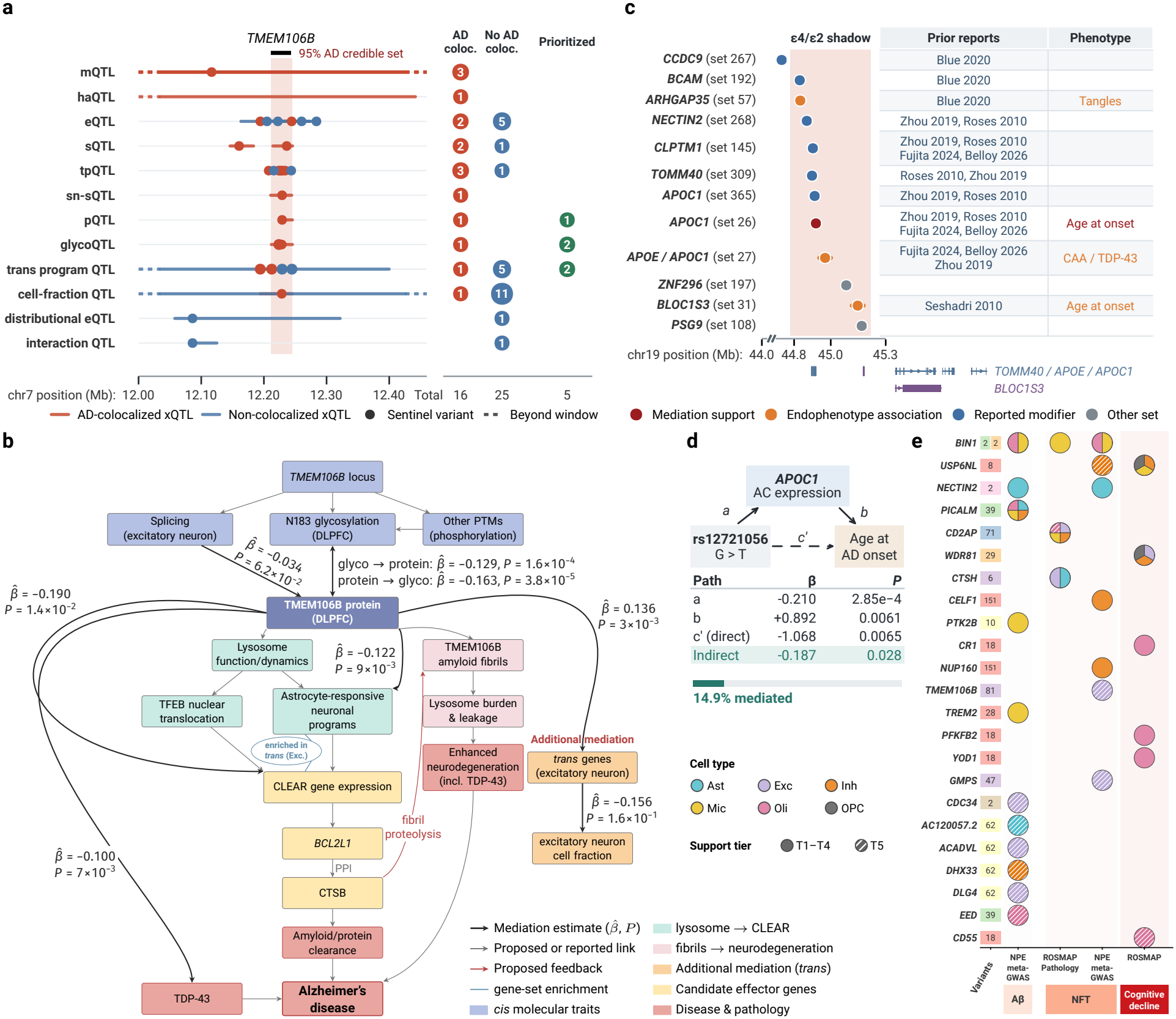
Molecular cascades at *TMEM106B* and *APOE* connect AD loci to genes and neuropathology. **a**, *TMEM106B* xQTL. Lines show 95% credible sets, dots mark sentinel variants and dashed ends mark intervals extending beyond the window. Numbered circles count modality–context pairs, including intervals outside the window, for xQTL with AD colocalization (red), without it (blue), or prioritized for follow-up (green). **b,** *TMEM106B* protein abundance, neuronal programs and TDP-43 pathology. Black arrows give mediation estimates and nominal *P* values (**Extended Data** Figure 3b and **Figure S10**); gray marks proposed or reported links, red proposed feedback and blue gene-set enrichment. PPI, protein-protein interaction. **c,** Variant sets prioritized by xQTL-constrained kriging within chr19:44.0–45.3 Mb (GRCh38); the seven outside the window are in **Table S14**. Shading marks the LD shadow of *ε*4 or *ε*2 (chr19:44.78–45.22 Mb)^76^. Ticks below the axis locate the enlarged RefSeq transcript models. **d,** Mediation of earlier AD onset at rs12721056 through anterior caudate (AC) *APOC1* expression. The table shows FIML estimates and nominal *P* values; the green bar gives the proportion mediated. **e,** Single-nucleus xQTL support for genes associated with neuropathology or cognitive decline. Columns show A*β* associations from the neuropathology endophenotype GWAS meta-analysis (NPE meta-GWAS), neurofibrillary tangle (NFT) associations from the NPE meta-GWAS and ROSMAP, and cognitive decline associations from ROSMAP. Pie sectors denote supporting cell types; solid sectors indicate T1–T4 support and hatched sectors T5. Numbers beside gene names count variants with an inclusion score above 0.005 at each locus. See **Figure S8** for all genes.

N183 glycopeptide abundance and protein abundance shared a signal that colocalized with AD. The lead colocalized variant was highly correlated with the protective coding variant rs3173615 (p.T185S; dosage *r* = 0.994), which changes the N183 glycosylation motif^14^. Our mediation analyses did not resolve the direction of the relationship between glycopeptide abundance and protein abundance (**Figure 6b**; **Figure S10**). In a separate analysis of TDP-43 pathology, protein abundance showed the strongest mediation evidence (**Extended Data Figure 3b**), consistent with recent haplotype associations^46^. Posterior cingulate expression showed a nominally significant indirect effect on TDP-43 pathology (*P* = 0.045), whereas none of the three tested glycopeptide phenotypes did (**Table S11**).

Using *TransMap*^16^, we found that the bulk DLPFC pQTL colocalized with excitatory neuron *trans*-eQTL for data-driven co-regulation programs containing 48 T1–T4 AD genes in total (**Figure 6b**; **Table S10**). For some programs, the indirect effect through *TMEM106B* protein abundance was nominally significant. Prior neuronal work showed that *TMEM106B* perturbation can alter nuclear translocation of *TFEB*, which regulates CLEAR lysosomal and autophagy genes^47–49^. We applied the same method to define a program activity phenotype in excitatory neurons from a published HEK293 TFEB/CLEAR gene set^50^ and found that the resulting *trans*-eQTL shared a 65-variant colocalization confidence set with the AD GWAS signal, the *TMEM106B* pQTL and the *CTSB trans*-eQTL (**Extended Data Figure 3a**). Indirect effects between protein abundance and CLEAR program activity were nominally significant in both model directions (**Extended Data Figure 3b**). To test whether the protein signal also extended to neuronal programs responsive to astrocytes, we used genes identified in human excitatory neurons co-cultured with mouse astrocytes^51^ and found that the resulting program *trans*-eQTL colocalized with the pQTL in ROSMAP excitatory neurons.

We nominated *CTSB* because it was part of the co-culture-derived programs and its own *trans*-eQTL in excitatory neurons colocalized with the AD GWAS signal and the *TMEM106B* pQTL (**Extended Data Figure 3a**). *CTSB* is a T2 AD gene encoding a lysosomal protease implicated in *TMEM106B* processing^52,53^ (**Tables S8, S12**). We hypothesize that changes in *TMEM106B* protein abundance alter *TFEB* nuclear translocation and thereby CLEAR gene expression in excitatory neurons. Functional studies in human neurons should test whether the CLEAR response depends on *TFEB*, whether astrocyte co-culture modifies it, and whether it contributes to lysosomal dysfunction or compensates for it (**Supplementary Note 4**).

### xQTL evidence assigns genes to *APOE*-region signals beyond *ε*4/*ε*2

At *APOE*, the strongest common genetic risk locus for AD, *ε*4 confers a large increase in risk, whereas *ε*2 has a separate, smaller protective effect in populations of European ancestry^54^. Using rs429358 C-allele dosage, we found nominal mediation evidence through microglial *APOE* expression for amyloid and tau pathology and cognitive decline, and through *APOE* protein abundance for neuritic plaque burden (**Figure S11**; **Table S13**).

AD GWAS meta-analyses usually provide only summary statistics, making fine-mapping in this region highly dependent on an external LD reference. Even small LD reference errors can produce spurious secondary signals near *ε*4^11^. In our companion study, *SuSiE-rRSS* recovered the *ε*4 signal alone or together with *ε*2 in nearly all AD GWAS, with no consistent evidence for additional signals^19^. We developed an xQTL-constrained kriging test to look for additional AD associations within xQTL-defined variant sets after accounting for surrounding genetic signals (**Methods**). The test prioritized 19 of 415 xQTL-derived variant sets (**Table S14**), with 12 within *±*300 kb of *APOE*; 10 overlapped previously reported *APOE* modifiers^8,55–59^, but prior work had linked only one of those 10 to both a target gene and a molecular context^8,59^.

Of the 19 prioritized sets, three were associated with AD endophenotypes after adjustment for both *ε*4 and *ε*2, and a fourth after adjustment for *ε*4 alone (**Figure 6c**; **Table S13**). The multi-gene microglial *APOE*/*APOC1* eQTL set recovered the previously reported association of microglial *APOE* with cerebral amyloid angiopathy^8^ and was associated with TDP-43 pathology. The astrocyte *ARHGAP35* eQTL set was associated with tangles without mediation support. The third set, at the *EXOC3L2*/*BLOC1S3*/*MARK4* interval, was associated with age at AD onset and implicated posterior cingulate cortex *BLOC1S3* expression, but the indirect effect did not reach nominal significance (*P* = 0.085). The regional association at rs597668 had been reported in European GWAS, but was only suggestive after *ε*4 adjustment and was not reproduced in a Northern Han Chinese cohort^55,60,61^. *BLOC1S3* encodes the BLOS3 subunit of BLOC-1, a complex required for specialized endosomal-lysosomal organelle biogenesis^62,63^. In the only set with nominal mediation support, the rs12721056 T allele was associated with earlier AD onset after adjustment for *ε*4, with an indirect effect through anterior caudate *APOC1* expression (*P* = 0.028; **Figure 6d**).

### An AD locus-to-gene map connects susceptibility to neuropathology

To connect our gene and cell-type assignments at AD loci to specific features of the disease, we tested variants linked to T1–T5 genes for associations with amyloid plaques, neurofibrillary tangles (NFT) and the rate of cognitive decline in ROSMAP (**Methods**; **Table S15**). We also examined plaque and tangle associations in the neuropathology endophenotype GWAS meta-analysis^64^. Variants linked to 41 T1–T5 genes were associated with at least one of these outcomes, and 23 of the genes had single-nucleus xQTL evidence (**Figure 6e**; **Figure S8**). At *BIN1*, two variants associated with both amyloid and NFT fell within one expression QTL credible set in microglia and one in macrophages. Of the 33 genes linked to amyloid or NFT, 30 had detectable associations with only one of the two. In ROSMAP, we found nominal evidence of indirect genetic effects on tau pathology through microglial *BIN1* and neuronal *CD2AP* expression (**Figure S8b,c**). Variants linked to *USP6NL* were associated with both tau pathology and cognitive decline. Associations with cognitive decline but not with amyloid or tau nominated eight genes, including *WDR81*, *CR1* and *PFKFB2*, for studies of cognitive resilience that account for pathology.

## Discussion

FunGen-xQTL treats naturally occurring human genetic variation as a statistical perturbation system. By developing and applying statistical models that account for molecular heterogeneity and uncertainty about the underlying variants, we localized genetic effects and used the resulting posterior evidence to link AD signals to molecular traits, cell types and candidate genes. Joint inference quantified cross-context sharing and showed how distinct LD-correlated variants can produce apparent sharing and opposite marginal effect directions (**Figure 3f,g**). We define *statistical functional genomics* (StatFunGen) as the study of how naturally occurring genetic perturbations act through molecular processes to shape cellular function and complex traits, using population-scale genetic and molecular data. The resource (see **Data Availability**) may inform studies beyond AD, and the same approach can be applied to molecular and disease traits outside the central nervous system.

Molecular QTL studies should report posterior probabilities and conditional posterior effect estimates as their primary outputs for downstream analyses. These quantities help assess whether a variant affects a molecular trait and, if so, in which direction and by how much. LD-adjusted effect sizes help prioritize molecular traits and cellular contexts when several signals colocalize at a disease locus. In our machine-learning model *cV2F*, conditional posterior effect estimates were the strongest predictors of AD risk variants, adding information beyond PIP and colocalization probability (**Figure 4f**). Companion analyses found *mvSuSiE* to be the best-performing TWAS weight model and showed how effect size heterogeneity can help interpret candidate regulatory cascades^21,40^. Marginal associations remain useful for quality control, study comparison and summary statistics re-analysis when individual-level molecular data are not available.

We found xQTL support at many AD GWAS loci, likely reflecting the concentration of AD heritability in the brain contexts we profiled. Partitioned-heritability analyses attributed 87.1% of AD SNP heritability to brain enhancer/promoter annotations and 74.5% to microglial annotations alone. For lipid traits, the corresponding SNP heritability fractions were 14.8–20.6% for matched adipocyte annotations and 36–46% for combined adipocyte and liver annotations (**Figure S13**). Comparable coverage in other diseases will depend on how well the xQTL data represent the relevant tissues and cell types. Clinical AD GWAS do not distinguish among the pathologies that contribute to cognitive impairment, so we examined amyloid, tau and cognitive decline separately to link our gene and cell-type assignments to specific disease features. For most genes linked to amyloid or tau, we detected an association with only one of the two pathologies (**Figure 6e**; **Figure S8**). These associations suggest which pathology to measure when testing a candidate gene. In a companion study, we used xQTL evidence to link AD- and aging-related brain structural patterns to candidate genes and cell types^65^.

The AD locus table narrows experimental follow-up to 2,205 candidate variants and records localized *cis* support, cellular contexts and effect directions. These assignments guide which variants or genes to perturb, which molecular phenotypes to measure and which cell types to study, although the cell type in which a proximal *cis* effect is detected need not be the one in which an associated distal *trans* effect is observed, as shown in our companion study^16^. High-throughput reporter and nascent transcription assays can test candidate variants^66–68^. Studies of naturally occurring alleles estimate genetic effects on native haplotypes and in human tissues shaped by aging, disease and environmental exposures, conditions that are difficult to reproduce together in an experimental model. These human genetic analyses complement experimental perturbations such as Perturb-seq^69^, which can test candidate mechanisms directly, although the relevance of the results to human disease depends in part on how well the model represents the implicated cell states and tissue environment^70^.

Our study focused on localizing genetic effects and examined mediation at selected loci, but establishing causal pathways from variants to disease will require new methods for causal inference across molecular modalities. Molecular interpretation of a disease locus also depends on whether we sample the relevant tissues and cell types and how precisely we can localize both GWAS and xQTL signals. Our analyses relied mainly on data from participants of European ancestry. Integrating ancestry-diverse GWAS and brain xQTL data will refine variant localization through differences in LD and extend molecular coverage to variants that are rare or absent in European cohorts^71^. Companion studies began to explore these questions by assessing replication of cell-type-specific AD gene associations in non-European GWAS with *scEEMS*^35^ and developing methods to address cross-population LD reference mismatch^19^. The next consortium phase will extend brain and AD xQTL studies to additional and admixed populations, including the Brazilian PARDoS clinical-pathologic cohort^72^. Larger cohorts with matched whole-genome sequencing and molecular data will be needed to study rare coding and regulatory variants as natural perturbations^73,74^. Our exploratory *Watershed* analysis^75^ prioritized rare variants linked to molecular outliers in 793 ROSMAP donors, providing candidates for follow-up (**Supplementary Note 5**; **Figure S12**; **Table S16**). Overall, this report and its companion studies illustrate how statistical functional genomics can bring together molecular and genetic data collected for different purposes to generate testable hypotheses about how human genetic variation contributes to disease. Testing these hypotheses in the implicated cell types could help establish whether distinct risk variants act through the same regulatory mechanisms across diseases.

## Methods

### Cohorts and molecular phenotypes

The molecular resource comprised 77 datasets across eight modalities from 2,328 participants in ROSMAP, MSBB, Knight-ADRC^77^, STARNET and MiGA, including 1,769 participants with multiomics measurements. MetaBrain bulk eQTL summary statistics provided additional evidence for target-gene assignments at AD loci^1^. Analysis-ready sample counts by cohort, tissue and cell type are summarized in **Table S17**.

Expression phenotypes comprised bulk-tissue and cell-type-specific profiles. Bulk splicing traits were intron excision ratios within junction clusters, quantified with *LeafCutter2*. Junction annotations distinguished productive splicing from unproductive splicing that introduces premature termination codons and can trigger nonsense-mediated decay (NMD)^37^. Single-nucleus splice-site usages were estimated with *ISSAC* in metacells, groups of nuclei from the same donor, after collapsing reads by cell barcode and unique molecular identifier^15^. Epigenomic QTL for CpG methylation, histone H3 lysine 9 acetylation (H3K9ac) and chromatin accessibility were fine-mapped with *fSuSiE*^17^. We mapped protein and glycosylation QTL using protein abundance and site-specific glycopeptide abundance, respectively^14^; metabolite traits measured brain metabolite abundance. *Torino* estimated transcriptomic pattern usages from gene-body RNA-seq coverage, and *TransMap* quantified co-regulatory activity across genes for *trans*-eQTL mapping^16,38^.

We harmonized datasets to GRCh38 using a single *conda* environment distributed across the consortium. Preprocessing and covariate adjustment followed the Data Resource companion study and analytical protocol^13,22^, with assay-specific quality control, normalization and missing-data treatment. Common atlas gene annotations used Ensembl v103. Sample identifiers linked molecular measurements, genotypes and covariates for individual-level analyses. Dataset-specific covariates included age, sex, postmortem and technical covariates, genetic principal components and inferred molecular phenotype factors, as available.

Genotypes were obtained from whole-genome sequencing or imputed array data. Sequencing-derived multiallelic sites were split into biallelic records, with variant and sample missingness limited to 10%. Genetic principal components were estimated in an unrelated subset and projected to the remaining participants^13^. Unless otherwise specified, analyzed variants required minor allele frequency *≥* 0.025 and minor allele count *≥* 5. MetaBrain and European AD GWAS summary-statistic fine-mapping used a stochastic LD sketch constructed from ADSP Release 4 whole-genome sequencing data from 16,571 participants of European ancestry^19^.

The ROS and MAP studies were approved by an Institutional Review Board of Rush University Medical Center. Participants provided written informed consent for clinical evaluation, signed an Anatomical Gift Act for postmortem brain donation and provided repository consent for data sharing^8^. Data from MSBB, Knight-ADRC, STARNET and MiGA were used under the ethics approvals and consent provisions of the originating studies and the applicable data use agreements.

### Single-trait xQTL fine-mapping

For covariate-adjusted molecular measurements *y* and genotypes *X*, *SuSiE* fitted *y* = *Xβ* +*ɛ*, with *β = ∑^L^_ℓ=1_b_ℓ_* and *ɛ ∼ N* (0*, σ*^2^*I*)^28,78^. Each of the *L* single-effect vectors *b_ℓ_* had at most one nonzero entry, allowing multiple regulatory effects within a region. We initialized fits with five components and increased the count in steps of five while all fitted components showed association evidence, up to a maximum of 20 (L_greedy=5, L=20). MetaBrain bulk eQTL analyses used summary statistics and the ADSP-derived LD reference with *SuSiE-rRSS*, which accounts for LD mismatch^19^. In small-sample contexts, including MiGA microglia, the single-effect regression integrated residual-variance uncertainty under an inverse-gamma prior^18^.

Gene-level *cis* search regions combined the conventional window extending 1 Mb upstream of the gene start and downstream of the gene end with the TAD and boundary regions occupied by that gene, using the outermost boundaries^13^. TAD definitions were informed by DLPFC and hippocampus^30^. Each eligible molecular trait was fitted over its complete search region.

For variant *j*, posterior inclusion probability (PIP) was *PIP_j_ = 1 − ∏^L^_ℓ=1_(1 − α_ℓj_)* under the fitted component-factorized posterior, where *α_ℓj_* is the probability that component *ℓ* selects variant *j*. For each component, a 95% credible set (CS) comprised variants in descending posterior weight until cumulative weight reached 0.95. CS purity was the minimum absolute Pearson correlation *|r|* between genotype dosages across all variant pairs in the set (purity 1 for singleton sets). Sets with purity *>* 0.8 were *detectable* QTL; detectable sets with at most three variants were *mappable*. Gene discovery in the marginal QTL comparisons required a same-gene, same-context PIP sum of at least 0.95. This sum approximates the posterior expected number of QTL, whereas CS coverage describes localization of one component. We reported posterior effect estimates and defined MaxPIP*_j_* = max*_t_* PIP*_jt_* over eligible traits *t* across genes, contexts and modalities, including fits without a detectable CS.

For DNA methylation, histone acetylation and chromatin accessibility, *fSuSiE* modeled genetic effects across the spatially ordered molecular features within each TAD or boundary region^17^. Wavelet-transformed effects were estimated with shrinkage priors, returning variant PIPs, 95% CSs and effect profiles across molecular locations. Regional chromatin accessibility analyses used binned snATAC-seq coverage from six DLPFC cell types in the CUIMC2 multiome dataset, which jointly profiled RNA and chromatin accessibility in 240 ROSMAP participants^79^. In low-power expression contexts, *scEEMS* supplied annotation-informed variant priors for *SuSiE*, as described in the companion study^35^.

We compared fine-mapping with two marginal discovery procedures from the atlas^13,80^. The permutation procedure compared each molecular event’s minimum *cis*-association *P* value with a beta-approximated null distribution obtained by permuting phenotype values across individuals^81^. The two-stage Bonferroni-FDR procedure adjusted the minimum nominal association *P* value for the number of variants tested per molecular event, followed by Benjamini–Hochberg correction across molecular events at FDR *<* 0.05. We reported variant–molecular event associations passing the corresponding Bonferroni-adjusted threshold. Fine-mapping calibration was assessed by phenotype permutation (**Supplementary Methods**).

### Genome-wide *trans*-xQTL and metabolite QTL analyses

We used *TransMap* colocalization results for *trans*-xQTL discovery^16^. For the atlas metabolite analysis, we fitted individual-level *SuSiE* in 1,361 approximately independent autosomal LD blocks from the deCODE European map in GRCh38^82^, fitting every eligible block for each of 656 metabolites measured in 401 ROSMAP DLPFC samples. We reported PIPs, posterior effects and detectable 95% CSs under the criteria above.

### Multi-trait xQTL fine-mapping and colocalization

Multi-trait fine-mapping localized single effects and estimated their effect patterns across traits^29^. For each single effect, we assessed global evidence for association in at least one trait, then estimated trait-specific activity conditional on that effect. A trait was active when its single-effect local false sign rate was below 0.01; this activity configuration was assigned to the effect’s CS. Colocalization assessed whether traits shared a causal variant or had distinct causal variants correlated through LD. For two traits, this is the *H4*-versus-*H3* comparison in *COLOC*^83^.

For gene-level expression and protein abundance traits, we constructed a *MASH* mixture prior combining canonical covariance patterns with empirical patterns learned from single-trait fine-mapping^29,84^. Prior training used marginal effect estimates and standard errors across contexts for the highest-PIP variants in context-specific single-trait CSs. We then fitted *mvSuSiE* with this prior over all eligible regional variants. Individual-level analyses included ROSMAP single-nucleus expression, bulk expression and protein abundance, using a common genotype matrix for the matched participants in each fit. We compared single-context *SuSiE* and multi-context *mvSuSiE* in matched ROSMAP expression contexts, counting detectable 95% CSs and mappable CSs per context (**Figure 3b**). Single effects active in several contexts contributed to each context count. Alongside PIPs and CSs, we reported posterior effect estimates from *mvSuSiE* for constructing prediction weights, as described in the *TWAS* companion study^21^.

For multi-gene fine-mapping, nearby genes within a TAD-informed region were multiple responses in *mvSuSiE*^29^. The prior combined canonical covariance patterns with patterns informed by pairwise overlap of 50% single-trait CSs; reported localization used 95% CSs. Prior mixture weights were estimated by convex optimization with *mixsqp*^85^. In regions containing many genes, initialization used genes with a 50% single-trait CS.

We used *ColocBoost* to integrate molecular traits across modalities and cohorts, including traits measured in the same or different participants^20^. Inputs were primarily individual-level data, supplemented by summary statistics analyzed with the ADSP-derived LD reference. Its gradient-boosting updates compared shared and trait-specific effects through profile likelihoods. A colocalization event comprised a genomic region, a subset of traits sharing a putative causal variant and an event-specific variant colocalization probability (VCP) vector *ξ_js_*. For event *s*, its 95% CoS comprised variants in descending probability order until ∑*_j∈_*_CoS_*_s_ ξ_js_ ≥* 0.95, including all variants tied at the cutoff. We applied the same LD-purity criterion defined above for detectable QTL. For variant *j*, we defined MaxVCP*_j_* = max*_f,s_ ξ_jsf_* across colocalization events *s* in eligible fitted analyses *f* spanning genes, contexts and modalities. CoS coverage described variant uncertainty for a particular trait configuration, whereas VCP and MaxVCP supplied continuous variant annotations.

### Assessment of co-regulation and LD-induced pleiotropy

For each ROSMAP context pair, marginal sharing was the fraction of genes with a significant variant in either context that shared an identical significant variant in both, using permutation-calibrated marginal associations. For multi-context fine-mapping, we counted each gene–CS pair once and used its reported context assignments to calculate the fraction of 95% CSs active in both contexts among those active in either, pooling counts across genes. Colocalized sharing was the fraction of confident 95% CoS events involving either context that involved both, excluding uncertain events (**Figure 3c**).

We assessed colocalization support for 95% multi-context CSs in ROSMAP and MSBB by overlap with a confident CoS for the same gene involving at least two molecular traits (**Figure 3b**). Gene-level sharing categories distinguished shared and context-specific single effects among marginally shared genes (**Figure 3f**). Variant matching, context attribution and counting rules are given in **Supplementary Methods**.

LD-induced pleiotropy occurs when distinct variants with context-specific effects are correlated through LD, producing apparent sharing across contexts in marginal analyses^10^. We compared single-effect posterior variant probabilities and conditional posterior effect estimates across contexts with marginal associations and signed LD after effect-allele alignment, as illustrated in **Figure 3e,g**.

We matched variants in single-nucleus *ISSAC* splice-site-usage CoS to variants in bulk-brain *LeafCutter2* 95% intron-usage credible sets by variant identifier (**Figure 3h**). For splicing, productive and unproductive bulk intron-usage traits followed *LeafCutter2* junction annotations^37^; the all-sQTL group included all junction classes. Each ISSAC CoS event was counted once per cell type.

We selected fitted colocalization events by trait configuration to identify signals shared by gene expression and metabolites (**Figure S3**). Gene–metabolite pairs were deduplicated by metabolite and Ensembl gene identifier across loci and contexts. Heatmap entries counted unique genes per metabolite–context pair.

### AD GWAS fine-mapping and multi-GWAS colocalization

We fine-mapped eight European-ancestry AD GWAS datasets spanning clinically confirmed late-onset AD, proxy-based cases and other dementia phenotypes^6,7,23,24^. Summary statistics were harmonized to GRCh38 and matched to the ADSP LD sketch reference by genomic position and alleles. Effect-allele swaps were accompanied by sign changes to association statistics, and unresolved variants were excluded. Each study was analyzed separately within the 1,361 deCODE European LD blocks distributed in GRCh38^82^.

We fitted *SuSiE-rRSS*, a fine-mapping model based on robust regression with summary statistics, which extends the *SuSiE-RSS* summary-statistic model by inflating single-effect likelihood variance to account for finite LD-reference uncertainty and regional LD mismatch^19,78^. Regional LD was estimated from the ADSP genotype sketch. We set *L* = 10, allowing at most ten single effects per region. The analysis reported standard *SuSiE* outputs and used the software’s automatic LD-mismatch diagnostics to determine when to fall back to single-effect regression (SER)^19^. We applied the same LD-purity criterion defined above for detectable QTL.

Multi-GWAS colocalization jointly analyzed these GWAS summary statistics within the same LD blocks using *ColocBoost* in LD-free mode with *M* = 1, allowing at most one colocalization event per region. Signal estimation therefore did not depend on the LD reference, avoiding LD mismatch in this step. CoS purity was assessed using the same ADSP LD reference as fine-mapping. Other inference and event-reporting settings used the defaults, without additional study-specific filters. We did not model residual correlations, following the companion study’s simulations showing robustness to sample overlap under the evaluated correlation structures^20^. For each event, we reported its GWAS configuration and 95% CoS, constructed as described above.

### AD-xQTL locus identification and variant prioritization

We used *ColocBoost* to add AD GWAS summary statistics to fitted xQTL colocalization models spanning eQTL, sQTL, pQTL, glycoQTL, tpQTL and *trans*-QTL^20^. The fitted xQTL models supplied warm starts, and the GWAS addition used the LD-free setting with *M* = 1 described above. We reported 95% CoSs for events whose trait configurations included at least one AD GWAS and at least one xQTL. Regional epigenomic QTL from *fSuSiE* were compared with AD GWAS fine-mapping evidence using pairwise *SuSiE-coloc*^17,83^.

AD candidate loci combined 95% CSs from per-GWAS fine-mapping and 95% CoS from multi-GWAS or AD-xQTL colocalization. Each contributing set required purity *>* 0.8. Within each LD block, we extended a set with variants from another set if at least one cross-set variant pair had *|r| >* 0.8 and all cross-set pairs had *|r| >* 0.5. Sets sharing a variant after extension were counted as one locus. Localized molecular support required overlap of a locus-defining GWAS CS or multi-GWAS CoS with a 95% xQTL CS, or AD-xQTL colocalization within a 95% CoS. Support was recorded by modality, molecular event and context, with each locus counted once across these sources.

We compared subsequent genome-wide significance at xQTL-prioritized and control loci with suggestive AD associations, weighting controls by original GWAS *P*-value and MAF bins (**Supplementary Methods**).

We adapted the training and scoring procedure for *cV2F*, a consensus variant-to-function classifier using gradient-boosted decision trees^39^. Training labels used AD GWAS fine-mapping PIPs and GWAS-only colocalization evidence in place of the original UK Biobank fine-mapping evidence. We compared the original 339 functional annotations, FunGen-xQTL features and their combination. FunGen-xQTL features comprised PIP/VCP summaries and conditional posterior effects from xQTL-only models across traits and contexts. The conditional posterior effect was CE*_jt_* = *E_q_*(*β_jt_ | γ_j_* = 1*, D*), where *q* is the fitted variational posterior given molecular data *D*, *γ_j_* denotes variant inclusion and *β_jt_* is the effect of variant *j* on trait *t*. In multi-trait fits, inclusion meant an effect in at least one trait. Conditional effects and inclusion probabilities were supplied as separate features.

Negative candidates excluded variants with qualifying GWAS evidence and were matched to positives by minor allele frequency within LD blocks. Five-fold cross-validation evaluated performance by area under the precision-recall and receiver operating characteristic curves. Mean absolute Shapley additive explanation (SHAP) values ranked feature contributions^86^. For the locus summaries in **Figure 4b**, we used the maximum available variant cV2F score and minimum variant MAF within each locus.

For the locus-to-gene table, we selected variants with a maximum AD fine-mapping or colocalization probability *≥* 0.1 or a *cV2F* rank *≤* 5 within a locus. The table also included lead variants by AD or gene-specific xQTL posterior probability, variants with the smallest available association *P* value per locus and a representative variant for tier-assigned genes otherwise absent from the table. Each candidate variant was counted once across genes, contexts and studies.

### Probabilistic locus-to-gene evidence tiers

Gene assignments in tiers T1–T5 relied on localized *cis*-xQTL support. Genes implicated by *trans*-xQTL were reported only for reference because pleiotropic distal effects can make locus-to-gene assignment ambiguous.

AD GWAS CSs came from *SuSiE-rRSS* fits to summary statistics. xQTL CSs came from individual-level single-context *SuSiE*, regional *fSuSiE*, and multi-context or multi-gene *mvSuSiE* fits, with evidence assigned to the corresponding gene. We defined 95% CS overlap as at least one shared variant between an AD GWAS 95% CS and an xQTL 95% CS. CoS support required an AD GWAS and a *cis* molecular trait of the gene in the same *ColocBoost* event with a 95% CoS. Evidence was matched to the same gene and genetic signal.

The regulome-wide association companion study supplied gene-level evidence from *TWAS*, *Mendelian randomization* (MR) and *causal TWAS* (cTWAS), including *multigroup causal TWAS* (M-cTWAS)^21^. For credible set overlap, gene-level support had to come from the same context; for colocalization, it could come from any context linked by the same AD–xQTL CoS for that gene.

- **T1** 95% CS overlap *and* CoS support, accompanied by MR or cTWAS evidence.
- **T2** 95% CS overlap *or* CoS support, accompanied by MR or cTWAS evidence.
- **T3** 95% CS overlap *or* CoS support, accompanied by TWAS evidence.
- **T4** AD-xQTL 95% CoS support *and* a corresponding xQTL CS.
- **T5** Localized evidence not meeting T1–T4 criteria, including stand-alone AD-xQTL 95% CoS support or overlap between an AD GWAS 95% CS and an xQTL CS at 95% or 70% coverage.
- **T6** Other gene-level evidence or *cis* support from quantile or interaction xQTL, reported separately for gene assignments not meeting T1–T5 criteria. Gene-level evidence included TWAS or MR associations^87^ and quantile TWAS (qTWAS) associations with AD^40^. Quantile QTL (qQTL) and interaction QTL (iQTL) support required a variant within an AD GWAS 95% CS.

### Functional overlap enrichment

We assessed functional specificity with excess-of-overlap (EOO) analysis across 1,150 brain, neural, CNS and immune annotation tracks selected from FILER^31^ (**Table S18**). Fine-mapping inputs included all variants in 95% single-trait CSs, and marginal inputs included all variants passing the two-stage Bonferroni-FDR procedure. For an annotation variant set *A*, an xQTL variant set *S* and background universe *U* comprising variants represented in the annotation matrix, EOO was the ratio of the annotated fraction of *S* to the annotated fraction of *U*, EOO = (*|A∩S|*/*|S|*) / (*|A|*/*|U|*), with both sets restricted to *U*. Values above one indicated more overlap than expected from background annotation frequency. Uncertainty was estimated by leave-one-chromosome-out jackknife^22^.

### Stratified LD score regression

Stratified LD score regression modeled per-SNP heritability as a linear combination of annotation values, with LD scores accounting for correlated genotypes^32,34,88^. Posterior annotations weighted variants in a 95% CS or CoS, or with PIP or VCP *>* 0.1 outside these sets, by their PIP or VCP; other variants received zero. Within each annotation, we used the maximum PIP across contributing molecular traits or the maximum VCP across colocalization events. Matched marginal annotations recorded binary membership among variants passing the two-stage Bonferroni-FDR procedure defined above. Annotation values were matched to GRCh38 reference SNPs by chromosome and position. Reference SNPs absent from an annotation received zero, and variants outside the reference panel were excluded.

We fitted regressions using the LDSC implementation distributed with *PolyFun*^89^ and standardized coefficients with *pecotmr* ^90^. The 97-annotation analyses used LD scores and regression weights computed from the European-ancestry ADSP reference panel, with a 1 Mb LD window. Regression used SNPs shared by the GWAS summary statistics, annotation LD scores and regression weights, excluding missing records. Reference-SNP counts and annotation standard deviations for normalization used SNPs with MAF *>* 0.05. The intercept was estimated freely, and standard errors used a genomic block jackknife with 200 blocks.

For an annotation *C*, the standardized coefficient was *τ^*^_C_ = τ_C_sd(a_C_)M/h^2^_g_*, where *τ_C_* was its regression coefficient conditional on the other modeled annotations, *a_C_* its SNP annotation values, *M* the reference SNP count and *h*^2^_*g*_ total SNP heritability under the fitted model. This measured the change in per-SNP heritability for a one-standard-deviation increase in the annotation, relative to average per-SNP heritability. Each single-context posterior annotation was fitted with the 53-annotation baseline model (v1.2) for **Figure 2e**. Posterior and matched marginal annotations were fitted separately with a 97-annotation conditioning model incorporating baseline-LD annotations (v2.2) and previous fine-mapped eQTL annotations, principally from GTEx^3^, for **Figure 2g,h**. Multi-context annotations were additionally conditioned on matched single-context posterior annotations (**Figure 3d**). Annotation definitions, source releases and joint-model inputs are listed in **Table S19**. We summarized posterior-to-marginal *τ^∗^* ratios by their median across matched annotation–trait pairs with finite positive estimates for both annotations (**Figure 2f**).

The multi-context fine-mapping annotations in **Figure 3d** used expression and protein abundance. The *ColocBoost* annotations also included ROSMAP splicing and glycoprotein QTL.

We also partitioned SNP heritability using summary statistics from the 2022 GWAS meta-analysis of AD and related dementias^6^ and UK Biobank HDL, LDL and triglyceride GWAS (**Figure S13**). AD analyses used astrocyte, microglial, neuronal, oligodendrocyte and brain-union enhancer/promoter annotations incorporating ATAC intervals. Lipid analyses used adipocyte, liver and adipocyte–liver union annotations. For each of the 14 annotation–GWAS pairs, we reported the fraction of reference SNPs in the annotation and the fraction of SNP heritability attributable to those SNPs. Enrichment was the heritability fraction divided by the SNP fraction. Normal-approximation 95% confidence intervals were the estimate *±*1.96 times its standard error. Full estimates, standard errors, enrichment and regression coefficients are provided in **Table S20**. Annotations could overlap, so their heritability fractions were not additive.

### Functional evaluation of prioritized genes

We annotated prioritized genes with Gene Ontology Biological Process and KEGG overrepresentation tests using *clusterProfiler* ^91^. Benjamini–Hochberg correction was applied within each gene set and annotation collection. STRING associations among mapped genes were used to examine network connections^92^. For *TMEM106B*, we compared T1–T5 genes with CLEAR genes through membership in published protein interaction clusters^50,93^.

### *TMEM106B* mediation and neuronal program analysis

We selected variants and molecular phenotypes at the *TMEM106B* locus using localized xQTL evidence (**Table S10**). Pairwise mediation tested relationships among RNA traits, N183 glycopeptide abundance, protein abundance, TDP-43 pathology, neuronal program activity and excitatory-neuron fraction. Structural equation models (SEM) were fitted with *lavaan*^94^. For allele dosage *X*, mediator *M* and outcome *Y*, models fitted *M = α_M_ + aX + c^T^_M_W_M_ + ∊_M_ and Y = α_Y_ + bM + c^′^X + c^T^_Y_W_Y_ + ∊_Y_*, with equation-specific covariates ***W****_M_* and ***W****_Y_*. Under the linear model with zero conditional mediator–outcome residual covariance, the indirect effect was *ab*, the direct effect *c^′^* and the total effect *c^′^* + *ab*. Causal interpretation additionally requires correct temporal ordering and control of mediator–outcome confounding. Forward and reverse mediation models were fitted separately. Full-information maximum likelihood accommodated partial assay overlap under a missing-at-random assumption conditional on modeled data. Mediation results are summarized in **Table S11**.

We used *TransMap* to estimate program activity in excitatory neurons from data-driven and predefined gene sets^16^. The predefined sets were a published HEK293-derived TFEB/CLEAR network and astrocyte-responsive neuronal genes from human excitatory neurons co-cultured with mouse astrocytes^50,51^. We computed whitening principal component scores by projecting the gene-expression matrix *E* onto loadings *w* satisfying Σ̂*w* = *λR*_bg_*w* on the analyzed subspace, where Σ̂ was gene-expression covariance and *R*_bg_ residual-background covariance. The resulting donor scores *Ew* summarized directions with high program variance relative to background variance. Program scores in ROSMAP excitatory neurons were analyzed as quantitative traits using the *trans*-xQTL fine-mapping and colocalization procedures above.

### *APOE*-region xQTL-constrained kriging and mediation

We assembled localized molecular evidence across ROSMAP, MSBB, Knight-ADRC, MiGA, MetaBrain and STARNET within the *APOE* TAD-informed region. Overlapping and high-LD sets were grouped into 415 xQTL-derived candidate sets (**Supplementary Methods**). We used the same ADSP-derived LD reference as for GWAS fine-mapping. Functionally informed fine-mapping uses annotations to inform priors on variant effects^89,95^; we instead restrict conditional association testing to variants in prespecified xQTL sets.

To test AD association within xQTL-defined candidate sets while accounting for surrounding genetic signals, we propose an xQTL-constrained kriging test. For each candidate set *S*, we held out the entire set and conditioned on *C*, the remaining harmonized variants with observed GWAS statistics in the analysis window. Let *z* denote marginal GWAS scores, *R* their LD correlation matrix and *θ* joint genetic effects on the score scale. Under *z ∼ N* (*Rθ, R*), summary-statistic conditional regression96 gave the residual *e_S_ = z_S_ − R_S,C_R^+^_C,C_z_C_* and its covariance *V = R_S,S_ − R_S,C_R^+^_C,C_R_C,S_*, where + denotes the Moore–Penrose inverse. Thus *e_S_ ∼ N* (*V θ_S_, V*), with effects at conditioning variants removed from the residual mean. For each candidate with *V_ii_ >* 0, we tested *H*_0*,i*_: (*V θ_S_*)*_i_* = 0 using *t_i_ = e_i_/√V_ii_* and the two-sided probability *P_i_* = 2Φ(*−|t_i_|*), where Φ is the standard normal distribution function. Residual association at one candidate could reflect effects of other variants held out in the same set. Calibration assumed an LD covariance representing the GWAS scores and candidate selection independent of GWAS score noise. A set containing *m* prespecified candidate variants was reported when min*_i_ P_i_ <* 0.05/*m*, controlling the false-call probability for each null set by Bonferroni correction. All candidate variants contributed to *m*. When any candidate had zero conditional variance, the set-level *P* value and significance status were recorded as unavailable. We used simulations to estimate power and Type I error in the presence of genetic effects outside the tested sets (**Figure S14**; **Supplementary Methods**).

Mediation analyses of the prioritized modifier sets used the same approach as for *TMEM106B*, with additional adjustment in the outcome equations for both *ε*4 and *ε*2 dosages or *ε*4 dosage alone.

### Neuropathological associations and molecular mediation

We matched variants assigned to T1–T5 genes to ROSMAP GWAS summary statistics for amyloid plaques, neurofibrillary tangles and the rate of cognitive decline, without limiting the analysis to one variant per credible set or locus. For amyloid and tau pathology, we also matched these variants to published summary statistics from the neuropathology endophenotype GWAS meta-analysis (NPE meta-GWAS) of the National Alzheimer’s Coordinating Center, ROSMAP and Adult Changes in Thought^64^. Following allele harmonization, Benjamini–Hochberg correction was applied to unique matched variants within each resource and trait at FDR *<* 0.05. Significant associations were linked to genes, contexts and tiers. We displayed the associated genes and their xQTL support in six single-nucleus cell types (**Figure 6e**), with bulk and peripheral contexts included in **Figure S8**. Selected-locus mediation used matched ROSMAP genotypes, molecular measurements and outcomes, including microglial *BIN1* and neuronal *CD2AP* expression in analyses of neurofibrillary tangles and tangle burden (**Figure S8b,c**).

### Rare-variant molecular prioritization

We applied *Watershed* to 793 ROSMAP donors with matched whole-genome sequencing and multi-omic data, integrating annotations of conservation, genomic position and predicted deleteriousness of nearby rare variants with expression, splicing and protein abundance outliers. Outlier calling and variant annotation followed the published *Watershed* procedures^75^. The conditional random field modeled dependence among modality-specific regulatory effects and estimated their posterior probabilities for each gene–individual pair. Candidate functional rare variants were those with posterior probability *>* 0.5 in at least one modality. To test whether molecularly prioritized variants had larger effects on clinically diagnosed AD, we used GWAS summary statistics from the European Alzheimer & Dementia Biobank (EADB) cohort^6^. We applied an inverse normal transformation to absolute GWAS effect estimates for all variants also evaluated by *Watershed*. Linear models used the transformed effect estimates as the outcome and an indicator of whether a variant’s maximum posterior probability across individuals exceeded the specified threshold as the predictor. Analyses are described in **Supplementary Note 5** and posterior distributions in **Table S16**.

## Data Availability

The resource catalog at https://adsp-fgc.niagads.org/xqtl-resources lists the datasets, models and access requirements. xQTL Atlas summary statistics and single-context fine-mapping results are openly available through the NIAGADS Data Sharing Service (NG00184.v1) and can be browsed at https://xqtl.niagads.org/^13^. The AD Knowledge Portal catalogs the fitted xQTL and AD GWAS models under controlled access (project syn68872643; model folder syn69670588; AD GWAS fine-mapping models syn69670625) and lists variant and gene summaries separately (syn69865684).

The xQTL AD Loci Explorer provides an interactive view of the AD locus-to-gene evidence at https://xqtl.niagads.org/AD-loci-explorer. The AD locus-to-gene table and related tables for the 226-locus analysis are available in the data/20261102 directory of the Explorer repository (commit c7cfba3). Supplementary Tables are included in the Supplementary Information or supplied as numbered sheets in the accompanying Excel workbook.

Individual-level cohort data are subject to repository-specific access requirements. The ADSP Release 4 LD sketch is available through NIAGADS (accession NG00198) and the AD Knowledge Portal (syn75082260)^19^. The underlying whole-genome sequencing data are available under controlled access through NIAGADS (NG00067.v14). Public AD GWAS summary statistics are available from the original publications^6,7,23,24^. Access to the full summary statistics from the Wightman meta-analysis, including 23andMe data, requires approval from 23andMe. The 2026 EADB meta-analysis used to evaluate suggestive loci and the no-proxy and no-biobank versions used in sensitivity analyses are available in the GWAS Catalog under accessions GCST90704646, GCST90704647 and GCST90704648, respectively^25^.

## Acknowledgements

We thank the participants, brain donors, families and clinical and research teams of ROSMAP, MSBB, Knight-ADRC, MiGA and STARNET. This study was coordinated through the Alzheimer’s Disease Sequencing Project Functional Genomics Consortium (FunGen-AD), with contributions from consortium principal investigators, the xQTL and Data Standardization Working Groups and companion-study investigators.

## ROSMAP

ROSMAP is supported by NIH grants P30AG010161, P30AG072975, R01AG015819, R01AG017917, U01AG072572 and U01AG046152. Additional support for ROSMAP cohort and data generation came from R01AG043617, R01AG042210, R01AG036042, R01AG036836, R01AG032990, R01AG018023, RC2AG036547, P50AG016574, U01ES017155, KL2RR024151, K25AG041906-01, R01AG030146, K08AG034290, R01AG011101, and R01AG091534 (glycoproteomics)

## MiGA

The Microglia Genomic Atlas (MiGA) was funded by NIH/NIA grants to Towfique Raj (R01AG065926, U01AG068880, R21AG063130 and R21AG091272).

## ADSP genotype data

The Alzheimer’s Disease Sequencing Project (ADSP) provided individual-level genotype data used in this report. The Genome Center for Alzheimer’s Disease (GCAD; U54AG052427) processed and harmonized these data. The National Institute on Aging Alzheimer’s Disease Data Storage Site (NIAGADS; U24AG041689) at the University of Pennsylvania prepared, archived and distributed them. Both GCAD and NIAGADS were supported by the National Institute on Aging. We thank NIAGADS for xQTL portal development and resource distribution, and the AD Knowledge Portal for disseminating the models and annotations from this report. Additional consortium acknowledgements, cohort funding and the full consortium membership are provided in **Supplementary Note 6**.

### ADSP sequencing and analysis

The Discovery Phase analysis of sequence data is supported through UF1AG047133 (to Drs. Schellenberg, Farrer, Pericak-Vance, Mayeux, and Haines); U01AG049505 to Dr. Seshadri; U01AG049506 to Dr. Boerwinkle; U01AG049507 to Dr. Wijsman; and U01AG049508 to Dr. Goate and the Discovery Extension Phase analysis is supported through U01AG052411 to Dr. Goate, U01AG052410 to Dr. Pericak-Vance and U01 AG052409 to Drs. Seshadri and Fornage.

Sequencing for the Follow-up Study (FUS) is supported through U01AG057659 (to Drs. Pericak-Vance, Mayeux, and Vardarajan) and U01AG062943 (to Drs. Pericak-Vance and Mayeux). Data generation and harmonization in the Follow-up Phase is supported by U54AG052427 (to Drs. Schellenberg and Wang). The FUS Phase analysis of sequence data is supported through U01AG058589 (to Drs. Destefano, Boerwinkle, De Jager, Fornage, Seshadri, and Wijsman), U01AG058654 (to Drs. Haines, Bush, Farrer, Martin, and Pericak-Vance), U01AG058635 (to Dr. Goate), RF1AG058066 (to Drs. Haines, Pericak-Vance, and Scott), RF1AG057519 (to Drs. Farrer and Jun), R01AG048927 (to Dr. Farrer), and RF1AG054074 (to Drs. Pericak-Vance and Beecham).

#### ADGC cohorts

The Alzheimer’s Disease Genetics Consortium (ADGC) cohorts include Adult Changes in Thought (ACT; U01 AG006781, U19 AG066567); the Alzheimer’s Disease Research Centers (ADRC; P30 AG062429, P30 AG066468, P30 AG062421, P30 AG066509, P30 AG066514, P30 AG066530, P30 AG066507, P30 AG066444, P30 AG066518, P30 AG066512, P30 AG066462, P30 AG072979, P30 AG072972, P30 AG072976, P30 AG072978, P30 AG072977, P30 AG066519, P30 AG062677, P30 AG079280, P30 AG062422, P30 AG066511, P30 AG072946, P30 AG062715, P30 AG072973, P30 AG066506, P30 AG066508, P30 AG066515, P30 AG072947, P30 AG072931, P30 AG066546, P20 AG068024, P20 AG068053, P20 AG068077, P20 AG068082, P30 AG072958, P30 AG072959); the Chicago Health and Aging Project (CHAP; R01 AG11101, RC4 AG039085, K23 AG030944); Indiana Memory and Aging Study (IMAS; R01 AG019771); Indianapolis Ibadan (R01 AG009956, P30 AG010133); the Memory and Aging Project (MAP); Mayo Clinic (MAYO; R01 AG032990, U01 AG046139, R01 NS080820, RF1 AG051504, P50 AG016574); Mayo Parkinson’s Disease controls (NS039764, NS071674, 5RC2HG005605); University of Miami (R01 AG027944, R01 AG028786, R01 AG019085, IIRG09133827, A2011048); the Multi-Institutional Research in Alzheimer’s Genetic Epidemiology Study (MIRAGE; R01 AG09029, R01 AG025259); the National Centralized Repository for Alzheimer’s Disease and Related Dementias (NCRAD; U24 AG021886); the National Institute on Aging Late Onset Alzheimer’s Disease Family Study (NIA-LOAD; U24 AG056270); the Religious Orders Study (ROS); the Texas Alzheimer’s Research and Care Consortium (TARCC; funded by the Darrell K Royal Texas Alzheimer’s Initiative); Vanderbilt University/Case Western Reserve University (VAN/CWRU; R01 AG019757, R01 AG021547, R01 AG027944, R01 AG028786, P01 NS026630, and Alzheimer’s Association); the Washington Heights-Inwood Columbia Aging Project (WHICAP; RF1 AG054023); the University of Washington Families (VA Research Merit Grant, NIA: P50AG005136, R01AG041797, NINDS: R01NS069719); the Columbia University Hispanic Estudio Familiar de Influencia Genetica de Alzheimer (EFIGA; RF1 AG015473); the University of Toronto (UT; funded by Wellcome Trust, Medical Research Council, Canadian Institutes of Health Research); and Genetic Differences (GD; R01 AG007584). The ROS, MAP and Rush ADRC awards are listed under “ROSMAP” in the main Acknowledgements.

#### CHARGE cohorts

The Cohorts for Heart and Aging Research in Genomic Epidemiology (CHARGE) cohorts participating in the ADSP include the following: Austrian Stroke Prevention Study (ASPS), ASPS-Family study, and the Prospective Dementia Registry-Austria (ASPS/PRODEM-Aus), the Atherosclerosis Risk in Communities (ARIC) Study, the Cardiovascular Health Study (CHS), the Erasmus Rucphen Family Study (ERF), the Framingham Heart Study (FHS), and the Rotterdam Study (RS).

The CHARGE cohorts are supported in part by National Heart, Lung, and Blood Institute (NHLBI) infrastructure grant HL105756 (Psaty), RC2HL102419 (Boerwinkle) and the neurology working group is supported by the National Institute on Aging (NIA) R01 grant AG033193.

ASPS is funded by the Austrian Science Fond (FWF) grant number P20545-P05 and P13180 and the Medical University of Graz. The ASPS-Fam is funded by the Austrian Science Fund (FWF) project (I904), the EU Joint Programme – Neurodegenerative Disease Research (JPND) in frame of the BRIDGET project (Austria, Ministry of Science) and the Medical University of Graz and the Steiermärkische Krankenanstalten Gesellschaft. PRODEM-Austria is supported by the Austrian Research Promotion agency (FFG; Project No. 827462) and by the Austrian National Bank (Anniversary Fund, project 15435).

ARIC research is carried out as a collaborative study supported by NHLBI contracts (HHSN268201100005C, HHSN268201100006C, HHSN268201100007C, HHSN268201100008C, HHSN268201100009C, HHSN268201100010C, HHSN268201100011C, and HHSN268201100012C). Neurocognitive data in ARIC is collected by U01 2U01HL096812, 2U01HL096814, 2U01HL096899, 2U01HL096902, 2U01HL096917 from the NIH (NHLBI, NINDS, NIA and NIDCD), and with previous brain MRI examinations funded by R01-HL70825 from the NHLBI.

CHS research was supported by contracts HHSN268201200036C, HHSN268200800007C, N01HC55222, N01HC85079, N01HC85080, N01HC85081, N01HC85082, N01HC85083, N01HC85086, and grants U01HL080295 and U01HL130114 from the NHLBI with additional contribution from the National Institute of Neurological Disorders and Stroke (NINDS). Additional support was provided by R01AG023629, R01AG15928, and R01AG20098 from the NIA.

FHS research is supported by NHLBI contracts N01-HC-25195 and HHSN268201500001I. This study was also supported by additional grants from the NIA (R01s AG054076, AG049607 and AG033040) and NINDS (R01 NS017950).

The ERF study as a part of EUROSPAN (European Special Populations Research Network) was supported by European Commission FP6 STRP grant number 018947 (LSHG-CT-2006-01947) and also received funding from the European Community’s Seventh Framework Programme (FP7/2007-2013)/grant agreement HEALTH-F4-2007-201413 by the European Commission under the programme “Quality of Life and Management of the Living Resources” of 5th Framework Programme (no. QLG2-CT-2002-01254). High-throughput analysis of the ERF data was supported by a joint grant from the Netherlands Organization for Scientific Research and the Russian Foundation for Basic Research (NWO-RFBR 047.017.043).

The Rotterdam Study is funded by Erasmus Medical Center and Erasmus University, Rotterdam, the Netherlands Organization for Health Research and Development (ZonMw), the Research Institute for Diseases in the Elderly (RIDE), the Ministry of Education, Culture and Science, the Ministry for Health, Welfare and Sports, the European Commission (DG XII), and the municipality of Rotterdam. Genetic data sets are also supported by the Netherlands Organization of Scientific Research NWO Investments (175.010.2005.011, 911-03-012), the Genetic Laboratory of the Department of Internal Medicine, Erasmus MC, the Research Institute for Diseases in the Elderly (014-93-015; RIDE2), and the Netherlands Genomics Initiative (NGI)/Netherlands Organization for Scientific Research (NWO) Netherlands Consortium for Healthy Aging (NCHA), project 050-060-810.

All studies are grateful to their participants, faculty and staff. The content of these manuscripts is solely the responsibility of the authors and does not necessarily represent the official views of the National Institutes of Health or the U.S. Department of Health and Human Services.

#### Follow-up Study cohorts

The FUS cohorts include the Alzheimer’s Disease Research Centers (ADRC; P30 AG062429, P30 AG066468, P30 AG062421, P30 AG066509, P30 AG066514, P30 AG066530, P30 AG066507, P30 AG066444, P30 AG066518, P30 AG066512, P30 AG066462, P30 AG072979, P30 AG072972, P30 AG072976, P30 AG072978, P30 AG072977, P30 AG066519, P30 AG062677, P30 AG079280, P30 AG062422, P30 AG066511, P30 AG072946, P30 AG062715, P30 AG072973, P30 AG066506, P30 AG066508, P30 AG066515, P30 AG072947, P30 AG072931, P30 AG066546, P20 AG068024, P20 AG068053, P20 AG068077, P20 AG068082, P30 AG072958, P30 AG072959); Amish Protective Variant Study (RF1AG058066); Cache County Study (R01AG11380, R01AG031272, R01AG21136, RF1AG054052); Case Western Reserve University Brain Bank (CWRUBB; P50AG008012); Case Western Reserve University Rapid Decline (CWRURD; RF1AG058267, NU38CK000480); CubanAmerican Alzheimer’s Disease Initiative (CuAADI; 3U01AG052410); Estudio Familiar de Influencia Genetica en Alzheimer (EFIGA; 5R37AG015473, RF1AG015473, R56AG051876); Genetic and Environmental Risk Factors for Alzheimer Disease Among African Americans Study (GenerAAtions; 2R01AG09029, R01AG025259, 2R01AG048927); Gwangju Alzheimer and Related Dementias Study (GARD; U01AG062602); Hillblom Aging Network (2014-A-004-NET, R01AG032289, R01AG048234); Hussman Institute for Human Genomics Brain Bank (HIHGBB; R01AG027944, Alzheimer’s Association “Identification of Rare Variants in Alzheimer Disease”); Ibadan Study of Aging (IBADAN; 5R01AG009956); Longevity Genes Project (LGP) and LonGenity (R01AG042188, R01AG044829, R01AG046949, R01AG057909, R01AG061155, P30AG038072); Mexican Health and Aging Study (MHAS; R01AG018016); Multi-Institutional Research in Alzheimer’s Genetic Epidemiology (MIRAGE; 2R01AG09029, R01AG025259, 2R01AG048927); Northern Manhattan Study (NOMAS; R01NS29993); Peru Alzheimer’s Disease Initiative (PeADI; RF1AG054074); Puerto Rican 1066 (PR1066; Wellcome Trust [GR066133/GR080002], European Research Council [340755]); Puerto Rican Alzheimer Disease Initiative (PRADI; RF1AG054074); Reasons for Geographic and Racial Differences in Stroke (REGARDS; U01NS041588); Research in African American Alzheimer Disease Initiative (REAAADI; U01AG052410); the Religious Orders Study (ROS; R01 AG42210); the RUSH Memory and Aging Project (MAP; R01 AG42210); Stanford Extreme Phenotypes in AD (R01AG060747); University of Miami Brain Endowment Bank (MBB); University of Miami/Case Western/North Carolina A&T African American (UM/CASE/NCAT; U01AG052410, R01AG028786); Wisconsin Registry for Alzheimer’s Prevention (WRAP; R01AG027161 and R01AG054047); Mexico-Southern California Autosomal Dominant Alzheimer’s Disease Consortium (R01AG069013); Center for Cognitive Neuroscience and Aging (R01AG047649); and the A4 Study (R01AG063689, U19AG010483 and U24AG057437). Further awards for ROS, MAP and the Rush ADRC are listed under “ROSMAP” in the main Acknowledgements.

#### Sequencing centers and data resources

The four Large-Scale Genome Sequencing and Analysis Centers (LSAC) are the Human Genome Sequencing Center at the Baylor College of Medicine (U54 HG003273), the Broad Institute Genome Center (U54HG003067), The American Genome Center at the Uniformed Services University of the Health Sciences (U01AG057659), and the Washington University Genome Institute (U54HG003079). Genotyping and sequencing for the ADSP FUS is also conducted at John P. Hussman Institute for Human Genomics (HIHG) Center for Genome Technology (CGT).

Biological samples and associated phenotypic data used in primary data analyses were stored at Study Investigators institutions, and at the National Centralized Repository for Alzheimer’s Disease and Related Dementias (NCRAD, U24AG021886) at Indiana University funded by NIA. Associated Phenotypic Data used in primary and secondary data analyses were provided by Study Investigators, the NIA funded Alzheimer’s Disease Centers (ADCs), and the National Alzheimer’s Coordinating Center (NACC, U24AG072122) and the National Institute on Aging Genetics of Alzheimer’s Disease Data Storage Site (NIAGADS, U24AG041689) at the University of Pennsylvania, funded by NIA. This research was supported in part by the Intramural Research Program of the National Institutes of Health, National Library of Medicine. Contributors to the Genetic Analysis Data included Study Investigators on projects that were individually funded by NIA, and other NIH institutes, and by private U.S. organizations, or foreign governmental or nongovernmental organizations.

#### Familial Alzheimer Sequencing project and Knight ADRC (sa000004 and sa000008)

This work was supported by grants from the National Institutes of Health (R01AG044546, P01AG003991, RF1AG053303, R01AG058501, U01AG058922, RF1AG058501 and R01AG057777). The recruitment and clinical characterization of research participants at Washington University were supported by NIH P50 AG05681, P01 AG03991, and P01 AG026276. This work was supported by access to equipment made possible by the Hope Center for Neurological Disorders, and the Departments of Neurology and Psychiatry at Washington University School of Medicine.

We thank the contributors who collected samples used in this study, as well as patients and their families, whose help and participation made this work possible.

#### Early-onset Alzheimer disease and related phenotypes (sa000023)

This work was supported by the National Institutes of Health (NIH) grant R01AG064614. The ADSP-FUS is supported by U01AG057659.

The National Institutes of Health, National Institute on Aging (NIH-NIA) supported this work through the following grants: ADGC, U01 AG032984, RC2 AG036528; samples from the National Centralized Repository for Alzheimer’s Disease and Related Dementias (NCRAD), which receives government support under a cooperative agreement grant (U24 AG21886) awarded by the National Institute on Aging (NIA), were used in this study. Sequencing data generation and harmonization is supported by the Genome Center for Alzheimer’s Disease, U54AG052427, and data sharing is supported by NIAGADS, U24AG041689. We thank contributors who collected samples used in this study, as well as patients and their families, whose help and participation made this work possible.

NIH grants supported enrollment and data collection for the individual studies including the Alzheimer’s Disease Centers (ADC): P30 AG062429 (PI: James Brewer, MD, PhD); P30 AG066468 (PI: Oscar Lopez, MD); P30 AG062421 (PI: Bradley Hyman, MD, PhD); P30 AG066509 (PI: Thomas Grabowski, MD); P30 AG066514 (PI: Mary Sano, PhD); P30 AG066530 (PI: Helena Chui, MD); P30 AG066507 (PI: Marilyn Albert, PhD); P30 AG066444 (PI: John Morris, MD); P30 AG066518 (PI: Jeffrey Kaye, MD); P30 AG066512 (PI: Thomas Wisniewski, MD); P30 AG066462 (PI: Scott Small, MD); P30 AG072979 (PI: David Wolk, MD); P30 AG072972 (PI: Charles DeCarli, MD); P30 AG072976 (PI: Andrew Saykin, PsyD); the Rush ADRC (PI: David Bennett, MD; see “ROSMAP” in the main Acknowledgements); P30 AG072978 (PI: Neil Kowall, MD); P30 AG072977 (PI: Robert Vassar, PhD); P30 AG066519 (PI: Frank LaFerla, PhD); P30 AG062677 (PI: Ronald Petersen, MD, PhD); P30 AG079280 (PI: Eric Reiman, MD); P30 AG062422 (PI: Gil Rabinovici, MD); P30 AG066511 (PI: Allan Levey, MD, PhD); P30 AG072946 (PI: Linda Van Eldik, PhD); P30 AG062715 (PI: Sanjay Asthana, MD, FRCP); P30 AG072973 (PI: Russell Swerdlow, MD); P30 AG066506 (PI: Todd Golde, MD, PhD); P30 AG066508 (PI: Stephen Strittmatter, MD, PhD); P30 AG066515 (PI: Victor Henderson, MD, MS); P30 AG072947 (PI: Suzanne Craft, PhD); P30 AG072931 (PI: Henry Paulson, MD, PhD); P30 AG066546 (PI: Sudha Seshadri, MD); P20 AG068024 (PI: Erik Roberson, MD, PhD); P20 AG068053 (PI: Justin Miller, PhD); P20 AG068077 (PI: Gary Rosenberg, MD); P20 AG068082 (PI: Angela Jefferson, PhD); P30 AG072958 (PI: Heather Whitson, MD); P30 AG072959 (PI: James Leverenz, MD). The Miami ascertainment and research were supported in part through RF1AG054080, R01AG027944, R01AG019085, R01AG028786-02, RC2AG036528. The Columbia ascertainment and research were supported in part through R37AG015473 and U24AG056270. The University of Washington ascertainment and research were supported in part through R01AG044546, RF1AG053303, RF1AG058501, U01AG058922 and R01AG064877.

#### APOE Extremes WGS Study (sa000013)

We would like to thank study participants, their families, and the sample collectors for their invaluable contributions. This research was supported in part by the National Institute on Aging grant U01AG049508 (PI: Alison M. Goate) and U01AG052411 (MPIs: Alison Goate, Carlos Cruchaga, Bin Zhang). This research was supported in part by the National Institute on Aging Intramural Program (MPIs: Sonja Scholz, Bryan Traynor, Andrew Singleton). This research was supported in part by Genentech, Inc. (PI: Alison Goate, Robert Graham).

The NACC database is funded by NIA/NIH Grant U01 AG016976. NACC data are contributed by these NIA funded ADCs: P30 AG013846 (PI: Neil Kowall, MD); P50 AG008702 (PI: Scott Small, MD); P50 AG025688 (PI: Allan Levey, MD, PhD); P30 AG010133 (PI: Andrew Saykin, PsyD); P50 AG005146 (PI: Marilyn Albert, PhD); P50 AG005134 (PI: Bradley Hyman, MD, PhD); P50 AG016574 (PI: Ronald Petersen, MD, PhD); P30 AG013854 (PI: M. Marsel Mesulam, MD); P30 AG008017 (PI: Jeffrey Kaye, MD); the Rush ADRC (PI: David Bennett, MD; see “ROSMAP” in the main Acknowledgements); P30 AG010129 (PI: Charles DeCarli, MD); P50 AG016573 (PI: Frank LaFerla, PhD); P50 AG005131 (PI: Douglas Galasko, MD); P30 AG028383 (PI: Linda Van Eldik, PhD); P30 AG010124 (PI: John Trojanowski, MD, PhD); P50 AG005142 (PI: Helena Chui, MD); P30 AG012300 (PI: Roger Rosenberg, MD); P50 AG005136 (PI: Thomas Grabowski, MD); P50 AG005681 (PI: John Morris, MD); P30 AG028377 (Kathleen Welsh-Bohmer, PhD); and P50 AG008671 (PI: Henry Paulson, MD, PhD).

Samples from the National Cell Repository for Alzheimer’s Disease (NCRAD), which receives government support under a cooperative agreement grant (U24 AG21886) awarded by the National Institute on Aging (NIA), were used in this study. We thank contributors who collected samples used in this study, as well as patients and their families, whose help and participation made this work possible.

The Alzheimer’s Disease Genetics Consortium supported the collection of samples used in this study through National Institute on Aging (NIA) grants U01AG032984 and RC2AG036528.

#### NIH, CurePSP and Tau Consortium PSP WGS (sa000015)

This project was funded by the NIH grant UG3NS104095 and supported by grants U54NS100693 and U54AG052427. Queen Square Brain Bank is supported by the Reta Lila Weston Institute for Neurological Studies and the Medical Research Council UK. The Mayo Clinic Florida had support from a Morris K. Udall Parkinson’s Disease Research Center of Excellence (NINDS P50 NS072187), CurePSP and the Tau Consortium. The samples from the University of Pennsylvania are supported by NIA grant P01AG017586.

#### Accelerating Medicines Partnership for Alzheimer’s Disease (sa000011)

##### Mayo RNAseq Study

Study data were provided by the following sources: The Mayo Clinic Alzheimer’s Disease Genetic Studies, led by Dr. Nilufer Ertekin-Taner and Dr. Steven G. Younkin, Mayo Clinic, Jacksonville, FL using samples from the Mayo Clinic Study of Aging, the Mayo Clinic Alzheimer’s Disease Research Center, and the Mayo Clinic Brain Bank. Data collection was supported through funding by NIA grants P50 AG016574, R01 AG032990, U01 AG046139, R01 AG018023, U01 AG006576, U01 AG006786, R01 AG025711, R01 AG017216, R01 AG003949, NINDS grant R01 NS080820, CurePSP Foundation, and support from Mayo Foundation. Study data includes samples collected through the Sun Health Research Institute Brain and Body Donation Program of Sun City, Arizona. The Brain and Body Donation Program is supported by the National Institute of Neurological Disorders and Stroke (U24 NS072026 National Brain and Tissue Resource for Parkinson’s Disease and Related Disorders), the National Institute on Aging (P30 AG19610 Arizona Alzheimer’s Disease Core Center), the Arizona Department of Health Services (contract 211002, Arizona Alzheimer’s Research Center), the Arizona Biomedical Research Commission (contracts 4001, 0011, 05-901 and 1001 to the Arizona Parkinson’s Disease Consortium) and the Michael J. Fox Foundation for Parkinson’s Research.

##### ROSMAP

We are grateful to the participants in the Religious Orders Study and the Memory and Aging Project. See “ROSMAP” in the main Acknowledgements for cohort and data-generation support.

##### Mount Sinai Brain Bank (MSBB)

This work was supported by the grants R01AG046170, RF1AG054014, RF1AG057440 and R01AG057907 from the NIH/National Institute on Aging (NIA). R01AG046170 is a component of the AMP-AD Target Discovery and Preclinical Validation Project. Brain tissue collection and characterization was supported by NIH HHSN271201300031C.

#### University of Pittsburgh, Kamboh study (sa000012)

This study was supported by the National Institute on Aging (NIA) grants AG030653, AG041718, AG064877 and P30-AG066468.

#### Cache County Study (sa000014)

We acknowledge the generous contributions of the Cache County Memory Study participants. Sequencing for this study was funded by RF1AG054052 (PI: John S.K. Kauwe).

## Author Contributions

Philip L. De Jager and Gao Wang conceived the study. Gao Wang designed, coordinated and supervised the analyses and wrote the manuscript. Philip L. De Jager contributed to interpretation of the results and manuscript editing. Ru Feng, Hao Sun, Anqi Wang, Alexandre Pelletier and Yining Li performed the analyses. Jenny Anak Empawi developed the xQTL AD Loci Explorer. Lu Zeng contributed neuropathology GWAS and pathology association analyses, with additional AD gene prioritizations. Tabassum Fabiha contributed to the *cV2F* analysis. Esther Ann Robb and Daniel Nachun performed the rare functional variant analysis. FunGen-AD group leaders supervised trainees in their respective groups, and consortium members contributed to scientific discussions and manuscript revision. Authors of the companion studies contributed analyses relevant to this work.

## Code Availability

The FunGen-xQTL Computational Protocol provides code for molecular QTL analysis and integration with GWAS (https://github.com/StatFunGen/xqtl-protocol)^97^. The xQTL AD Loci Explorer repository (https://github.com/StatFunGen/xQTL-AD-loci-explorer) provides the code and input manifests to integrate AD GWAS and xQTL results, reproduce the reported locus and gene counts, and build the unified AD locus-to-gene table. It also includes the released tables and instructions for obtaining the analysis inputs, including xQTL model outputs on Synapse (see **Data Availability**).

---

**Extended Data Figure 1:**
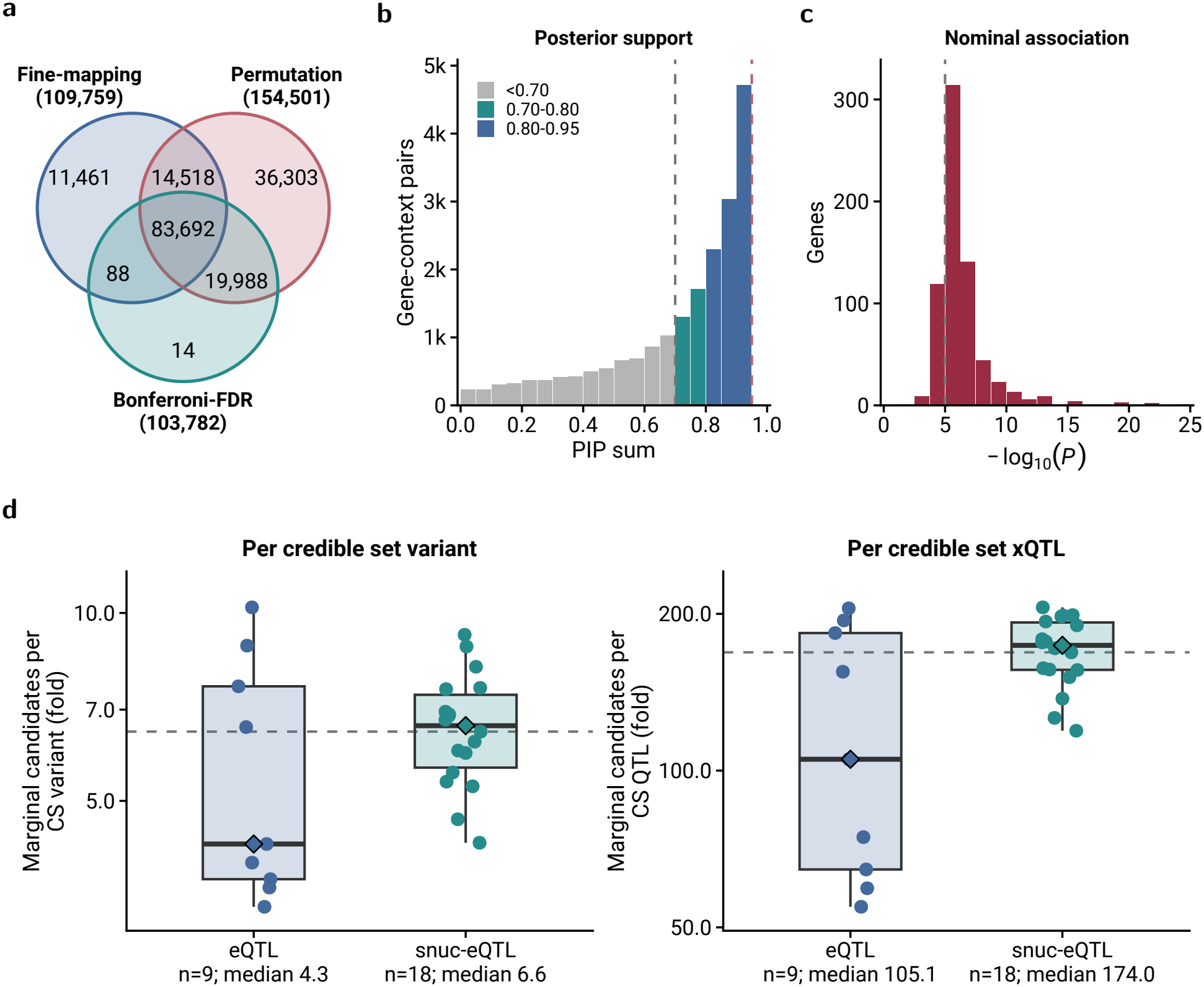
Fine-mapped and marginal discovery across matched *cis*-xQTL contexts. **a**, Overlap of gene–context pairs detected by fine-mapping, permutation testing and Bonferroni-FDR across 27 matched contexts. **b,** Sums of posterior inclusion probabilities (PIPs) for gene–context pairs detected by Bonferroni-FDR but below the fine-mapping threshold in the same context. Dashed lines mark 0.70 and 0.95. **c,** For genes detected by fine-mapping but not by permutation testing, the smallest nominal *P* across contexts at the highest-PIP credible set variant in each context. Only genes with matched *P* values are plotted. The dashed line marks *P* = 10*^−^*^5^. **d,** Ratios of significant marginal variant–gene associations to variant records in 95% credible sets (left) or to the number of sets (right), after matching genes within each context. Points represent contexts, diamonds mark medians for bulk and single-nucleus eQTL, and dashed lines mark medians across all contexts.

**Extended Data Figure 2:**
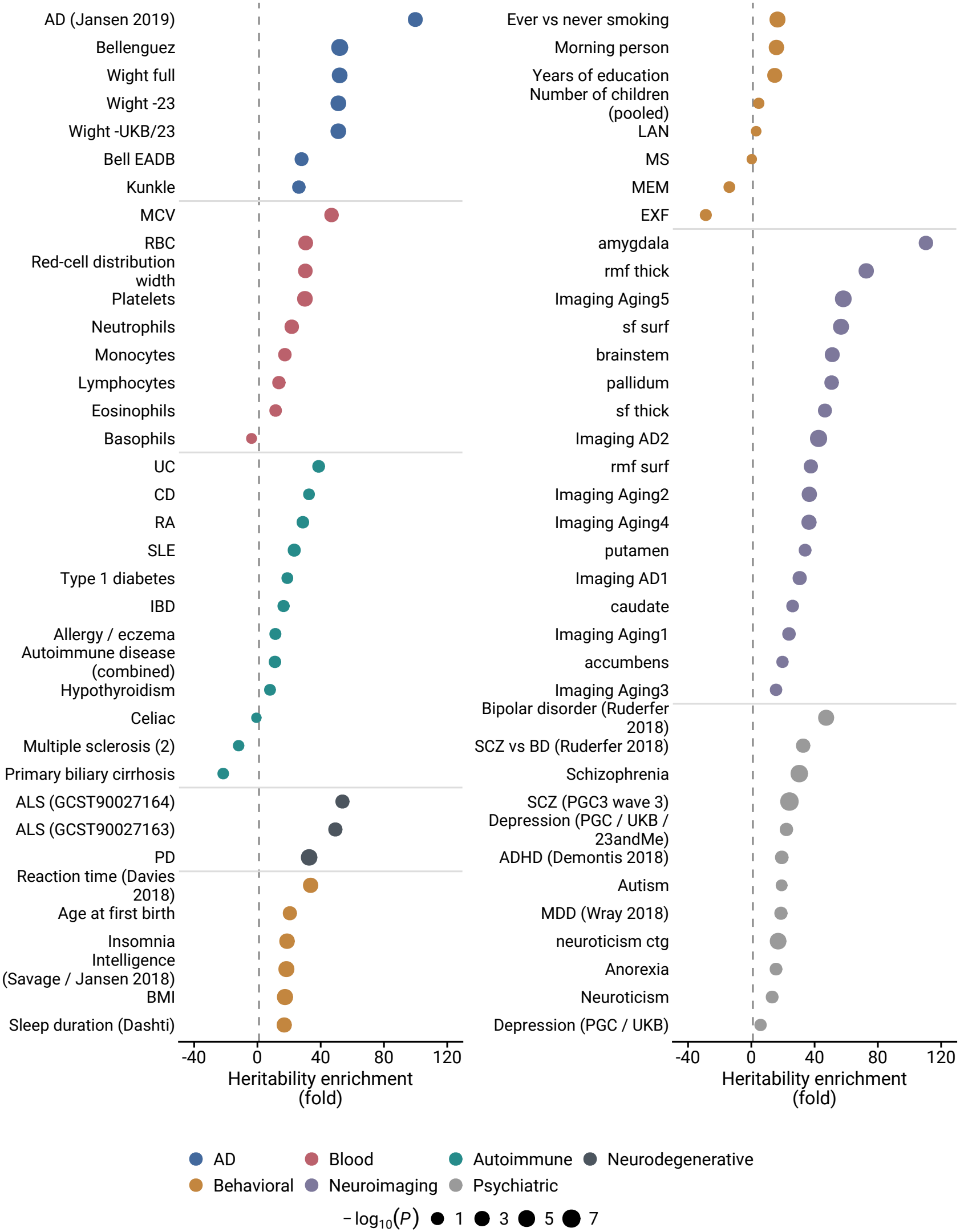
SNP heritability enrichment for the ROSMAP multi-context posterior annotation. Each point represents a GWAS. Color denotes trait category and size gives *−* log_10_(*P*) for the enrichment test. The dashed line marks an enrichment of 1, corresponding to mean genome-wide per-SNP heritability (**Supplementary Methods**).

**Extended Data Figure 3:**
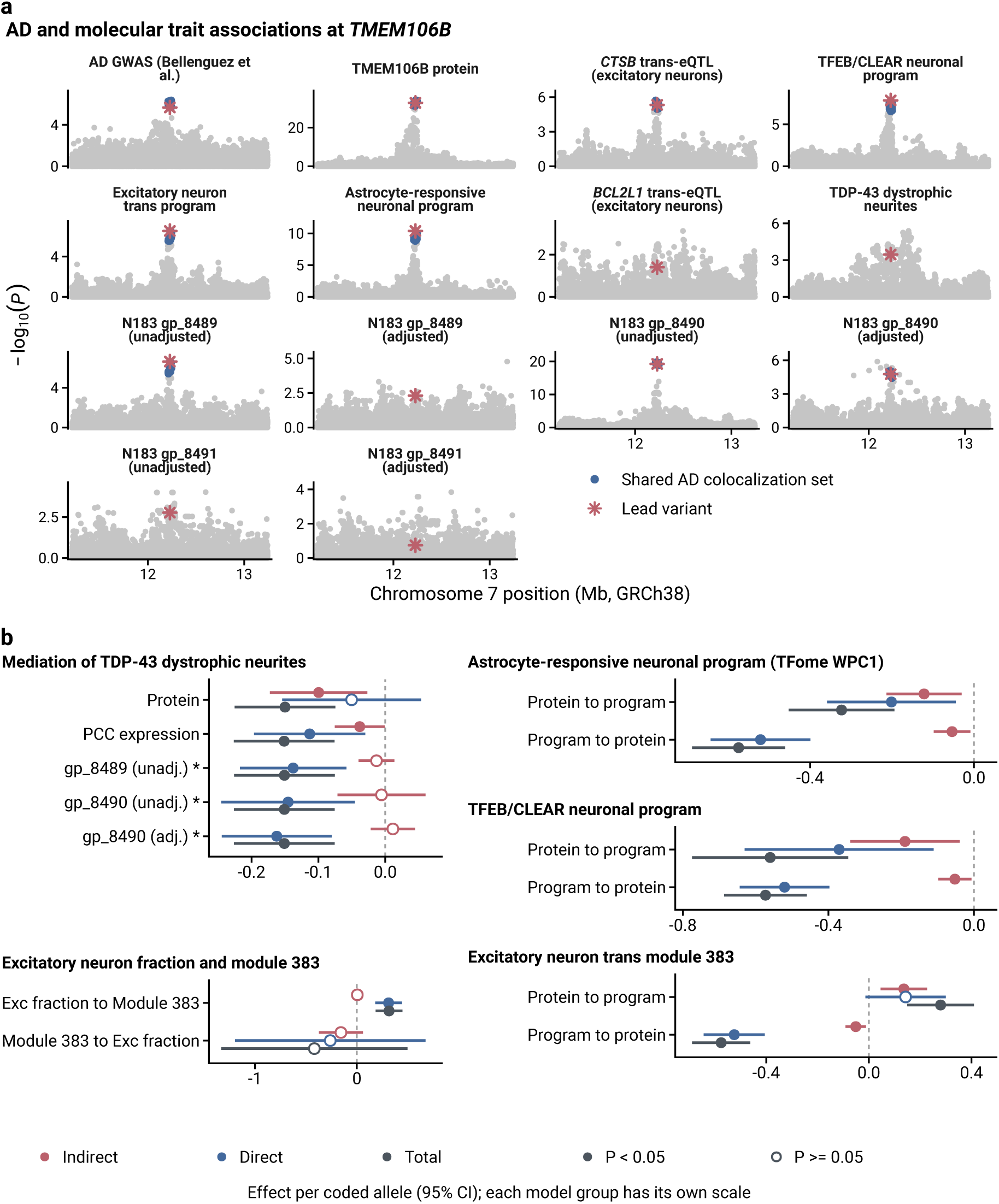
Regional colocalization and molecular mediation at *TMEM106B*. **a**, Marginal association tracks for AD GWAS^6^ and the molecular and pathology traits analyzed jointly with *ColocBoost*. Blue points mark the 65-variant colocalization confidence set (CoS; purity 0.97) in the AD track and the eight traits that share it. Rose stars mark the lead variant in every track. Three glycopeptide measures, the *BCL2L1 trans*-eQTL and TDP-43 did not share this set. **b,** Mediation models for TDP-43 dystrophic neurite burden and bidirectional models pairing neuronal programs with protein abundance or, for module 383, with excitatory neuron fraction. TFome WPC1 and module 383 had the smallest *P* values for the indirect effect through protein abundance in their respective screens. WPC1, first whitening principal component. Filled points mark nominal *P <* 0.05. Asterisks mark glycopeptides sharing the AD signal in **a**. See **Supplementary Methods** and **Table S11**.

