## Supplementary Information for "Broad and deep dissection of Alzheimer’s disease loci through integrative xQTL modeling"

### Supplementary Notes

#### Supplementary Note 1. Additional gene and context assignments at AD loci

Gene and molecular-event assignments across contexts are listed in the unified 226-locus evidence table (**Table S7**).

**Multiple gene assignments at chr16p11.2** The chr16p11.2 AD locus lies within the dosage-sensitive BP4–BP5 interval[6,7,98]. Localized xQTL assignments implicated *YPEL3* and *INO80E* expression, *DOC2A* protein abundance and *MAPK3* expression among several neighboring genes (**Figure 5b**). These assignments identify different molecular processes and cellular contexts for follow-up within the same locus.

Prior studies reported AD colocalization with *INO80E* splicing and expression in excitatory neurons and oligodendrocytes[6,26]. Our analysis identified localized expression evidence in astrocytes, inhibitory neurons and oligodendrocyte precursor cells (OPCs), as well as excitatory neurons and oligodendrocytes. Bulk-brain expression evidence was also present in Knight-ADRC and MetaBrain. RNA-processing evidence included productive splicing in posterior cingulate cortex (PCC) and unproductive splicing in dorsolateral prefrontal cortex (DLPFC), with methylation signals also present in DLPFC (**Table S7**).

Previous studies reported AD colocalization with *YPEL3* expression and splicing[6,26]. Our analysis identified localized expression evidence in oligodendrocytes, excitatory neurons, inhibitory neurons and macrophages, with bulk-brain expression evidence in Knight-ADRC and MetaBrain. Experiments in zebrafish showed that the *YPEL3* ortholog is required for oligodendrocyte development and myelination[99], supporting functional follow-up of the oligodendrocyte assignment. Productive splicing was supported in anterior caudate, DLPFC and PCC (**Table S7**).

**Gene assignments at chr17q21.31** Structural variation and tissue-specific expression within the *MAPT* H1/H2 inversion complicate gene assignment at chr17q21.31[100–102]. For the common AD association, localized bulk-brain expression evidence prioritized *ARL17A* at T2, whereas *MAPT* and *KANSL1* had T3 support (**Figure 5c**; **Table S7**).

**Expression and splicing evidence at *CR2*, *EFCAB13* and *TLCD3B*** Bulk-brain expression evidence linked AD-associated variation to *CR2*, adding an RNA-level assignment to prior associations between the *CR1* AD locus and cerebrospinal fluid *CR2* abundance[103]. At *EFCAB13*, a productive sQTL in ROSMAP anterior caudate linked AD-associated variation to RNA processing, extending prior evidence for its alternative splicing in multiple sclerosis (MS)[104]. At *TLCD3B*, productive splicing in ROSMAP anterior caudate, DLPFC and PCC, and unproductive splicing in PCC, supported the AD assignment.

***JAZF1* regulatory evidence across AD and MS** Prior epigenomic analysis linked rs9648346 to *JAZF1* in a microglial chromatin-accessibility peak, with predicted disruption of a SPI1/PU.1 motif and supporting eQTL and PLAC-seq evidence[105]. Our localized AD-xQTL assignments implicated microglial and OPC expression. We also identified neuronal and glial expression evidence and unproductive splicing in PCC (**Table S7**). *JAZF1* expression has also been implicated in AD risk in $CD4^+$ naïve and central-memory T cells and in MS susceptibility across brain and immune-cell contexts[106,107].

**RNA and protein evidence at *ICA1L* and *CTSH*** Prior brain-protein analyses implicated *ICA1L* and *CTSH* in AD[4]. For *ICA1L*, our localized assignments included astrocyte and excitatory-neuron expression and brain protein abundance. At *CTSH*, the *ColocBoost* companion study identified a 95% AD-xQTL CoS linking astrocyte and excitatory-neuron expression with DLPFC unproductive splicing and protein abundance[20]. Protein evidence also included parahippocampal gyrus, and fine-mapping support was present in inhibitory neurons (**Table S7**). A previous study found that *CTSH* knockout increased A$\beta$ phagocytosis in human microglia[108]. Our analysis identified AD colocalization with *CTSH* expression in astrocytes and excitatory neurons.

**Additional molecular contexts at *PICALM*** Experimental work at *PICALM* showed that the AD risk allele of rs10792832 reduces PU.1 binding and *PICALM* expression in microglia, with effects on lipid handling and phagocytosis[109]. Our localized assignments additionally implicated astrocyte expression and unproductive splicing in anterior caudate, DLPFC and PCC (**Table S7**). Companion quantile QTL (qQTL) analysis at rs10792832 found approximately homogeneous genetic effects across the microglial *PICALM* expression distribution but heterogeneous effects in astrocytes. Mediation analysis and attenuation of astrocyte heterogeneity after conditioning on microglial expression suggested a microglia-to-astrocyte regulatory relationship for functional testing[40].

#### Supplementary Note 2. AD gene prioritization across studies

We asked whether genes nominated at specific AD signals recovered the biological processes implicated by other studies. SingleBrain nominated 138 AD genes by colocalization, with Mendelian randomization support for 47[2]. PsychAD snTWAS combined variant effects to test genetically predicted expression for each gene[9]. We evaluated the 410 AD genes reported at the study's FDR threshold. We also applied a Bonferroni threshold to the snTWAS results in the study's supplementary tables, yielding 158 genes. The ADSP Gene Verification Committee (GVC) catalog provided an expert assessment of genetic evidence across studies[27]. **Table S9** compares the atlas methods and data, and **Supplementary Methods** describes gene selection.

T1–T2 and SingleBrain were both enriched for all six amyloid and APP terms. T1–T2 also showed enrichment for microglial, complement, lipid and immune processes that were not enriched in SingleBrain. T1–T2 and the high-confidence GVC set were each enriched for 31 of the 35 selected GO terms, but four of the five complement terms were enriched in T1–T2 compared with one in the GVC set (**Figure S6a**). The high-confidence GVC set was the only one enriched for the KEGG *Alzheimer disease* pathway (adjusted $P = 0.0067$). The GO comparison was restricted to terms enriched in at least two sources (**Supplementary Methods**).

Every T1 gene appeared in the GVC catalog or at least one of the two atlas lists. Eight of 39 T2 genes and 29 of 65 T3 genes were absent from all three lists (**Figure S6c,d**).

Three examples show what the variant evidence adds to the gene nominations (**Figure S6f–h**).

***FCER1G* (T2)** *FCER1G* encodes an immune signaling adaptor involved in phagocytosis[110]. It had TWAS and MR support, with eQTL evidence in bulk brain and blood monocytes. Two of the variants supporting its T2 assignment also had T5 evidence for *NDUFS2* and single-context eQTL evidence for *ADAMTS4*, which did not meet the tier criteria. At three other AD loci, *FCER1G* had only T6 support from distributional QTL evidence (**Table S7**). In STRING, it was connected to nine GVC genes, including *TREM2*, *INPP5D* and *PLCG2* (**Figure S6f**).

***SIRPA* (T3)** *SIRPA* encodes a CD47 receptor that regulates phagocytosis and microglial synaptic pruning[111]. Previous studies linked its protein abundance to AD in cerebrospinal fluid and plasma[45,112]. At the AD locus, eight candidate variants had multi-gene fine-mapping support for both *SIRPA* and *SIRPB1*. Only *SIRPA* also had significant TWAS support, placing it in T3 while *SIRPB1* and *SIRPG* reached T4 (**Table S7**). The T3 single-nucleus eQTL evidence came from excitatory neurons, with additional support from bulk expression, splicing and protein abundance (**Figure S6g**). The shared variant evidence leaves both *SIRPA* and *SIRPB1* as candidates.

***HTRA1* (T2)** *HTRA1* encodes a protease that degrades tau fibrils in biochemical studies; loss-of-function variants cause cerebral small-vessel disease[113–115]. It had TWAS and MR support and eQTL evidence in bulk brain and astrocytes. In the ROSMAP oligodendrocyte meta-analysis, both *HTRA1* and nearby *PLEKHA1* had eQTL evidence (local false sign rates below 0.001). The two genes were implicated at two AD loci, but their strongest evidence differed by locus. At the first, all six variants with T5 evidence for *HTRA1* also had T1 evidence for *PLEKHA1*. At the second, ten of the eleven variants with T2 evidence for *HTRA1* had T6 evidence for *PLEKHA1*; none had T3 evidence for *PLEKHA1* (**Table S7**; **Figure S6h**).

**Loci with one gene meeting the tier criteria** *UHRF1BP1* reached T4 through bulk brain eQTL evidence at a locus with both AD–xQTL colocalization and credible set overlap. It encodes a Rab7 effector that localizes to late endocytic membranes and lysosomes[116]. *EGLN1* and *TSPAN33* reached T5 through colocalization with a microglial and a bulk brain eQTL, respectively. *EGLN1* encodes the oxygen sensor PHD2, whose deficiency reduces amyloid and dystrophic neurites in APP/PS1 mice[117–119]. *TSPAN33* regulates the trafficking of the $\alpha$-secretase ADAM10 and was nominated at a separate locus from *ADAM10* and *TSPAN14*, both T1 genes[120–122]. These nominations identify genes for follow-up even when support comes from a single molecular context (**Table S7**).

#### Supplementary Note 3. Regional chromatin and expression evidence at *APP* and *ZYX*

Regional chromatin-accessibility QTL (r-caQTL) describe genetic effects across chromatin locations. At *APP* and *ZYX*, we examined how these effects relate to gene expression in astrocytes and microglia, respectively (**Figure S9**).

**Astrocyte chromatin and expression evidence at *APP*** At *APP*, we examined common-variant regulation in astrocytes alongside its established role in amyloid-$\beta$ production and Mendelian AD[123,124]. Regional fine-mapping identified an astrocyte caQTL at rs466448, which also belonged to a 95% CS for astrocyte *APP* expression (**Figure S9a**).

**Microglial chromatin and expression evidence at *ZYX*** Prior myeloid enhancer and expression analyses implicated *ZYX* in AD[125]. Our analysis detected localized expression evidence in bulk anterior caudate and microglia and a microglial r-caQTL at rs11765305. Pairwise regional caQTL–AD colocalization placed the chromatin effect in an AD-associated interval (**Figure S9b**). The spatial caQTL profile identifies candidate chromatin locations for testing their relationship to *ZYX* expression; mediation of the AD association remains unresolved.

#### Supplementary Note 4. Protein regulation and lysosomal programs at *TMEM106B*

T185S replaces Thr with Ser at the +2 position of the N183 glycosylation motif[14]. This substitution could reduce glycosylation efficiency because oligosaccharyltransferase generally favors N-X-T over N-X-S sequons[42,126]. Phosphorylation at T185 has also been proposed to influence N183 glycosylation[52]. Prior studies linked *TMEM106B* N-glycosylation to late endosome and lysosome trafficking and T185S to altered protein stability and degradation[41,42]. In our FIML mediation analyses, two N183 glycopeptide phenotypes unadjusted for protein abundance showed nominally significant indirect effects in both glycopeptide-to-protein and protein-to-glycopeptide models. Results were similar when rs3173615 replaced the lead colocalized variant (**Supplementary Methods**).

The CLEAR gene *BCL2L1* and the AD gene *CTSB* shared a STRING interaction cluster and were both represented in the co-culture-derived neuronal programs (**Table S12**). *TFEB* was also among the astrocyte-responsive neuronal genes[51]. Lysosomal cathepsins, including *CTSB*, contribute to *TMEM106B* shedding and C-terminal processing[52,53]. C-terminal *TMEM106B* fragments spanning residues 120–254 can form fibrils[127]. The glycoproteome study also detected a genetic association with abundance of a peptide in this domain[14].

Experimental work showed that glycosylated C-terminal fragments can bind the inner nuclear membrane protein LAP1, impair nucleocytoplasmic transport and redistribute TDP-43 to the cytoplasm in neurons[128]. In 2,604 autopsy-confirmed AD cases, rs3173615 was selectively associated with TDP-43, but not Lewy body or vascular, co-pathology[129].

#### Supplementary Note 5. Rare-variant *Watershed* analysis

Rare variants have the potential to exert strong effects on molecular traits in specific individuals, but cannot be tested with conventional statistical models used for QTL mapping due to the small number of subjects carrying a specific rare variant. We used the Watershed model[75] to jointly model multi-omic outliers across RNA expression, splicing and protein expression as function of rare variant annotations. Variants with a posterior probability $> 0.5$ in at least one modality were considered to be functional rare variants. The variant catalog contained 124,113 rare variants, including 663 assigned to AD-associated genes curated by the ADSP Gene Verification Committee and 903 with support from two or more modalities. Posterior distributions are shown in Figure S12a,b, with bin counts and fractions in Table S16.

We also tested if absolute effect sizes in AD GWAS were larger in variants with posterior thresholds of 0.2, 0.5 and 0.7, for AD-associated genes and all genes. In the AD-associated gene comparison, variants impacting splcing and protein expression with posterior probability $> 0.7$ had significantly higher median absolute GWAS effect estimates than background variants (Figure S12c). The functional rare variant catalog is a resource for further AD-focused rare-variant analyses complementing the common-variant analyses in this study.

Methodology: Rare variants were annotated use Ensembl VEP (version 103) and CADD (version 1.6). Only rare variants within 1 Mb of a gene TSS were included in the analysis to limit the focus to cis-effects.

Outliers were identified for RNA expression and splicing from RNA-seq in the ROSMAP DLPFC, AC and PCC regions and for protein expression from the TMT proteomic data in the ROSMAP DLPFC region. Expression was normalized from read counts using log-transformed TPM, removing genes with less than 3 reads or where 20% of samples had TPM $< 10$. Splicing was quantified with the regtools and Leafcutter approach previously described and was filtered by first removing exon-exon junctions where no sample had at least 15 split reads, followed by reassignment of LeafCutter clusters due to this filtering and a final removal of exon-exon junctions in a LeafCutter cluster where more than 10% of samples had less than 3 reads summed across all exon-junctions in that cluster. No additional filtering was performed on the proteomic data.

RNA and protein expression were residualized for sample-specific covariates (batch, age, sex, PMI and RIN) while protecting clinical covariates (APOE genotype, Braak stage, CERAD, CDR and plaqueMean) using a linear model. The top 180 principal components (PCs) were also residualized from the both datasets except for PCs with at least 0.2 Pearson correlation with known covariates. Lastly we residualized all fine-mapped eQTL and pQTL variants. The number of principal components was chosen by maximizing the enrichment of outliers for nearby rare variants, using an outlier threshold of $|Z| > 3$. After adjusting these adjustments, the datasets were centered and scaled to get Z-scores for each expression value. Splicing outliers were instead called using the Dirichlet-multinomial model implemented by SPOT ([75]), which directly estimates outlier p-values but does not remove any covariates. In the RNA expression and splicing datasets where multiple brian regions were available, the median outlier p-value across regions was used.

The Watershed model was trained to predict the posterior probability of an outlier with the rare variant annotations and outlier p-values from the previous steps. A p-value cutoff of 0.0027, corresponding to $|Z| > 3$, was used to define an outlier, and the sign of the difference was used for RNA and protein outliers, while splicing uses an unsigned p-value. Variant-gene pairs with exactly 2 rows (N2 pairs were excluded from training for use in evaluation, and pairs with 3 or more rows were averaged to produce a single row for pair. The default Dirichlet prior ($C = 10$) and L2 penalty ($\lambda = 0.001$) were used with a $1x10^{-8}$ tolerance for convergence. N2 pair validation was used as an independent validation, with one of the pair used to predict the posterior probability which was compared to the actual posterior probability of the other member of the pair.

GWAS enrichment for functional rare variants used linear models to assess if normalized GWAS effect sizes were enriched in variants with at a specific posterior probability threshold in Watershed (see Online Methods). In addition to looking across all genes, variants were subsetted to those within the 1Mb of several AD-related gene sets: the GVC genes and the union of xQTL-nominated genes previously described in the study as well as rare-variant burden nominated genes from Gibbons et. al. (doi.org/10.1080/01677063.2025.2522643) and Holstege et al. (https://doi.org/10.1038/s41588-022-01208-7). Gibbons et. al. provided 45 different measures of AD risk burden per gene and the maxMLP annotation, the maximum $-\log_{10}$ p-value across all 45 measures, was used to rank genes by their risk burden. Holstege et. al. annotated genes based on LoF burden as well as REVEL scores for missense burden at cutoffs of 25, 50 and 75, and all 4 ranking metrics were tested. As these methods did not provide a defined cutoff for their scores, models were fitted for the top 100 to 1000 genes in increments of 100, and a cutoff of the top 500 was chosen for the 5 ranking metrics across the two studies. Figure S12c shows this enrichment for the top 500 genes ranked by the Gibbons MLP metric.

### Supplementary Note 6. Consortium author list and funding


**Collaborations and institutional support** We acknowledge collaborations with ADSP, the Accelerating Medicines Partnership for Alzheimer’s Disease (AMP-AD) and the NIH Center for Alzheimer’s and Related Dementias (CARD) that supported the xQTL project.

**Cohort and data-generation funding** See the “ROSMAP” subsection of the main Acknowledgements for cohort and data-generation support.
MSBB data were supported by R01AG046170, RF1AG054014, RF1AG057440 and R01AG057907, with brain tissue collection and characterization supported by HHSN271201300031C.


#### Full FunGen-AD consortium membership


**Principal investigators** Ryan Corces (University of California, San Francisco); Carlos Cruchaga (Washington University in St. Louis); Philip De Jager (Columbia University); Alison Goate (Icahn School of Medicine at Mount Sinai); Oscar Harari (Ohio State University); Richard Mayeux (Columbia University); Joshua Shulman (Baylor College of Medicine); Sally Temple (Neural Stem Cell Institute); Jeffery Vance (University of Miami); Gao Wang (Columbia University); Xiaoling Zhang (Boston University).

**xQTL Working Group** Lead principal investigators are Gao Wang and Philip De Jager (Columbia University). [†] denotes a working-group principal investigator.

**Baylor College of Medicine** Stephen S. Yi, Hufeng Zhou, Nidhi Sahni.

**Boston University** Jenny Anak Empawi, Francis Grenn, Mintao Lin, Oluwatosin Olayinka, Alexandre Pelletier, Julia TCW[†], Pengjiao Wang.

**Case Western Reserve University** William Bush[†], Makaela Mews.

**Clemson University** Chunming Liu, Fabio Morgante[†].

**Colorado State University** Tianying Wang[†], Roulan Jiang.

**Columbia University** Xuewei Cao, Xuanhe Chen, Yanghyeon Cho, Natacha Comandante-Lou, Rui Dong, Ru Feng, Masashi Fujita, Caghan Kizil[†], Hans Klein[†], Ruixi Li, Yining Li, Anjing Liu, Yiyi Ma[†], Alexander McCreight, Min Qiao, Badri Vardarajan[†], Anqi Wang, Junhao Wen[†], Lu Zeng, Sheema Sameen.

**Icahn School of Medicine at Mount Sinai** Edoardo Marcora[†], Alan E. Renton[†], Shrishtee Kandoi, Hao Sun, Haochen Sun, Towfique Raj[†], Minghui Wang[†].

**Memorial Sloan Kettering Cancer Center** Kushal K. Dey[†], Tabassum Fabiha, Hanbyul Lee, Haoxuan Zhang, Louis Jinrui Liu.

**National University of Singapore** Shuyi Jin, Boxiang Liu[†], Zhi Yang Tan, Chi Tian, Yihan Tong, Wenjing Wang, Chang Xu, Yuntian Zhang.

**Nanyang Technological University** Donald Sim, Xavier Roca.

**New York Genome Center** David Knowles[†], Chirag Lakhani.

**Oslo University Hospital** William Denault[†].

**Rush University** David Bennett[†], Jose Farfel[†].

**Stanford University** Stephen Montgomery[†], Daniel Nachun, Esther A. Robb.

**University of Chicago** Carlos F. Buen Abad Najar, Peter Carbonetto[†], Yang I. Li[†], Xuanyao Liu[†], Zining Qi, Sheng Qian, Yunqi Yang, Matthew Stephens[†].

**University of Miami** Anthony J. Griswold[†].

**University of Pennsylvania** Jeffery Cifello, Travyse Edwards, Pavel Kuksa[†], Yuk Yee Leung[†], Li-San Wang[†].

**Washington University in St. Louis** Jurgis Kuliesius, Chengran Yang, Ricardo D’Oliveira Albanus.

### Supplementary Methods

#### Calibration of single-trait *cis*-xQTL fine-mapping

Calibration used ROSMAP bulk and single-nucleus expression and protein abundance datasets. In each permutation round, we permuted molecular phenotypes across individuals and reran genome-wide fine-mapping over the complete TAD-informed search regions. Null discoveries used the same 95% CS coverage and purity $> 0.8$ as the observed discoveries. Within each dataset and permutation round, we summed detectable CS counts across genes and regions and divided this total by the corresponding genome-wide CS count in the unpermuted data to estimate empirical FDR. We performed ten permutation rounds and reported the mean of the ten FDR estimates.

To compare candidate variant and QTL counts, we counted significant marginal variant–gene association records, variant records within 95% CSs and distinct CSs separately in each context. Per-context counts are shown in **Figure 2c** and **Figure S1a**. To estimate fold reductions, we restricted marginal associations to genes tested by fine-mapping in the same context. We divided the matched marginal count by the CS variant-record count or the CS count and took the median of each ratio across 27 contexts (**Extended Data Figure 1d**). Records were distinguished by gene, context and CS membership.

We summarized CS sizes at 95% coverage and compared total CS counts at 95% and 70% coverage in a sensitivity analysis (**Figure S1b**). For each 95% CS, we measured the absolute distance from its highest-PIP variant to the gene’s strand-resolved Ensembl v103 transcription start site, excluding unmatched genes (**Figure 2b**). These distances used the transcription start site as the reference position; the gene-body-based search windows are defined in **Methods**.

#### Dataset selection and calibration for *trans*-xQTL

We focused on ROSMAP, which had sufficient sample sizes for *trans*-xQTL mapping and matched expression, protein, glycoprotein and metabolite measurements. The *TransMap* colocalization analyses included individual-gene expression and co-regulation program scores in three bulk brain regions and six cell types, as well as the three biomarker modalities[16]. In the companion study, genotype-label permutations gave FDR estimates of 4.8–9.2% in bulk tissue and 7.7–14.9% across cell types for single-phenotype fine-mapping, compared with 0.4–1.34% for genome-wide distal colocalization under two permutation schemes. We therefore used colocalization results as discovery evidence and used genome-wide fine-mapping PIPs as continuous annotations.

#### Single-trait-informed prior for multi-gene fine-mapping

For $G$ genes analyzed jointly, each single effect had an effect vector $\boldsymbol{b} \in \mathbb{R}^G$ with a covariance mixture prior,

$$p(\boldsymbol{b}) = \sum_{k=1}^{K} \pi_k \mathcal{N}_G(\boldsymbol{b}; \mathbf{0}, U_k), \qquad \pi_k \geq 0, \quad \sum_{k=1}^{K} \pi_k = 1.$$

Each $U_k$ specified an effect-sharing pattern across genes. The canonical patterns included gene-specific effects and shared effects with varying correlation,

$$U_g^{\text{single}} = \boldsymbol{e}_g \boldsymbol{e}_g^\top, \qquad U_\rho^{\text{shared}} = (1 - \rho) I_G + \rho \mathbf{1}_G \mathbf{1}_G^\top, \qquad \rho \in \{0, 0.25, 0.5, 0.75, 1\},$$

where $\boldsymbol{e}_g$ is the unit vector for gene $g$, $I_G$ is the identity matrix and $\mathbf{1}_G$ is the vector of ones. These covariance matrices are positive semidefinite by construction, including the rank-one patterns for gene-specific and perfectly shared effects[29].

The regional prior also included patterns informed by single-trait candidate sets. For gene $g$, let $C_g^{(0.50)}$ denote a 50% credible set from its preceding single-trait fit. Pairwise comparisons of these sets nominated gene-sharing patterns for the regional covariance prior. Mixture-weight estimation optimized $\pi_k$ for the specified covariance components with *mixsqp*[85]. The 50% candidate sets affected prior construction and initialization; the multi-gene fit produced 95% CSs over its analyzed variants.

#### Multi-context CS support and gene-level sharing

For the CS–CoS comparison (**Figure 3b**), we identified each multi-context CS by its gene, CS label and reported context configuration. We compared all member variants of each 95% CS with members of confident CoSs spanning at least two molecular traits in the ROSMAP and MSBB analyses, matching variant and Ensembl gene identifiers. A match involving any CS member supplied support; multiple variant or CoS matches counted once for that CS. The supporting CoS could have a different trait configuration from the CS. In each context, the denominator comprised unique CSs assigned to that context and the numerator comprised those CSs with at least one supporting CoS. A CS assigned to several contexts contributed once to each context, so context-specific counts were not independent.

For a context pair $(X, Y)$, the informative gene set comprised genes with an identical marginally significant variant in both contexts and at least one multi-context CS active in $X$ or $Y$. For each informative gene, we counted shared single effects ($n_S$), single effects active only in $X$ ($n_X$), and single effects active only in $Y$ ($n_Y$). Single effects active in neither context were excluded from these pair-specific counts. The fraction without a shared single effect was the number of informative genes with $n_S = 0$, divided by the total informative gene count. This included genes with separate single effects in the two contexts and genes with an effect detected in only one context.

The category plot in **Figure 3f** used a narrower denominator, excluding fully shared genes with $n_S > 0$ and $n_X = n_Y = 0$. Its four categories comprised a shared single effect plus context-specific effects in one context, a shared single effect plus context-specific effects in both contexts, separate single effects in both contexts, and single effects detected in only one context. Shared and context-specific designations referred to single-effect activity. The displayed primary and secondary labels denoted shared and context-specific single effects, respectively. The comparison used DLPFC protein abundance, monocyte expression, bulk expression in AC, DLPFC and PCC, and expression in six single-nucleus cell types from CUIMC1. Context pairs without informative genes were omitted.

#### Gene–metabolite colocalization summaries

For stand-alone ROSMAP DLPFC protein and adjusted or unadjusted glycoprotein outcomes, the metabolite colocalization summary included outcomes when a CoS member variant–phenotype pair was present in the corresponding xQTL results or had nominal association $P < 10^{-4}$. Glycoprotein matching used peptide–glycan identifiers, expanding gene-only outcomes to their mapped identifiers. KEGG pathway displays showed $-\log_{10}(q)$ for pathways with reported $q < 0.05$ (**Figure S3a,b**).

#### Aggregation of functional overlap enrichment

For each input variant set, EOO was averaged over 22 leave-one-chromosome-out estimates. Let $e_{(-c)}$ be the estimate omitting chromosome $c$ and $\bar{e}$ their mean. The jackknife standard error was

$$\text{SE}(\bar{e}) = \left[\frac{21}{22}\sum_{c=1}^{22}(e_{(-c)} - \bar{e})^2\right]^{1/2}.$$

A two-sided normal test of $\text{EOO} = 1$ used $z = (\bar{e} - 1)/\,\text{SE}(\bar{e})$. Heatmap comparisons used annotation tracks and datasets available for both methods (**Figure 2d**). Within this common pool, tracks with unadjusted enrichment $P < 0.05$ were selected separately for each method. Each category–dataset value was the mean finite $\log_2$ EOO across its selected tracks. For each category–dataset pair, the credible set-to-marginal EOO ratio was $2^{\bar{\ell}_{\text{CS}} - \bar{\ell}_{\text{marginal}}}$, where $\bar{\ell}$ denotes the category mean on the $\log_2$ scale. Reported medians and maxima summarized these ratios across datasets within each category. The multi-gene analysis used the same overlap statistic for enhancer and promoter-enhancer contact annotations (**Figure S2d**).

#### Heritability comparison and cross-trait summaries

The extended per-trait heatmaps displayed 94 traits across 18 matched molecular contexts, excluding the Chia dementia and FTD GWAS from display (**Figure S2a,b**). Asterisks marked positive coefficients with unadjusted $|z|$ exceeding 1.96, 3.3 and 4.4 for one, two and three asterisks, respectively. For **Figure S2c**, we combined $\tau^*$ estimates within bulk eQTL, cell-type eQTL and pQTL groups, and across all contexts, using seven AD GWAS, seven blood or immune GWAS, and their union. DerSimonian–Laird random-effects meta-analysis used weights $w_i = 1/(s_i^2 + \widehat{\sigma}_b^2)$ for each annotation–trait estimate, where $s_i$ was its standard error and $\widehat{\sigma}_b^2$ the estimated between-estimate variance[90]. Only finite estimates with finite positive standard errors contributed. These descriptive summaries did not model correlations among estimates. The adjacent fold labels gave the median posterior-to-marginal $\tau^*$ ratio within each group, using matched annotation–trait pairs with finite positive estimates for both annotations.

Per-trait enrichment used the LDSC overlap calculation[32]. For annotation $C$, let $a_C(j)$ be the posterior annotation value at SNP $j$ and $\widehat{h}_{jt}^2$ its fitted contribution to heritability of trait $t$, summed over $M$ common reference SNPs. The weighted enrichment was

$$E_{Ct} = \frac{\sum_j a_C(j)\widehat{h}_{jt}^2 / \sum_j \widehat{h}_{jt}^2}{\sum_j a_C(j)/M}.$$

This compared the annotation-weighted mean per-SNP heritability with the genome-wide mean. For continuous PIP or VCP annotations, it was a descriptive weighted summary, not the heritability fraction of a binary SNP set. Conditional standardized coefficients $\tau^*$ measured the additional contribution of an annotation after adjustment for the other modeled annotations (**Figure 3d**).

#### Evaluation in a larger AD GWAS

We evaluated suggestive associations ($5 \times 10^{-8} < P < 10^{-5}$) in the 2022 AD GWAS by Bellenguez et al.[6] using the larger EADB meta-analysis[25]. Candidate loci containing a genome-wide significant variant in any GWAS used for locus identification were excluded. Each remaining locus was represented by the *cis*-xQTL variant with the smallest $P$ value in the 2022 GWAS, restricted to the suggestive range and variants present in EADB. Loci less than 1 Mb apart were merged (47 loci). We selected 114 control leads in the same $P$-value range, at least 1 Mb apart and more than 1 Mb from candidate loci and previously genome-wide significant variants.

Controls were weighted within joint MAF bins (0–0.5, width 0.1) and original $-\log_{10} P$ bins (width 0.5) to match the distribution of prioritized loci. Only bins containing both groups contributed, covering 33 of the 47 prioritized loci. The weighted control rate was the mean of the bin-specific control success rates, weighted by the prioritized-locus counts. Success was $P < 5 \times 10^{-8}$ in EADB; enrichment was the prioritized-locus success rate divided by the weighted control rate. A two-sided Fisher’s exact test used the unmatched counts.

Bootstrap 95% percentile intervals used 5,000 resamples of each group, repeating bin matching in each resample. Ratios were infinite when only prioritized loci showed successes and undefined when neither group did; undefined ratios were excluded. The main comparison and sensitivity analyses are reported in **Table S6**.

#### Compilation of Alzheimer’s disease candidate gene lists

We compiled AD candidate genes from three resources with different evidence types: the ADSP Gene Verification Committee (GVC) catalog[27], colocalization of single-nucleus *cis*-eQTL with AD GWAS (SingleBrain)[2] and single-nucleus TWAS (snTWAS)[9]. We used the significance criteria and primary results of the original authors. Genes are reported by the symbols of each source, composite locus names (“A / B”) were split, and a gene may appear in more than one resource.

**GVC.** We used the TopGenes list downloaded on 28 October 2026 (https://adsp.niagads.org/gvc-top-hits-list/), which contains 423 locus $\times$ study $\times$ phenotype $\times$ population evaluations, each assigned one of seven evidence tiers. Each evaluation was assigned to the genes named in its reported locus only, not to the other genes of its grouped locus. Genes with best tier 1 or 2 (high confidence) formed `gvc_topgenes_2026_high_tier1-2` (135 genes), and genes with best tiers 3 to 7 formed `gvc_topgenes_2026_low_tier3-7` (125 genes). Composite reported-locus names and outdated symbols were split or updated to current HGNC symbols. The 260 symbols mapped to 249 Ensembl genes (131 high confidence, 118 low confidence); symbols that are region or family names or have no Ensembl entry, such as *HLA*, *MS4A* and *IGH*, were not mapped.

**SingleBrain.** Gene nominations were taken from Supplementary Tables 11 and 13 of SingleBrain, which include colocalization results for four AD GWAS and SAIGE-QTL results from ROSMAP. Gene $\times$ cell-type pairs with PP4 $> 0.8$ were included, excluding the external MiGA dataset. The combined list comprised 138 genes, with MR support for 47 genes, as reported in Figure 4a of the original publication. The other 91 genes had colocalization evidence without reported MR support, including 24 detected only with SAIGE-QTL in 397 ROSMAP participants.

**snTWAS.** AD associations at FDR $\leq 0.05$ were obtained from the released summary statistics (32 cellular populations, the 2022 AD GWAS by Bellenguez et al.[6]), giving 1,368 gene $\times$ cell-population associations involving 410 genes. Genes with $P \leq 0.05/m_c$ in at least one cellular population $c$, where $m_c$ is the number of genes tested in $c$, formed `sntwas_roussos_bonferroni` (158 genes); the remaining 252 formed `sntwas_roussos_FDR_only`.

#### Pathway enrichment analysis of gene lists

We tested GO Biological Process overrepresentation for the cumulative tier lists and the resource lists (GVC catalog, GVC high-confidence genes, SingleBrain, snTWAS Bonferroni genes and all snTWAS genes) with `enrichGO` of clusterProfiler[91], using Ensembl identifiers in `org.Hs.eg.db`, the annotated genome as background, Benjamini–Hochberg adjusted $P < 0.05$ and $q < 0.2$. KEGG overrepresentation used `enrichKEGG` with the Entrez mappings of the genes and human pathways (adjusted $P < 0.05$). Lists with fewer than five genes were not tested, and correction was applied separately within each list and annotation collection.

We used AD pathways implicated by GWAS gene-set analyses and mechanistic studies to define six categories. GWAS evidence implicated amyloid and APP processing, lipid and cholesterol metabolism[6,7,23,24], immune response[6,7,23], and microglia, phagocytosis and endocytosis[6]. We included complement because complement activation mediates microglial synapse loss in AD mouse models[130,131]. The endocytosis, lysosome and autophagy category combines endocytosis[6] with lysosome- and autophagy-related terms, because endocytic and autophagic cargo is degraded in the lysosome, and autophagy–lysosomal dysfunction occurs in neurodegenerative disease including AD[132]. We assigned significant GO terms to categories by keywords in the term name, with a term assigned to the first matching category. We kept GO terms that were significant in at least two of four gene-list sources (tier genes, GVC, SingleBrain and snTWAS) and contained at least three genes from a list. We counted the nested tier lists as one source, retained one term per gene set and kept up to six terms per category. We excluded terms with immunoglobulin or humoral in their names and the term TNF superfamily cytokine production (**Figure S6a**). For each term and gene list, we estimated the $\log_2$ odds ratio against the annotated genome using a 0.5 continuity correction and reported a Wald 95% confidence interval. Because the terms were selected for being shared across sources, counts of significant terms are conditional on this selection.

The network used human STRING 11.5 associations with a minimum combined score of 400[92]. Gene symbols were mapped to STRING identifiers, excluding unmapped genes. Self-loops and duplicate undirected edges were removed. For each individual or cumulative tier list, we divided the number of STRING edges within the gene set by the mean for 2,000 random gene sets from AD loci matched on the number of STRING connections per gene (**Figure S6e**). The network displayed connected genes from the locus-to-gene table, colored by evidence tier (**Figure S7**).

For *TMEM106B*, we examined connections between a published CLEAR gene list[50] and T1–T5 AD genes using 1,088 protein interaction clusters assembled from BioPlex, CORUM, HIPPIE and STRING[93]. Genes were matched by Ensembl identifier. Different CLEAR and AD genes sharing a cluster within the same source database were recorded as network connections. Duplicate records for the same gene pair, cluster and source were removed. Gene pairs, source clusters and neuronal program memberships are listed in **Table S12**.

We tested overlap enrichment of *TMEM106B*-associated neuronal program genes with CLEAR, prioritized AD and co-culture gene sets using one-sided Fisher exact tests (**Figure 6b**). All gene sets were restricted to a common genome-wide protein-coding gene background. Fold enrichment was the observed overlap divided by the overlap expected from the two gene-set sizes and background size. Benjamini–Hochberg correction included all gene-set comparisons tested within each enrichment analysis, including those not displayed.

#### Mediation models

Parallel-mediator analyses extended the single-mediator SEM defined in **Methods**. For mediators $M_k$, we fitted

$$M_k = \alpha_k + a_k X + \boldsymbol{c}_k^\top \boldsymbol{W}_k + \epsilon_k, \qquad Y = \alpha_Y + \sum_k b_k M_k + c' X + \boldsymbol{c}_Y^\top \boldsymbol{W}_Y + \epsilon_Y.$$

Errors had zero conditional means, and residual covariances between mediators were estimated. Under the recursive-model assumptions, each indirect effect was $a_k b_k$, the total indirect effect $\sum_k a_k b_k$, and the total effect $c' + \sum_k a_k b_k$. Causal interpretation additionally requires consistency, positivity and conditional exchangeability, including absence of exposure-induced mediator–outcome confounding.

Individuals were matched across assays by identifier. Full-information maximum likelihood (FIML) treated exogenous variables as random, and indirect-effect uncertainty used the fitted parameter covariance. The plotted 95% confidence intervals used the delta method for indirect effects and Wald intervals for direct and total effects.

The *TMEM106B* glycosylation analysis used C-allele dosage at chr7:12228456 (CTTAA/C, GRCh38), the top variant of the AD-colocalized set, whose dosage correlated with rs3173615 (T185S) at $r = 0.994$. For each of three N183 glycopeptides (gp_8489, gp_8490, gp_8491), we fitted mediation models pairing glycopeptide abundance with protein abundance in both directions. We analyzed each glycopeptide both unadjusted and adjusted for matched protein abundance[14]. Glycopeptide equations included sex, age at death, study membership and square-root-transformed amyloid and tangle burden; protein equations included sex, age at death and postmortem interval.

Splicing-to-protein models used G-allele dosage at chr7:12244247 (C/G, GRCh38) and fitted anterior caudate splicing with protein abundance in both mediation directions, with sex, age at death and postmortem interval in both equations.

The TDP-43 models used CT-allele dosage at chr7:12234787 (C/CT, GRCh38), with the six-region dystrophic-neurite measure as a continuous outcome. Its equation included sex, education and age at death. Molecular mediators used the covariates above, except that the glycopeptide equation omitted amyloid and tangle burden; the PCC expression equation additionally included study membership. Phenotypes, tested variants, covariates and mediation estimates are reported in **Table S11**.

Protein-to-program models used C-allele dosage at chr7:12229042 (A/C, GRCh38). The CLEAR phenotype was the first whitening principal component (WPC1) of TFEB/CLEAR gene expression in ROSMAP excitatory neurons, constructed with *TransMap*[16,50]. Astrocyte co-culture neuronal programs (50) and excitatory-neuron trans programs (242) were scored by the same approach, and each program score was standardized to unit variance. Program phenotypes were residualized for sex, age at death, postmortem interval and 15 genotype PCs before mediation. Protein abundance was residualized for sex, age at death, postmortem interval and 16 genotype PCs. SEMs were fitted to the residualized molecular phenotypes without additional covariates.

Cell-fraction checks used C-allele dosage at chr7:12228456 (CTTAA/C, GRCh38) and fitted allele dosage, cell fraction and excitatory-neuron program expression in both mediation orders. Cell fractions were the proportions of annotated ROSMAP nuclei assigned to each subtype[8]. Cell fractions were residualized for sex, age at death, postmortem interval and 15 genotype PCs using records complete for fraction and covariates. Residuals remained missing for records lacking these measurements; program traits had already been adjusted for covariates. We analyzed these residuals with the FIML models described above (**Extended Data Figure 3b**).

We assessed the sensitivity of FIML mediation estimates using an individual-level bootstrap (1,000 replicates, with an FIML refit in each replicate) and Bayesian SEM (*blavaan*; four chains, each with 1,000 warm-up and 2,000 sampling iterations; two chains, each with 500 warm-up and 1,000 sampling iterations, for the program and cell-fraction analyses). For a missing-not-at-random tipping-point analysis, we generated 40 imputations from a multivariate normal model with bootstrap EM, shifted imputed mediator and outcome values by up to $\pm 2$ SD, and pooled indirect effects with Rubin’s rules.

Bootstrap, Bayesian and unshifted imputation estimates were similar to the FIML estimates. Some effects near the nominal significance threshold, including those for co-culture and *trans* programs, were sensitive to departures from missing at random. We report FIML estimates in the main results and the sensitivity comparisons in **Table S11**.

#### Neuronal program inputs at the *TMEM106B* locus

The input gene sets were co-expression modules identified from pseudobulk expression in ROSMAP excitatory neurons[16], a published HEK293-derived TFEB/CLEAR network[50], and astrocyte-responsive neuronal genes. The latter were genes differentially expressed between co-cultured and mono-cultured neurons at FDR $< 1$% in a published neuron-astrocyte co-culture transcriptomic dataset[51].

We excluded genes on chromosome 7 and used *TransMap* to estimate the activity of each remaining gene set in ROSMAP excitatory neurons. We adjusted the program scores for sex, age at death, postmortem interval and 15 genotype PCs before colocalization and mediation analyses.

#### *APOE*-region xQTL-constrained kriging test

We extracted 95% single-context CSs, multi-context CoSs and unconstrained colocalization sets from the *APOE* TAD-informed region, chr19:41840000–47960000 (GRCh38). Unconstrained sets supplied additional molecular candidates. Downstream LD and GWAS comparisons used chr19:42346101–46842901. Candidate sets are listed in **Table S14**.

The test-set collection comprised 415 sets, 5,096 unique variants, 1,455 molecular outcomes and 160 genes. The median set contained four variants (range 1–273) and two molecular outcomes (range 1–58). eQTL evidence occurred in 303 sets with 1,016 outcomes and 135 genes; sQTL evidence in 124 sets with 384 outcomes and 63 genes; pQTL evidence in 45 sets with 47 outcomes and 34 genes; and glycoQTL evidence in eight sets with eight outcomes and five genes (**Table S14**). These categories could overlap.

For each molecularly specified candidate set $S$, $C$ comprises the remaining harmonized variants with observed GWAS statistics in the analysis window. The entire set $S$ is held out, and each $i \in S$ is tested separately using the same conditioning variants. Let $z$ denote marginal GWAS score statistics, $R$ their population LD correlation matrix and $\theta$ joint genetic effects on the score scale.

We use the Gaussian score approximation $z \sim \mathcal{N}(R\theta, R)$. For centered standardized genotypes $X$ with $X^{\mathsf{T}}X = nR$, the Gaussian linear model $y = X\beta + \varepsilon$, $\varepsilon \sim \mathcal{N}(0, \sigma^2 I)$, gives $z = X^{\mathsf{T}}y/(\sigma\sqrt{n})$ and $\theta = \sqrt{n}\,\beta/\sigma$.

Summary-statistic conditional regression[96] gives the prediction, residual variance and standardized residual for variant $i$,

$$\widehat{z}_i = R_{i,C}R_{C,C}^{+}z_C, \qquad v_i = R_{ii} - R_{i,C}R_{C,C}^{+}R_{C,i}, \qquad t_i = \frac{z_i - \widehat{z}_i}{\sqrt{v_i}},$$

where $+$ denotes the Moore–Penrose inverse and $v_i > 0$. The prediction is the Gaussian regression used for summary-statistic imputation[133], with the residual standardized by its conditional standard deviation.

Define $A = R_{S,C}R_{C,C}^{+}$ and $V = R_{S,S} - AR_{C,S}$. Positive semidefiniteness gives $AR_{C,C} = R_{S,C}$, so

$$e_S = z_S - Az_C \sim \mathcal{N}(V\theta_S, V), \qquad t_i \sim \mathcal{N}\left(\frac{(V\theta_S)_i}{\sqrt{V_{ii}}}, 1\right).$$

The contribution of arbitrary effects at conditioning variants cancels from the residual mean. For each variant, $H_{0,i}\colon (V\theta_S)_i = 0$ is tested with the two-sided probability $P_i = 2\Phi(-|t_i|)$, where $\Phi$ is the standard normal distribution function. A set with $\theta_S = 0$ satisfies every per-variant null. For a multi-variant set, residual association at one candidate can reflect effects of other variants held out with it.

The score-scale conditional association coefficient is $b_{i|C} = (V\theta_S)_i/v_i$. Its estimate and standard error are

$$\widehat{b}_{i|C} = \frac{z_i - \widehat{z}_i}{v_i}, \qquad \text{se}(\widehat{b}_{i|C}) = \frac{1}{\sqrt{v_i}}, \qquad t_i = \frac{\widehat{b}_{i|C}}{\text{se}(\widehat{b}_{i|C})}.$$

This is the conditional-regression calculation for a fixed conditioning list[96]. When $S$ contains one variant, $b_{i|C} = \theta_i$. Molecular evidence specifies the candidates held out from this regression.

Calibration assumes allele-aligned scores, an LD covariance representing those scores and candidate selection independent of GWAS score noise. All represented regional variants outside $S$ supply the conditioning model. If variants $D$ are omitted, their residual contribution must satisfy $(R_{S,D} - AR_{C,D})\theta_D = 0$. Score vectors must lie in the supported covariance subspace of $R$, satisfying its exact linear dependencies. Variants with $v_i = 0$ are untestable and have unavailable $P$ values. Truncating directions with positive covariance eigenvalues requires separate calibration.

We reported the nominal two-sided $P_i$ for each candidate. For CS reporting, a set containing $m$ prespecified candidate variants was reported when $P_S = \min\{1, m \min_{i \in S} P_i\} < 0.05$. Under the whole-set residual null $V\theta_S = 0$, the Bonferroni bound gives $\Pr(P_S < 0.05) \leq \sum_{i \in S} \Pr(P_i < 0.05/m) \leq 0.05$, allowing arbitrary dependence among candidates. This controls the false-call probability for each null set. All candidate variants contributed to $m$. When any candidate had $v_i = 0$, the set-level $P$ value and significance status were recorded as unavailable.

#### Simulation design for the xQTL-constrained kriging test

We fixed twelve nonoverlapping 2-Mb chr22 regions and sampled 1,500 biallelic variants uniformly without replacement from each region at minor allele frequency $\geq 0.025$. Complete regional correlation matrices from the ADSP sketch defined the true LD, $R_0$. Study scores followed $z \sim \mathcal{N}(R_0\theta, R_0)$. We fixed two disjoint candidate sets near the 25th and 50th percentiles of the ordered variant list. Each set included up to three LD blocks, defined here as groups of variants in perfect LD. Within each set, representatives of these blocks had pairwise absolute correlation $> 0.8$. The second set contained three variants and carried the within-set effects; the first had $\theta_S = 0$. Exact LD duplicates were represented computationally and expanded to retain all 1,500 physical variants. Each test held out its entire candidate set and conditioned on all represented variants outside it.

One, two or three strong outside effects occurred near the 40th, 60th and 75th percentiles, with score-scale coefficients $a$, $(a, -0.65a)$ or $(a, -0.65a, 0.4a)$ for $a \in \{100, 400\}$. Three weaker outside effects near the 10th, 85th and 95th percentiles had coefficients $(3, -5, 3)$. The set containing causal variants had one, two or three nonzero effects with equal or alternating signs, giving five effect directions. Each direction was scaled to conditional noncentrality $\lambda_S = \theta_S^{\mathsf{T}} V \theta_S \in \{10, 15, 20, 25, 30, 35, 40\}$. Under the linear model above, $\lambda_S = nh^2_{\text{cond}}/(1 - h^2_{\text{cond}})$, where $h^2_{\text{cond}} = g_{\text{cond}}/(g_{\text{cond}} + \sigma^2)$ and $g_{\text{cond}} = \beta_S^{\mathsf{T}} V \beta_S$ is genetic variance after projection on conditioning variants. Each strength included all 30 combinations of outside effects and within-set effect directions, giving 210 configurations per region.

Candidate sets, coefficients, reporting rules and random seeds were fixed before generating 500 independent Gaussian score draws per region. Within each region, all configurations used the same Gaussian noise, with configuration-specific signal means. Power was the frequency of reporting the set containing causal variants under the rule above. Type I error was the frequency of reporting the separate set with no causal variants in the same simulations. At each noncentrality parameter, we averaged the reporting indicators across regions and configurations within each replicate, then calculated the mean and Monte Carlo standard error across the 500 replicates. Approximate 95% Monte Carlo intervals were clipped to $[0, 1]$ (**Figure S14**).

#### *APOE*-region mediation analysis

We used the single-mediator and parallel-mediator SEMs described above (**Mediation models**) to test molecular mediation of ROSMAP endophenotypes. Analyses related *APOC1* and *BLOC1S3* expression to age at first AD diagnosis, *APOE*-region gene expression to CAA and TDP-43 pathology, and astrocyte *ARHGAP35* expression to tangle burden. Variants, molecular traits, contexts, covariates, measured sample counts and mediation estimates are listed in **Table S13**.

Expression equations included sex and postmortem interval, with study membership added for bulk expression. We included age at death in the expression equation for pathology analyses and omitted it in the refitted onset-age models. Outcome equations included sex, education and haplotype dosages as described in **Methods**, with age at death added for pathological outcomes. CAA and TDP-43 scores were fitted as continuous outcomes, and tangle burden was square-root-transformed. **Figure 6d** shows the single-mediator model for rs12721056 and AC *APOC1* expression with $\varepsilon4$ adjustment in the outcome equation.

We used rs429358 C-allele dosage to test mediation through *APOE* expression in six cell types across three ROSMAP single-nucleus RNA-seq datasets and *APOE* protein abundance in DLPFC. Outcome-specific sample counts are given in **Table S13**.

#### Neuropathology association sources and locus-specific analyses

ROSMAP pathology GWAS summary statistics were obtained from collaborators, with related pathology analyses previously described[134]. Neuropathological endophenotype (NPE) GWAS summary statistics were obtained from NIAGADS NG00175.v1. NPE phenotype definitions, cohort models, and meta-analysis followed the source study[64]. Multiple records for one variant were counted once in each resource–trait correction family.

For association analyses at *TMEM106B* and *APOE*, we tested every variant in the selected sets in 1,113 ROSMAP donors with whole-genome sequencing, matched covariates and neuropathology. The selected sets contained 48 variants from the AD-colocalized *TMEM106B* set and 216 variants from the 19 *APOE*-region xQTL-derived sets. Allele dosage was tested against 20 continuous or ordinal outcomes by linear regression and against two diagnostic contrasts (MCI or AD versus no cognitive impairment) by logistic regression. Amyloid, tangle, neuritic plaque and neurofibrillary tangle burdens were square-root-transformed, and cognitive decline was represented by a longitudinal slope. Models included sex and education, with age at death for postmortem outcomes and the diagnostic contrasts, and age at last visit for last-visit cognitive measures; age-at-onset, age-at-death and cognitive-slope models used sex and education only. *APOE* models additionally adjusted for both $\varepsilon4$ and $\varepsilon2$ dosages derived from *APOE* genotype, with $\varepsilon4$-only adjustment evaluated separately.

Complete-case sample sizes for the reported associations ranged from 915 to 1,113 at *TMEM106B* and from 386 (age at AD onset) to 1,060 (tangle burden) at *APOE*. At *TMEM106B*, $P$ values were Bonferroni-corrected across the 48 variants within each outcome, with Benjamini–Hochberg values also reported. At *APOE*, each variant–outcome $P$ value was Bonferroni-corrected for the 19 candidate sets, and a set was called associated when any of its variants reached $P_{\text{adj}} < 0.05$. With $\varepsilon4$ and $\varepsilon2$ adjustment, 3 of 19 sets were associated (sets 27, 31 and 57); with $\varepsilon4$ adjustment alone, set 26 was also associated.

### Supplementary figures

**a**

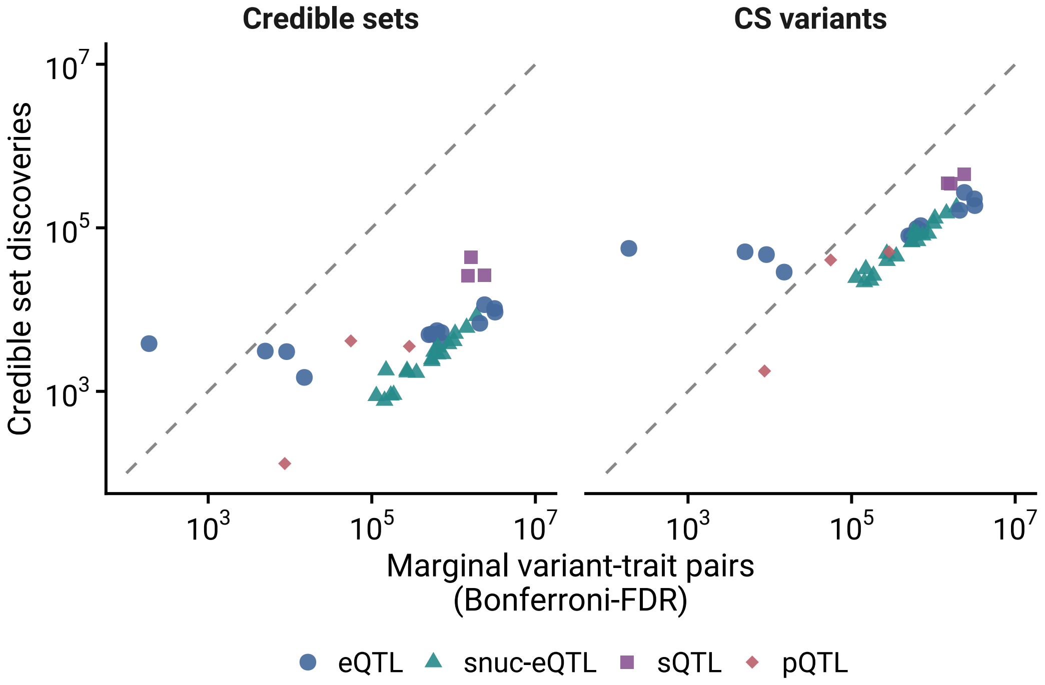


**b**

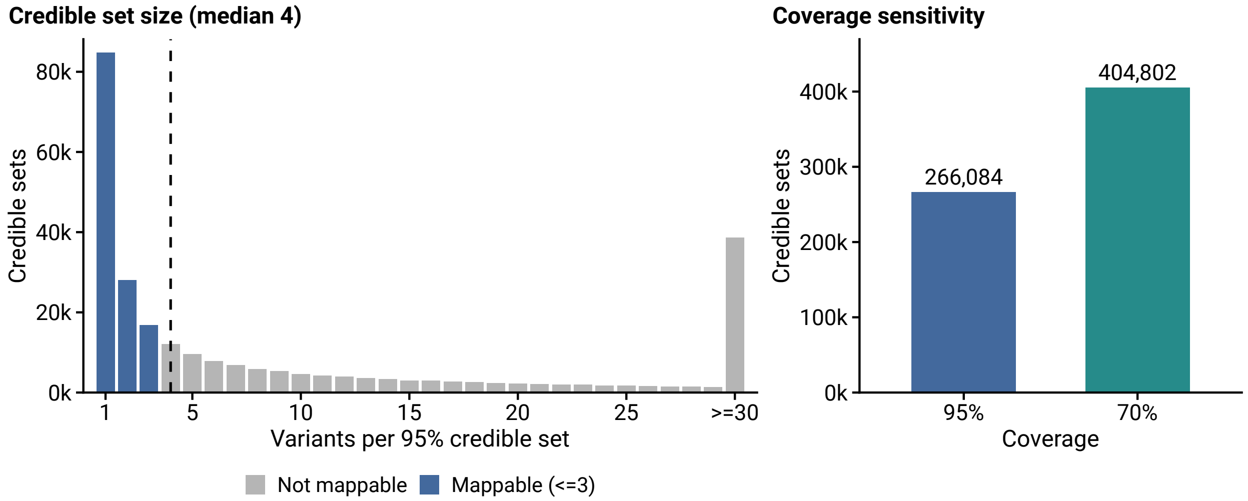


**Figure S1: Comparison of fine-mapped and marginal *cis*-xQTL discovery.** **a,** Significant marginal variant–trait counts versus credible set and member-variant counts by resource. The diagonal marks equality. **b,** Variants per 95% credible set and total set counts at 95% and 70% coverage.

**c**

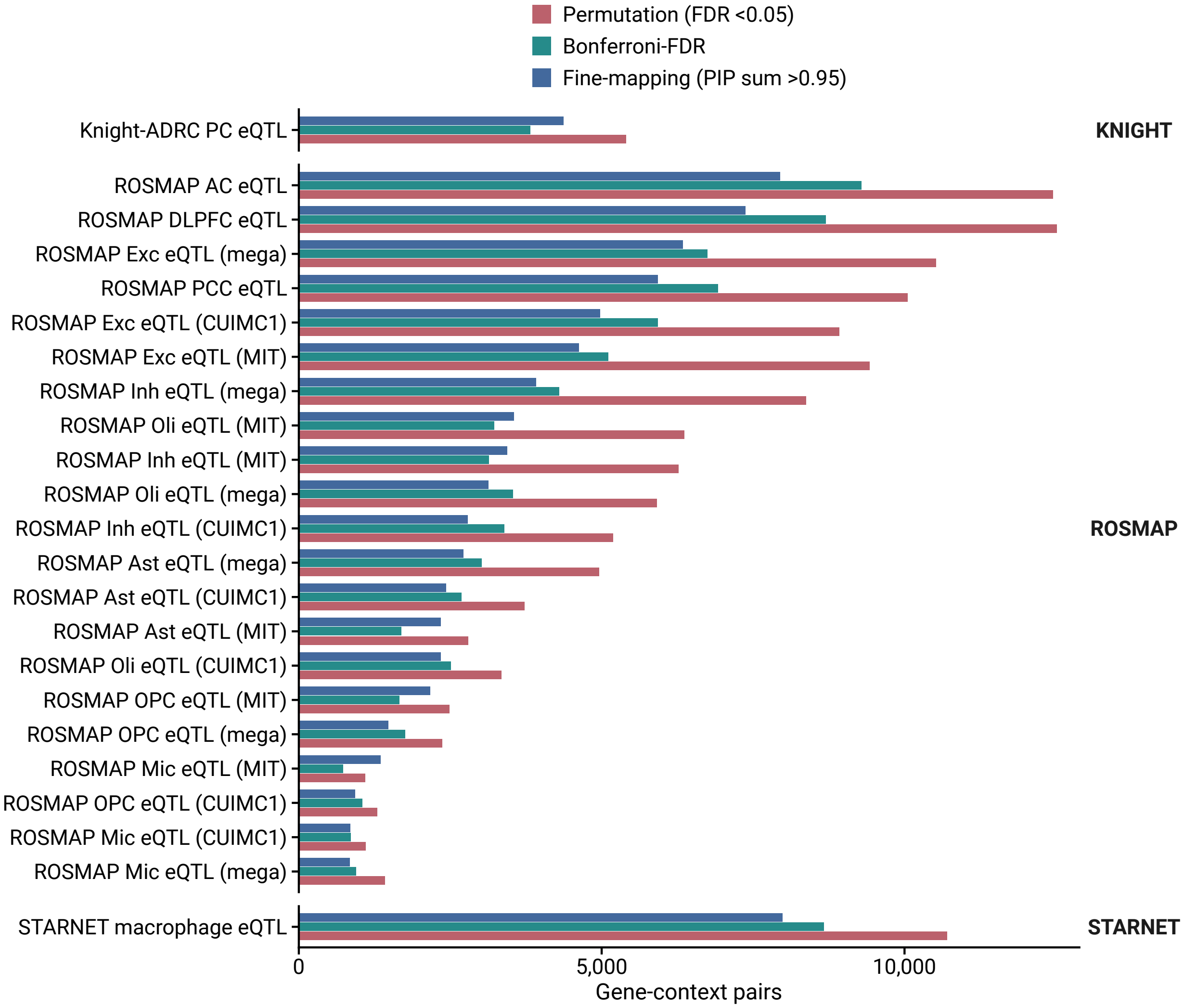


**Figure S1: Comparison of fine-mapped and marginal *cis*-xQTL discovery (continued). c,** Gene-matched counts for fine-mapping, permutation-based FDR and the two-stage marginal procedure across 23 Knight-ADRC, ROSMAP and STARNET contexts. MSBB is omitted only here.

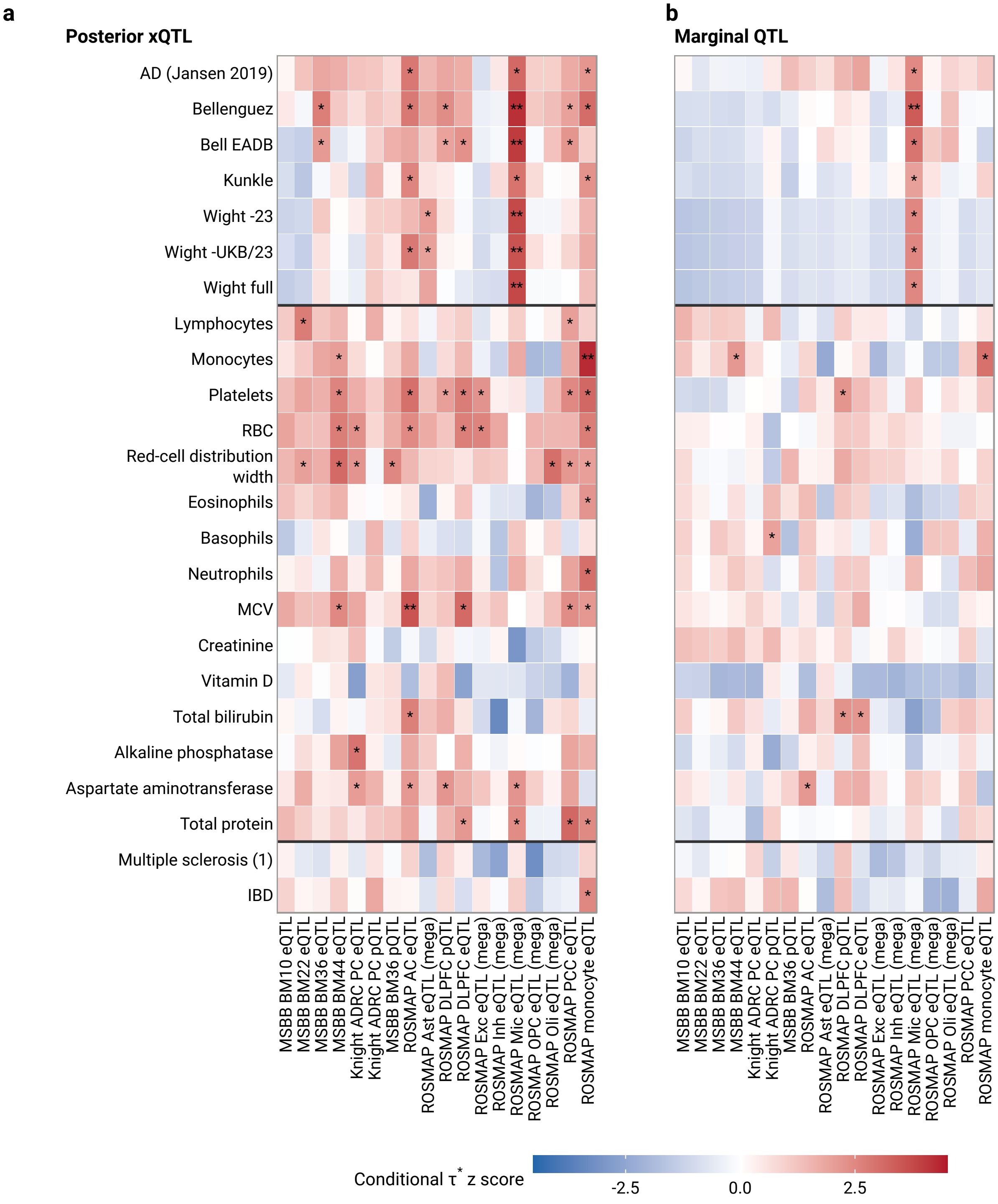


**Figure S2: Functional enrichment and GWAS heritability of xQTL annotations. a,b,** Conditional $\tau^*$ z scores for continuous posterior (**a**) and matched binary marginal (**b**) QTL annotations across 18 contexts and 94 displayed GWAS traits, using the 97-annotation model and asterisk notation in **Figure 2g,h**. Context order and color scale are shared across the four heatmap pages. Parenthetical numbers distinguish GWAS datasets for the same trait.

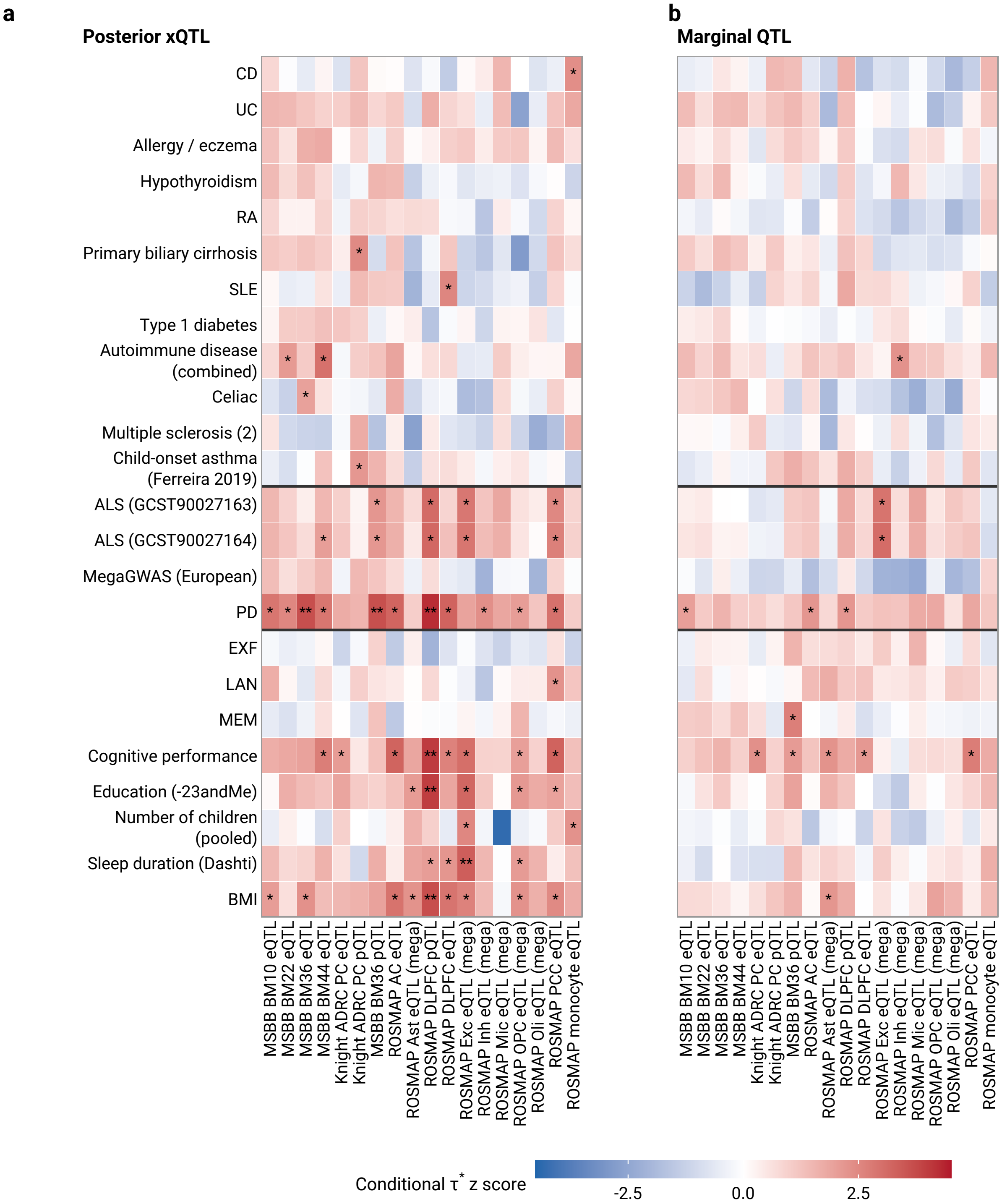


**Figure S2: Functional enrichment and GWAS heritability of xQTL annotations (continued). a,b,** Additional GWAS datasets.

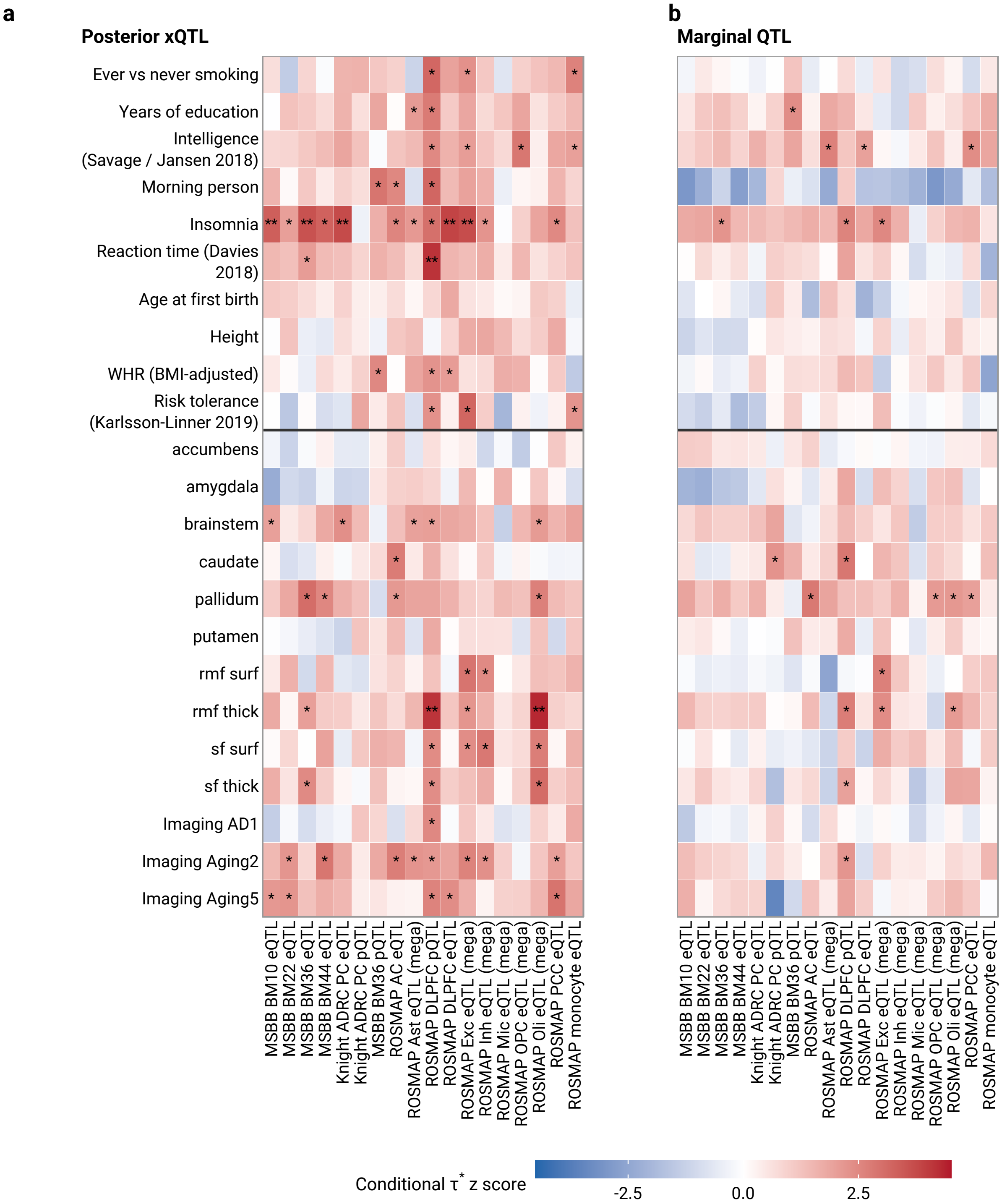



**Figure S2: Functional enrichment and GWAS heritability of xQTL annotations (continued). a,b,** Additional GWAS datasets.

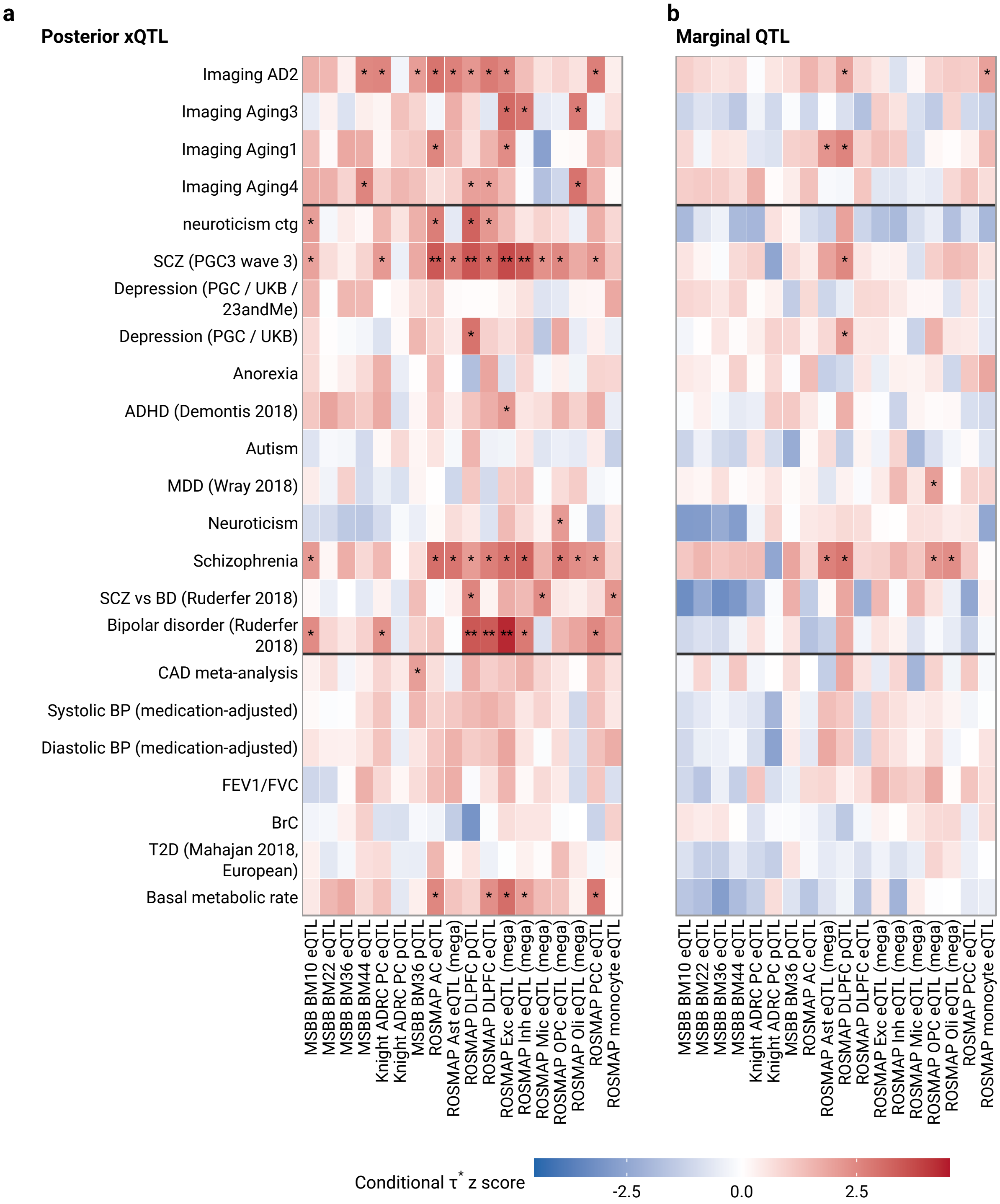


**Figure S2: Functional enrichment and GWAS heritability of xQTL annotations (continued). a,b,** Remaining GWAS datasets.

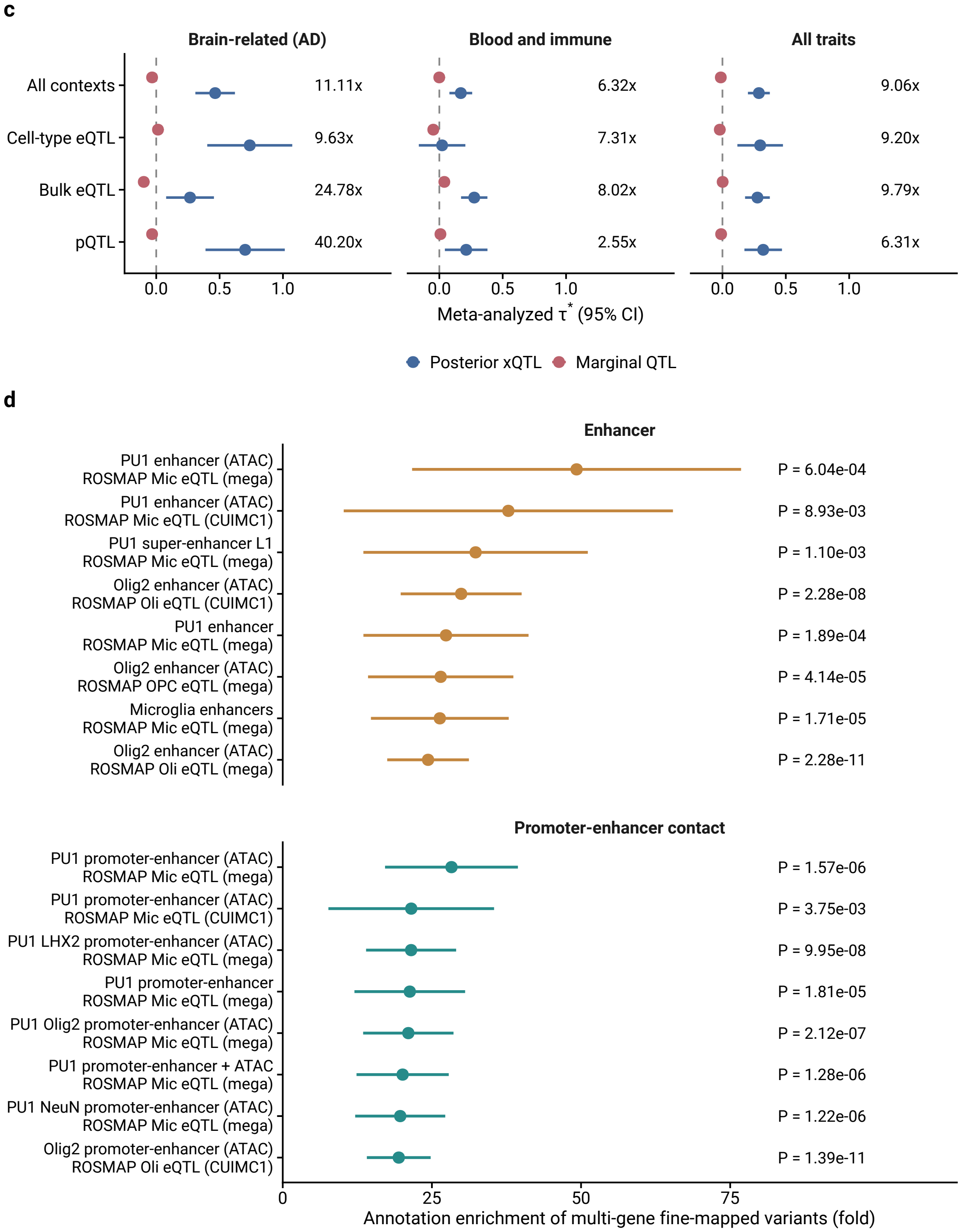


**Figure S2: Functional enrichment and GWAS heritability of xQTL annotations (continued). c,** Random-effects estimates and 95% confidence intervals for posterior and marginal $\tau^*$ by GWAS and context group. Labels give the median posterior-to-marginal $\tau^*$ ratio across matched annotation–trait pairs with finite positive estimates for both annotations. **d,** Excess of overlap for multi-gene fine-mapped variants in enhancer and promoter-enhancer contact annotations.

**a**

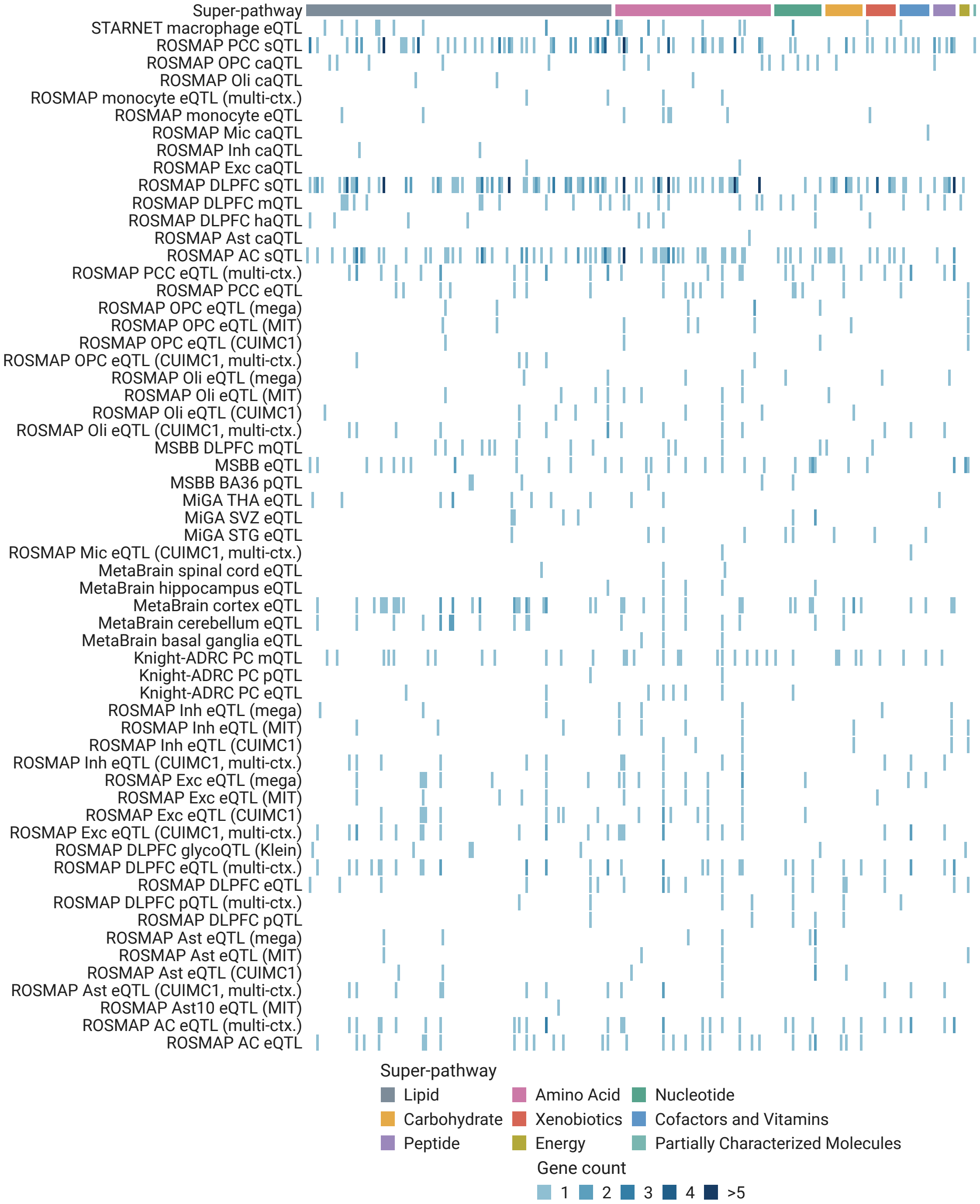



**Figure S3: Gene-metabolite colocalization across molecular contexts.** Queries of fitted metQTL models identified 545 unique gene–metabolite pairs (259 metabolites, 372 genes). **a,** Gene counts by metabolite (columns) and xQTL context (rows). The top strip marks metabolite super-pathways.

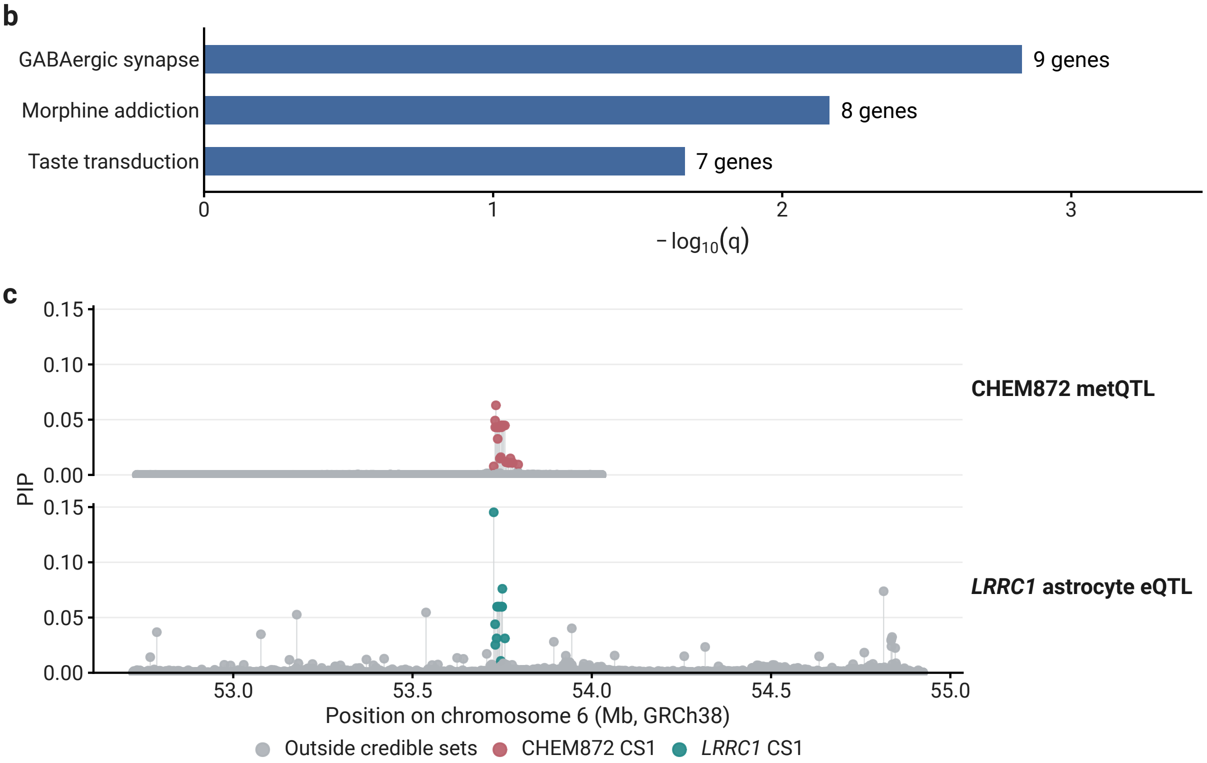


**Figure S3: Gene-metabolite colocalization across molecular contexts (continued).** **b,** KEGG enrichment of genes with metabolite colocalization support. Bars show $-\log_{10}(q)$ for pathways with $q < 0.05$; labels give gene counts. **c,** PIPs for CHEM872 abundance and astrocyte *LRRC1* expression at chr6:53730285–53757611 (GRCh38). Colored points mark credible set variants.

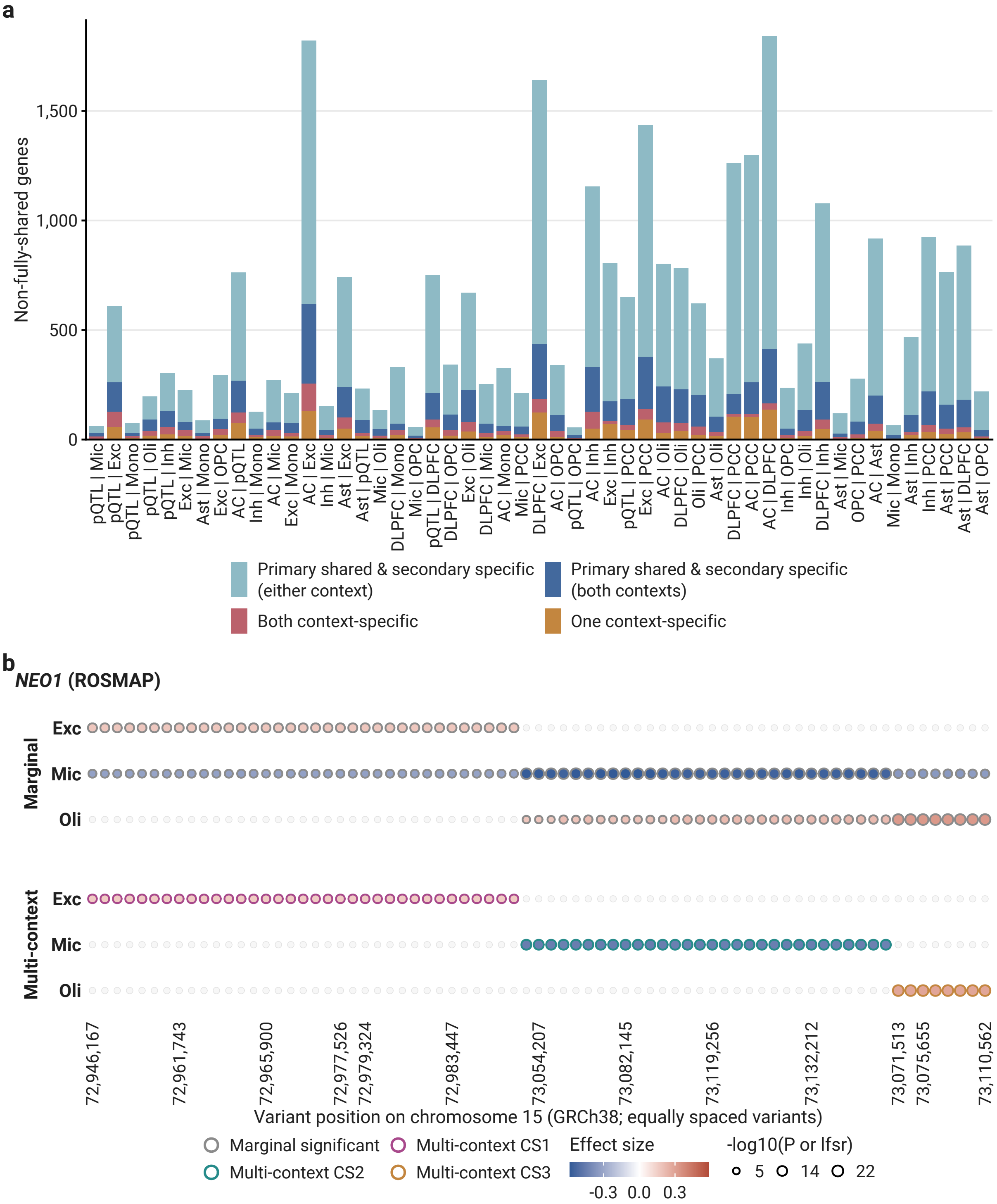


**Figure S4: Multi-context fine-mapping structure and the *NEO1* locus.** **a,** Counts of marginally shared genes by multi-context fine-mapping category and context pair (**Figure 3f**). **b,** Marginal and multi-context evidence at *NEO1* in excitatory neurons, microglia and oligodendrocytes. Fill, point size and outlines follow **Figure 3g**.

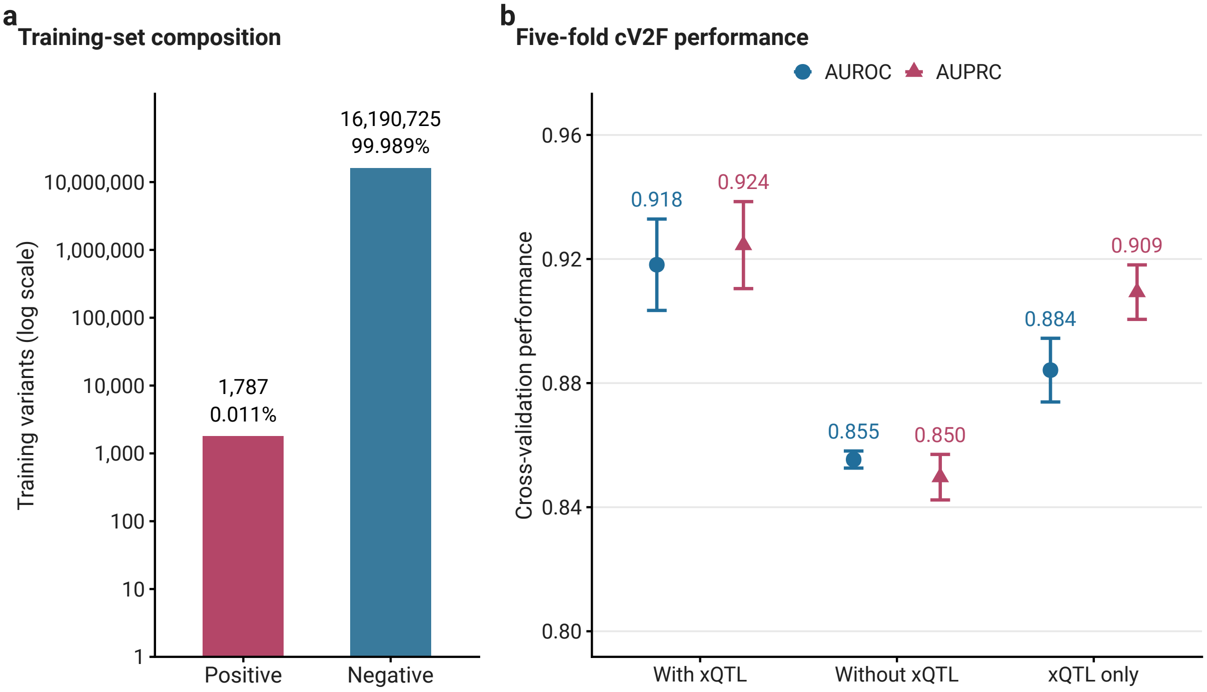


**Figure S5: *cV2F* training data and predictive performance.** **a,** Training-set counts and fractions by class. **b,** Area under the receiver operating characteristic curve (AUROC) and precision-recall curve (AUPRC) for original functional annotations, xQTL features alone or both (mean $\pm$ s.d. across five cross-validation folds).

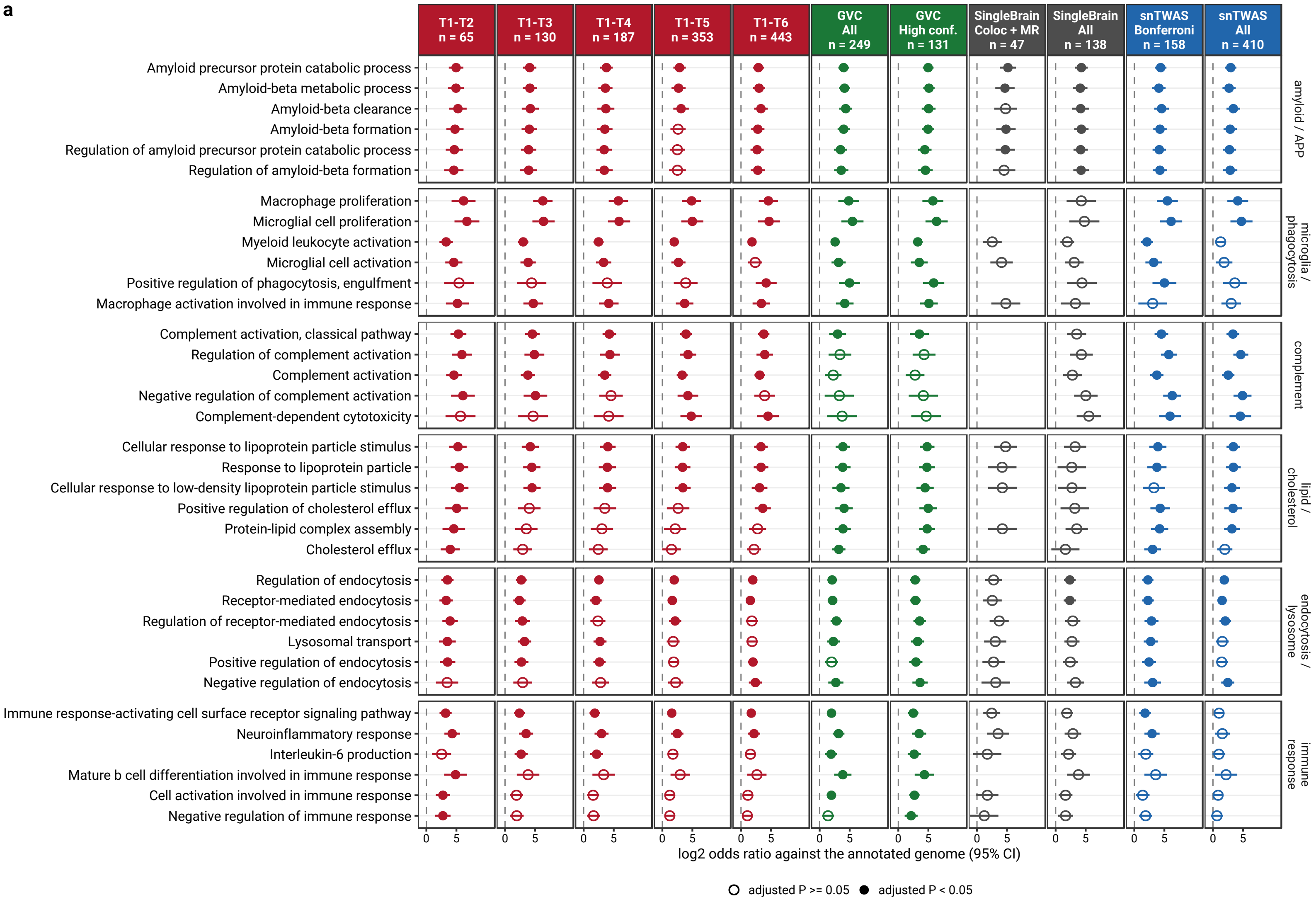


**Figure S6: Functional evidence for prioritized AD genes. a,** GO Biological Process enrichment across six AD-related categories for cumulative tiers T1–T2 through T1–T6 and the indicated GVC, SingleBrain and snTWAS lists. Points and lines show $\log_2$ odds ratios against the annotated genome and 95% confidence intervals. Filled points mark Benjamini–Hochberg adjusted $P < 0.05$; column labels give list sizes. Terms were selected for enrichment in at least two of the four sources (**Supplementary Methods**).

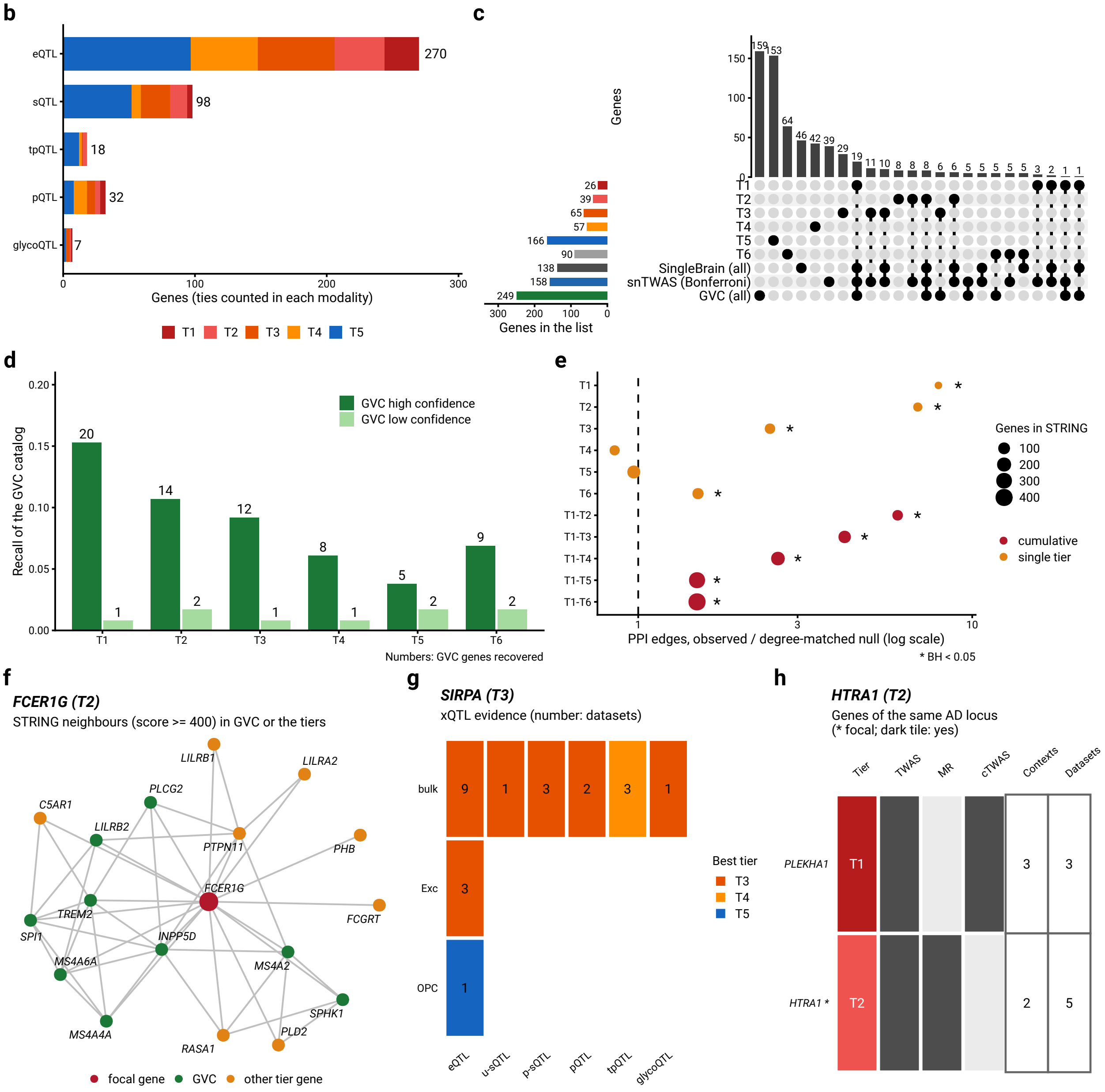



**Figure S6: Functional evidence for prioritized AD genes (continued).** **b,** Modalities supporting T1–T5 genes at their highest tier. Ties count in each supporting modality. **c,** Overlap of individual tiers (T1–T6) with SingleBrain (all, as in **a**), snTWAS (Bonferroni) and the GVC catalog. Vertical bars show the 20 largest exclusive intersections with at least four genes, plus all intersections containing a T1 gene. Horizontal bars give Ensembl-mapped list sizes. **d,** Fractions of GVC high-confidence (131) and low-confidence (118) genes recovered by each tier. Labels give recovered counts. **e,** For each individual or cumulative tier list, the ratio of observed STRING edges (v11.5, combined score $\geq 400$) to the mean across 2,000 degree-matched random gene sets from a locus-matched pool. Point size gives gene count in STRING; asterisks mark Benjamini–Hochberg adjusted $P < 0.05$ across rows. **f–h,** Focal genes not listed by GVC or either atlas in **c**. **f,** STRING neighbors of *FCER1G* in GVC or the tier lists. **g,** *SIRPA* xQTL support by context and modality, with the highest tier (color) and dataset count. **h,** Support tier, context and dataset counts, and TWAS, MR and cTWAS significance (dark tiles) for genes at the *HTRA1* locus.

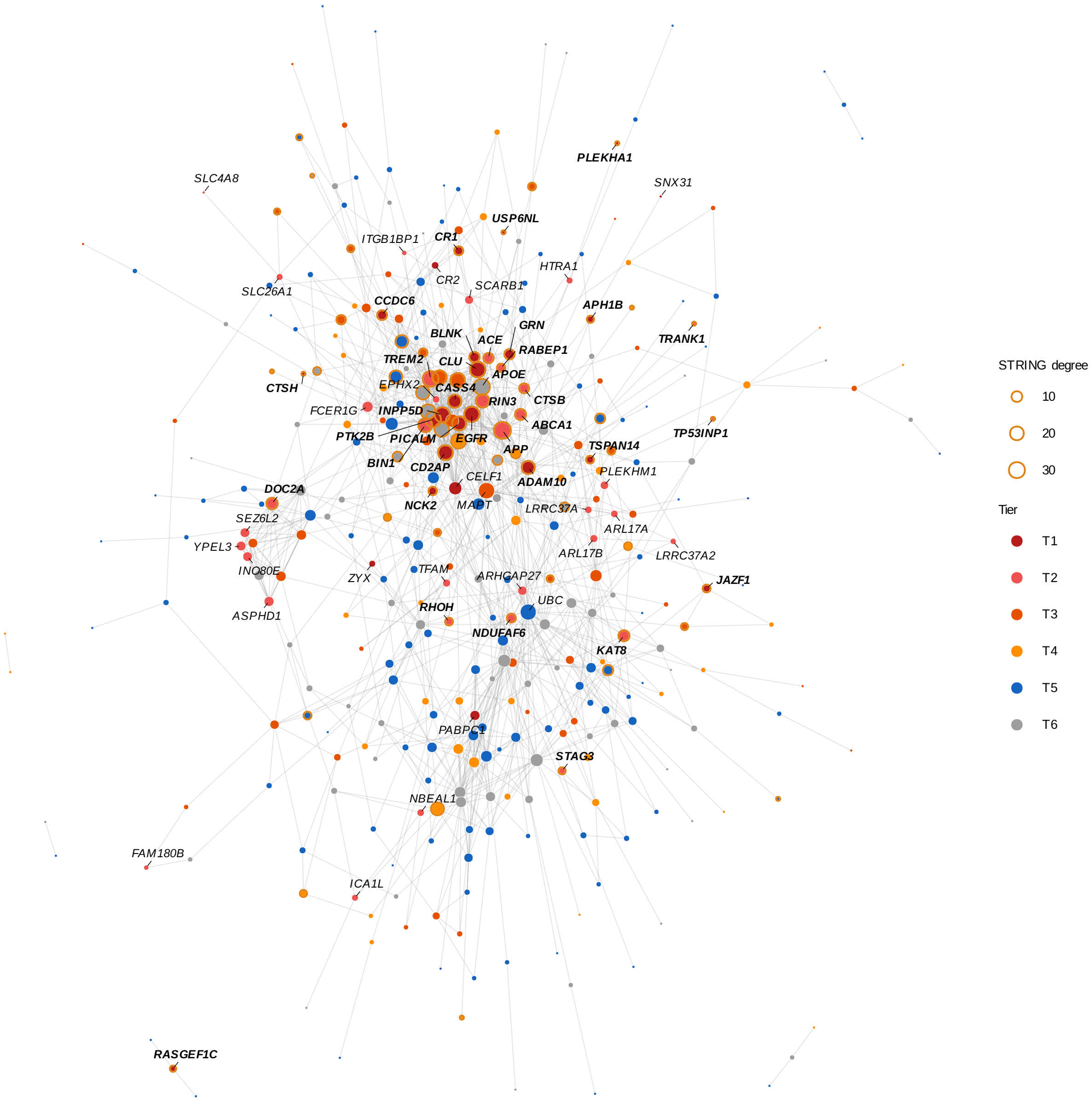


**Figure S7: Protein interaction network of prioritized AD genes.** The network shows 355 T1–T6 genes linked by 1,112 STRING associations (v11.5, combined score $\geq 400$). Node color denotes tier, size gives the number of connections and orange rings mark genes in the GVC catalog. Labels identify T1 and T2 genes and genes with at least 30 connections.

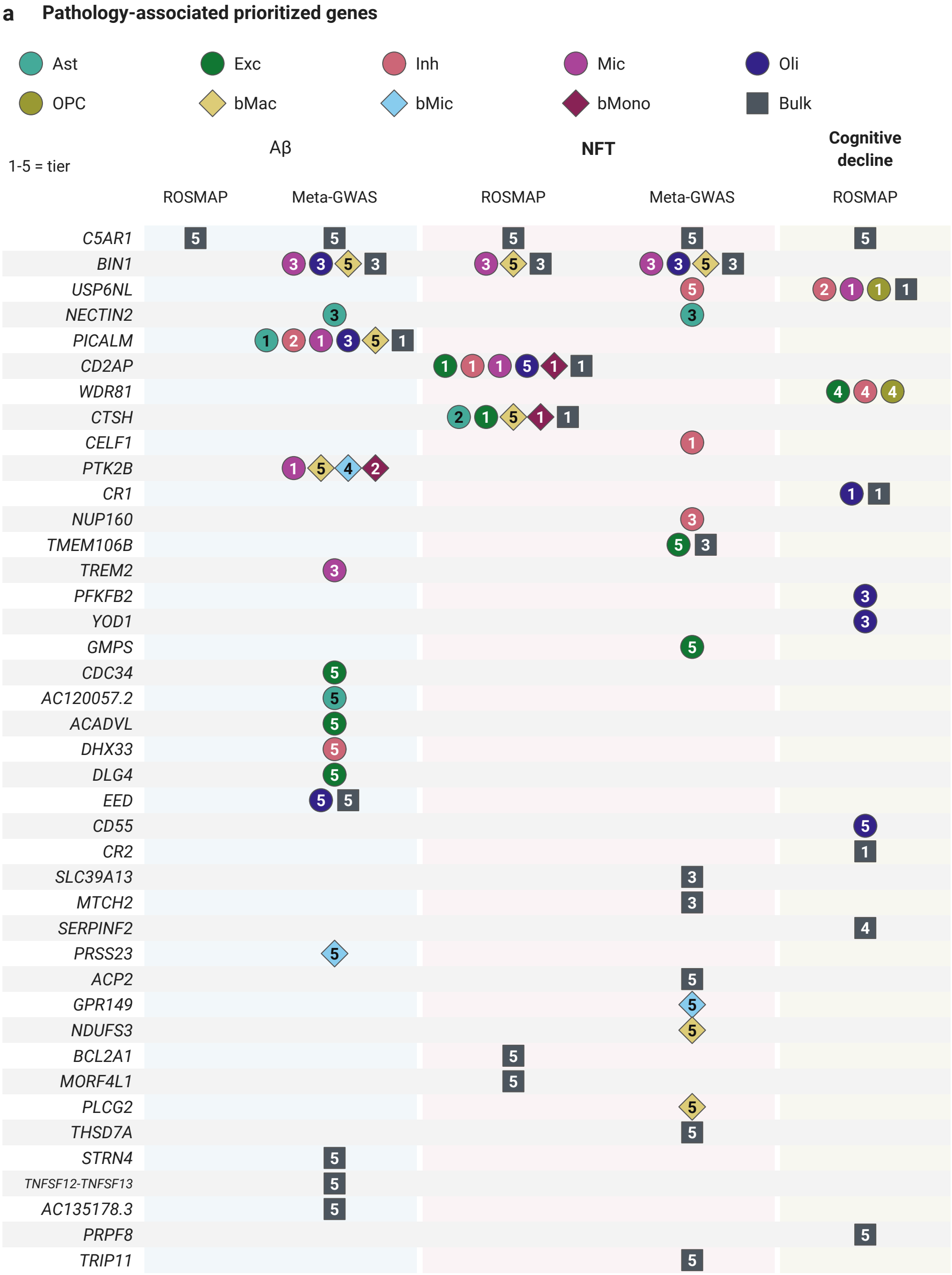


**Figure S8: xQTL evidence for pathology-associated prioritized genes.** **a,** xQTL support across 82 evidence records. Columns show A$\beta$ and neurofibrillary tangle (NFT) associations from ROSMAP and the neuropathology endophenotype GWAS meta-analysis, and cognitive decline from ROSMAP. Circles, diamonds and squares mark single-nucleus, peripheral or bulk immune-cell, and bulk-brain evidence, respectively. Color denotes context and numbers give the T1–T5 tier. The meta-analysis includes ROSMAP, so concordance is not independent replication[64]. At *BIN1*, rs4663105 and rs6733839 were associated with both A$\beta$ and NFT and belonged to one eQTL credible set within each context (95% in Kellis microglia; 70% in STARNET macrophages).

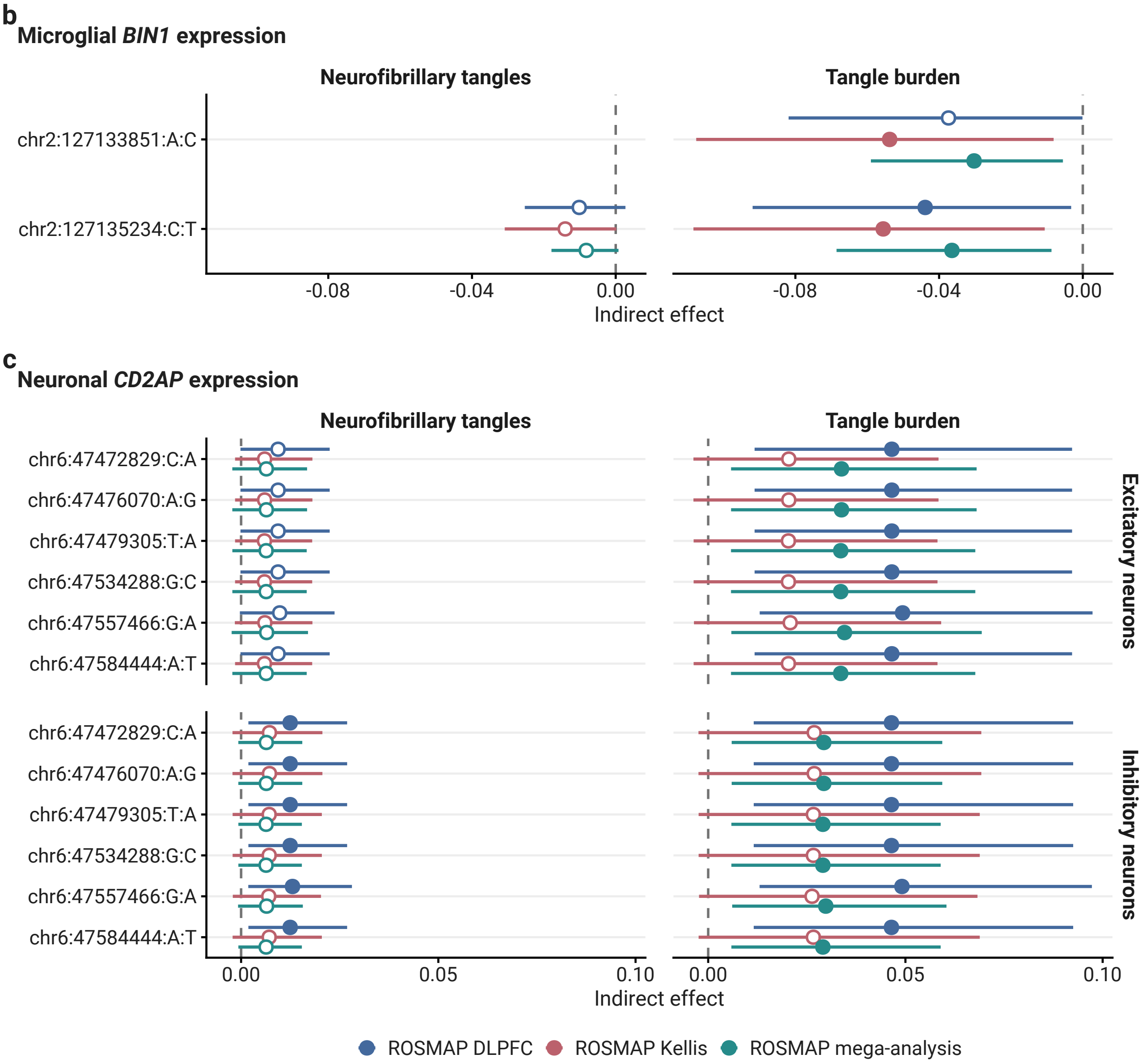


**Figure S8: xQTL evidence for pathology-associated prioritized genes (continued).** **b,c,** Indirect effects on neurofibrillary tangles and tangle burden through microglial *BIN1* expression (**b**) and neuronal *CD2AP* expression (**c**). Estimates and 95% confidence intervals are from mediation analyses (quasi-Bayesian, 1,000 simulations) adjusted for sex, age at death, postmortem interval and study. Filled points mark nominal $P < 0.05$.

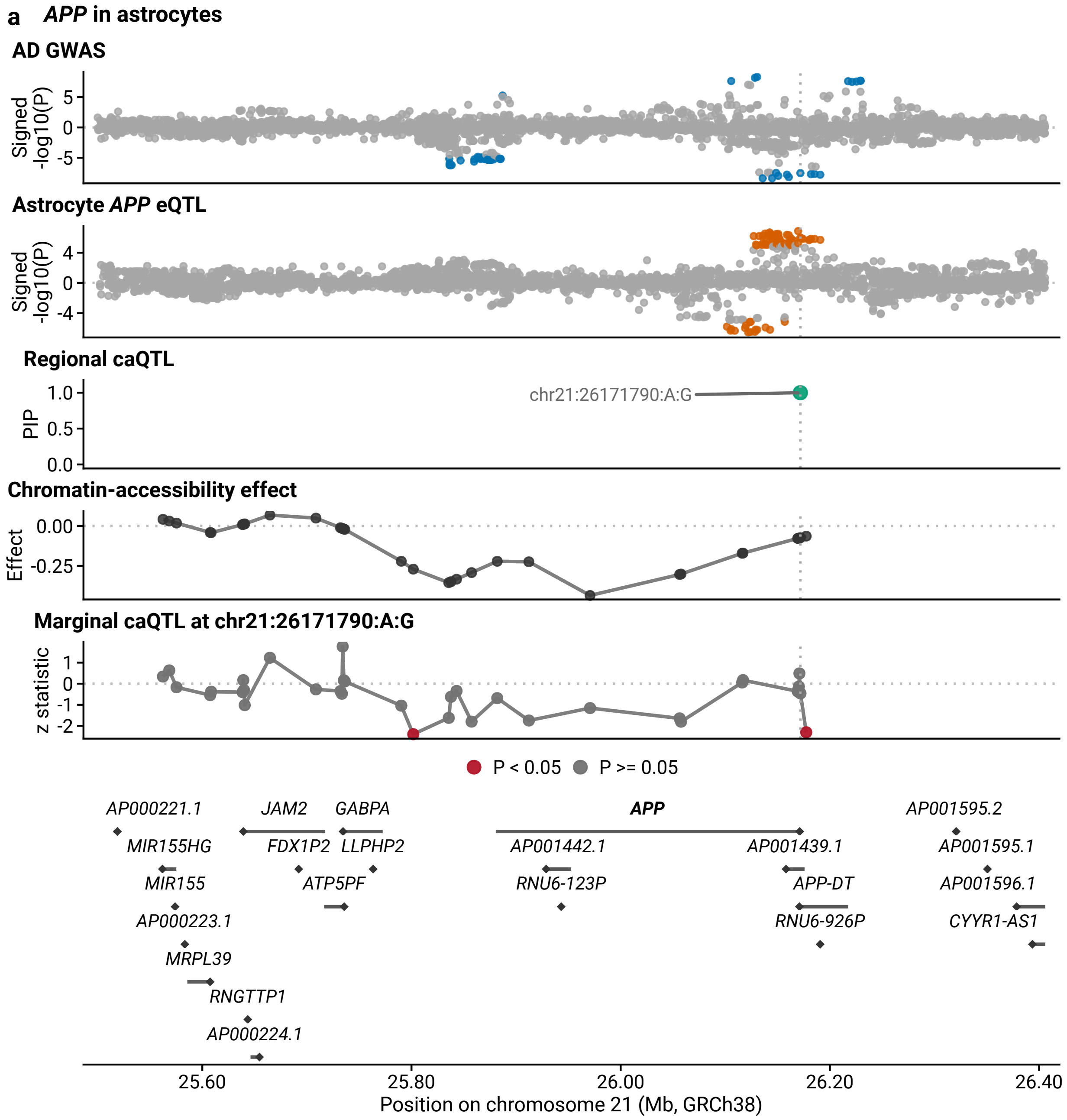


**Figure S9: Regional chromatin and expression evidence at *APP* and *ZYX*. a,** Astrocyte tracks at *APP* show signed $-\log_{10} P$ for AD GWAS and eQTL, regional caQTL PIPs, the spatial accessibility effect profile, marginal accessibility $z$ statistics at rs466448 (chr21:26171790:A:G), and gene positions (GRCh38). Blue and orange mark GWAS and eQTL credible set members, green marks the caQTL lead, and diamonds mark transcription start sites. The dotted line marks the marginally tested variant; red marks unadjusted $P < 0.05$. These tracks do not establish mediation by chromatin accessibility.

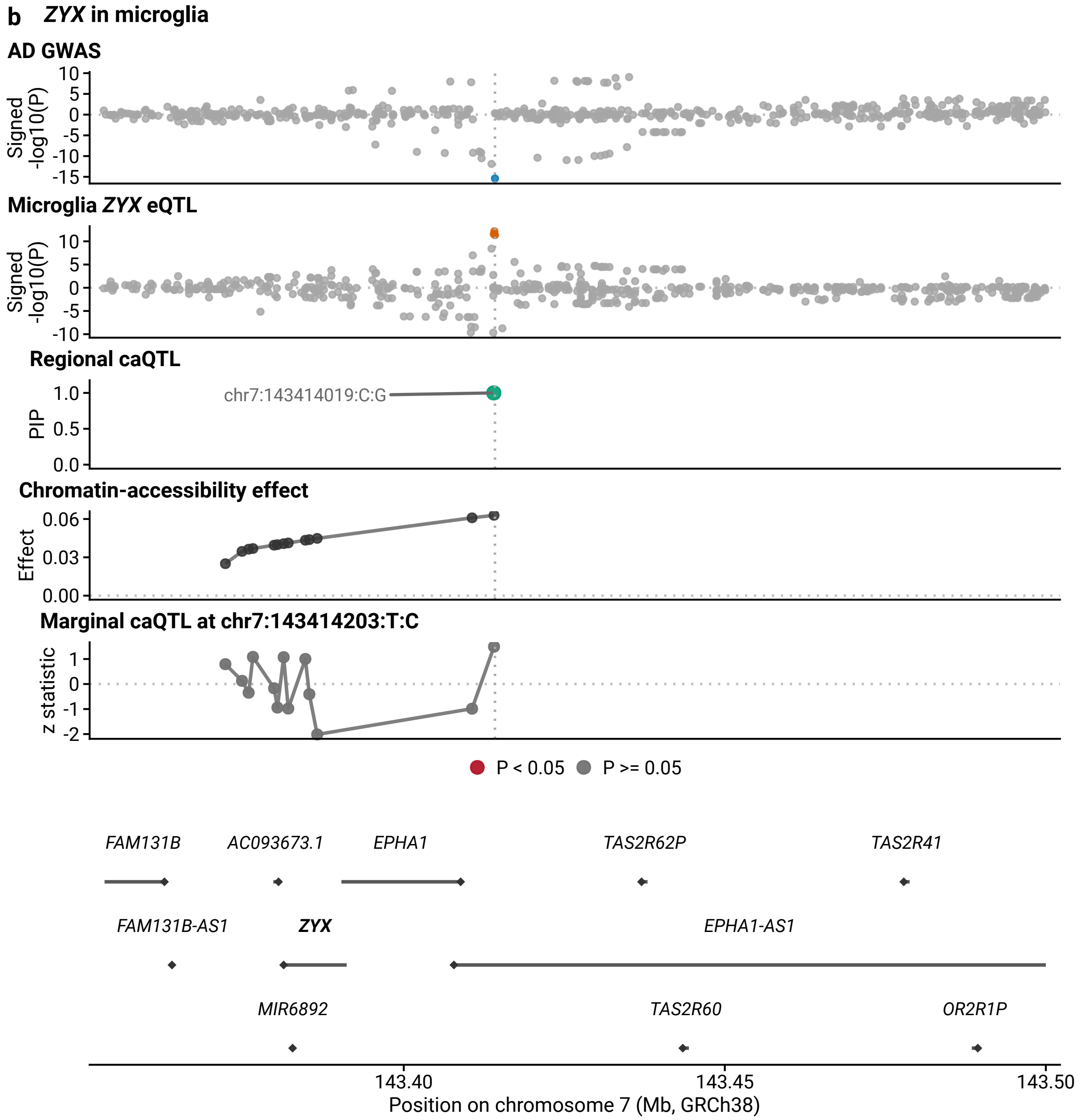


**Figure S9: Regional chromatin and expression evidence at *APP* and *ZYX* (continued). b,** Microglial tracks at *ZYX*, as in **a**. The caQTL lead is rs11765305 (chr7:143414019:C:G); marginal chromatin tests use rs11769559 (chr7:143414203:T:C), 184 bp away. Regional overlap alone does not establish a shared causal variant across all three traits.

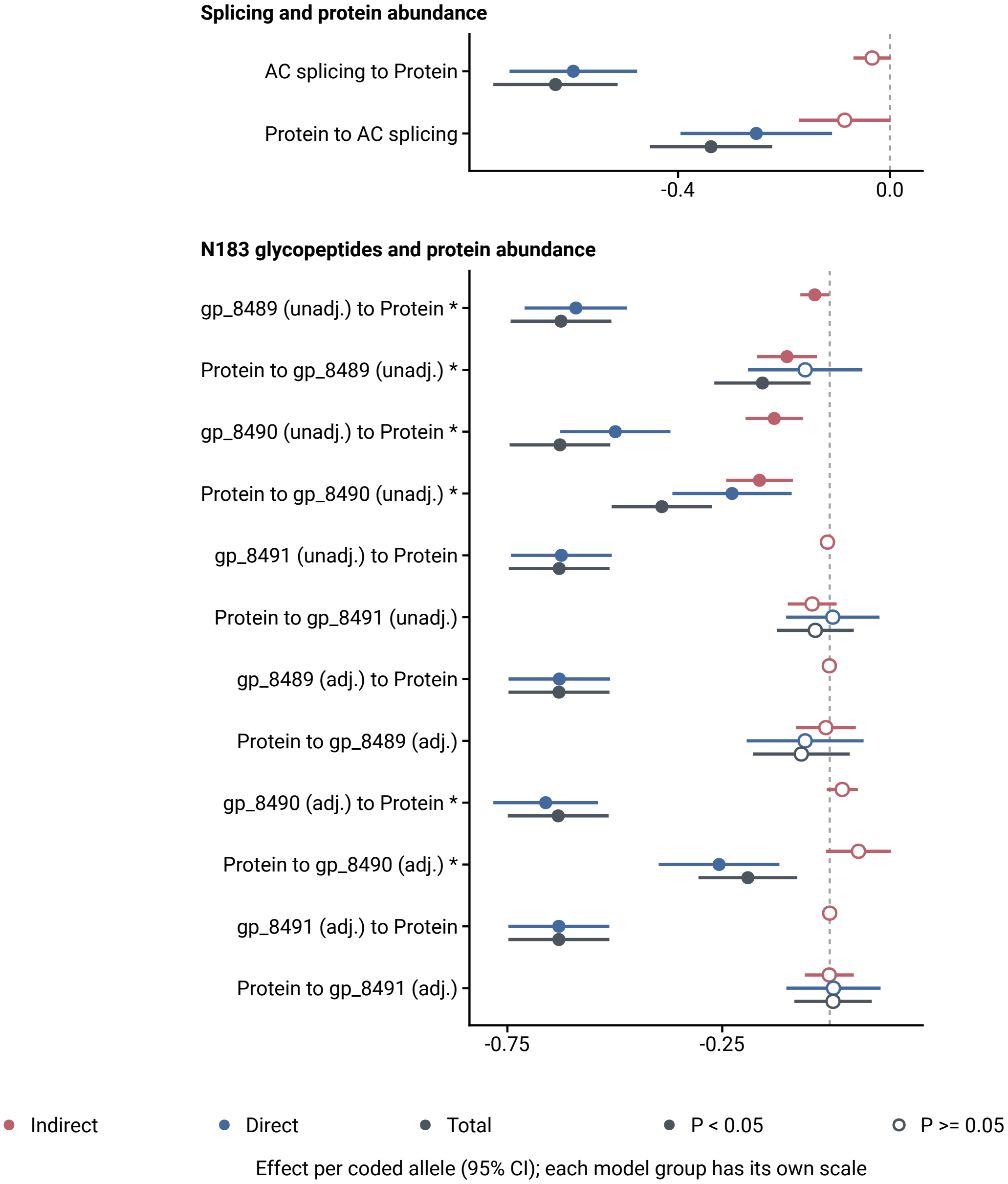


**Figure S10: Splicing, glycosylation and protein abundance at *TMEM106B*.** Bidirectional models pair dorsolateral prefrontal cortex (DLPFC) protein abundance with anterior caudate (AC) splicing (293 individuals with both traits) or with three N183 glycopeptides (252 individuals with both traits). Filled points mark nominal $P < 0.05$. Asterisks mark glycopeptides sharing the AD signal in **Extended Data Figure 3a**. The labels adj. and unadj. distinguish glycopeptide measurements with and without adjustment for protein abundance. See **Supplementary Methods** and **Table S11**.

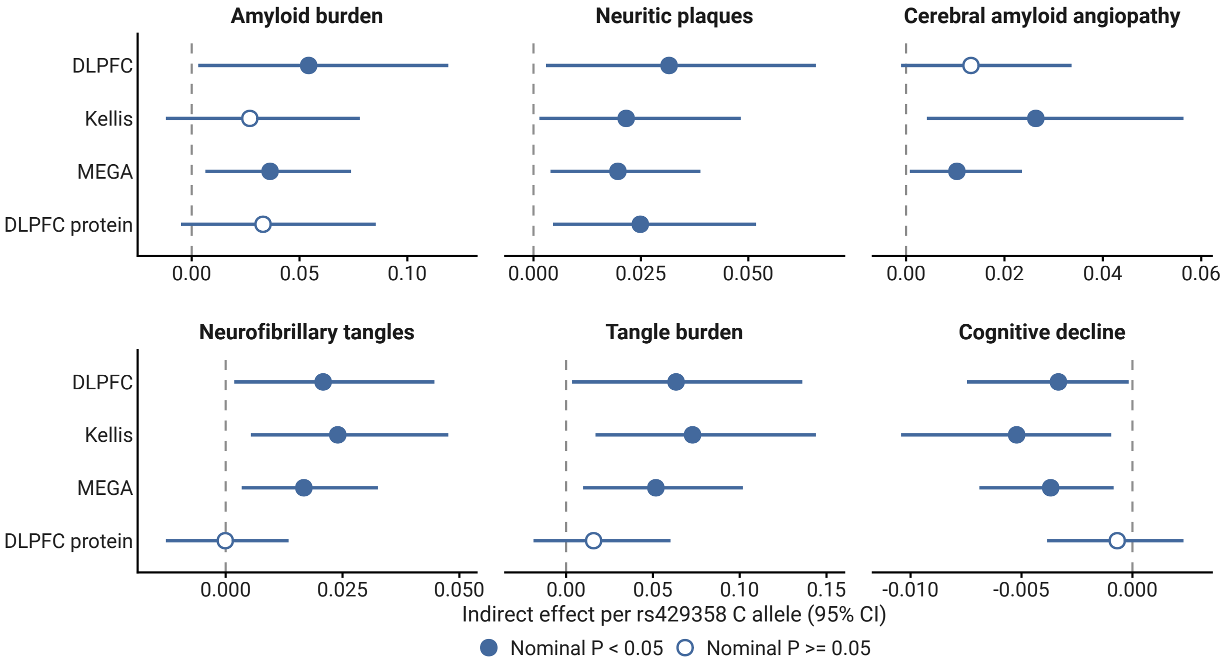


**Figure S11: *APOE* expression and protein abundance in rs429358 mediation analyses.** Indirect effects per rs429358 C allele and quasi-Bayesian 95% confidence intervals (1,000 draws) for microglial *APOE* expression in three ROSMAP snRNA-seq datasets (DLPFC, Kellis and MEGA) and DLPFC *APOE* protein abundance. Models adjusted for sex, age at death, postmortem interval and study. Filled points mark nominal $P < 0.05$; scales vary by outcome. No protein model was reported for cerebral amyloid angiopathy. See **Table S13** for all tested cell types.

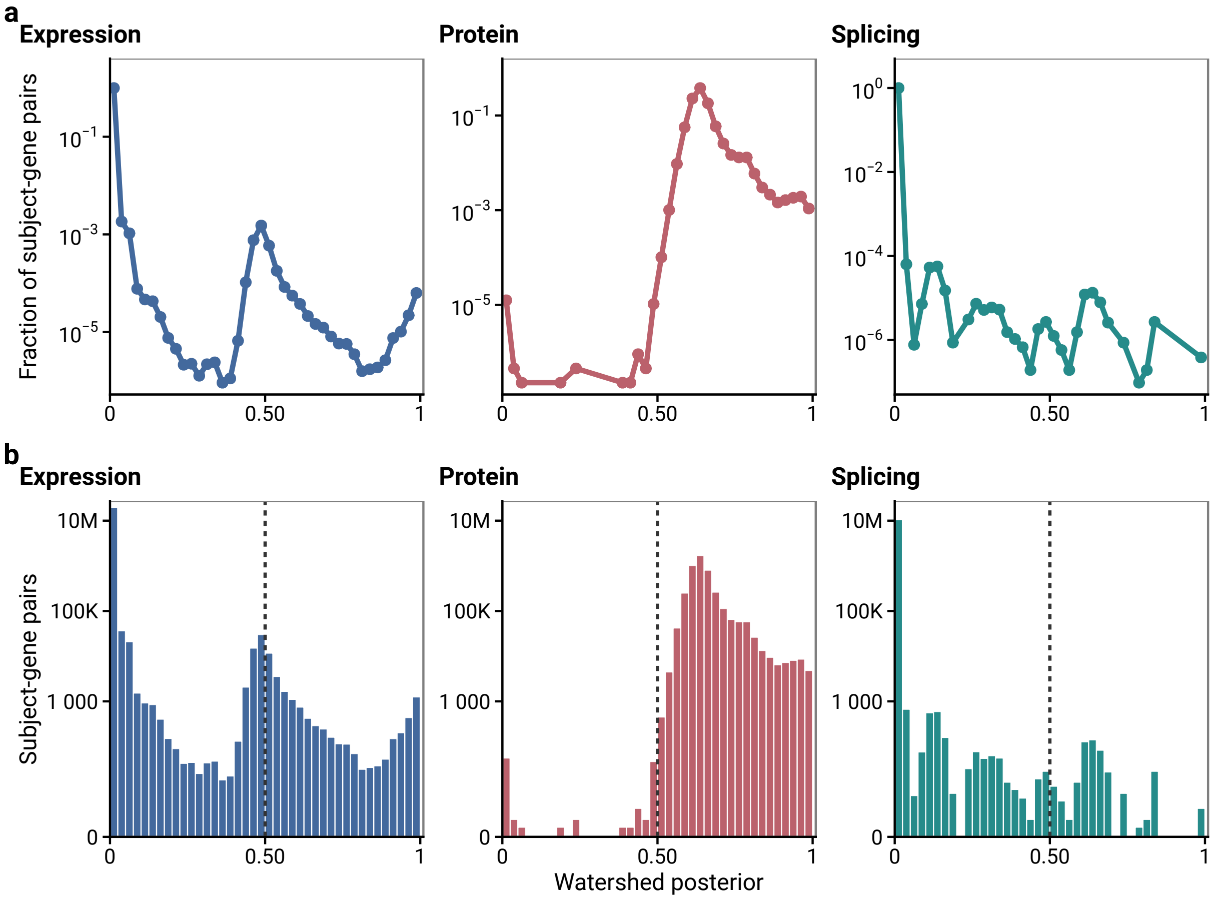


**Figure S12: *Watershed* rare variant prioritization across multi-omic data. a,b,** Fractions (**a**) and counts (**b**) of gene–individual pairs in 40 posterior bins of width 0.025 for expression, protein abundance and splicing. Fractions use each modality’s own total. Posteriors estimate modality-specific regulatory effects of nearby rare variants[75]; dashed lines mark 0.5. See **Supplementary Note 5** for variant-level summaries.

**c**

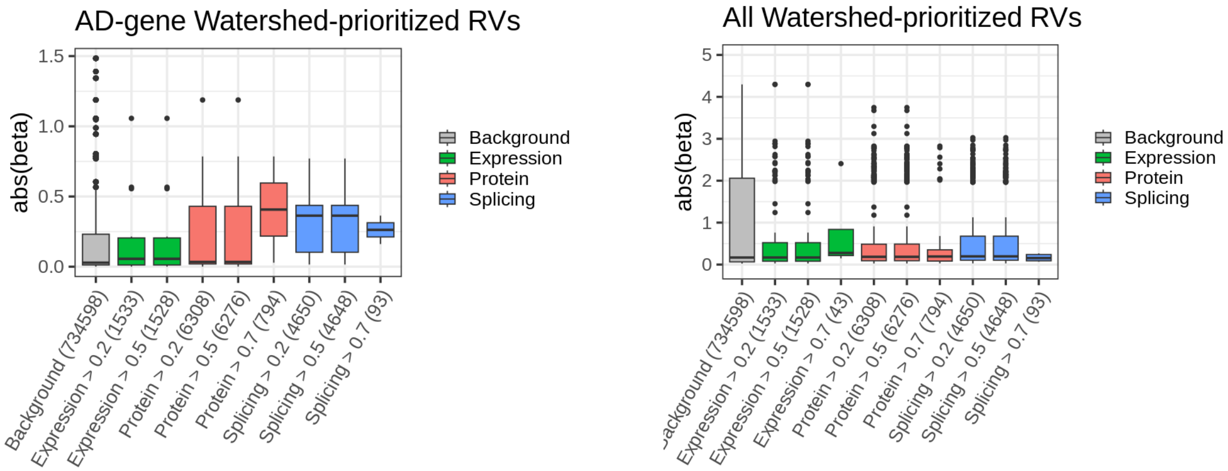


**d**

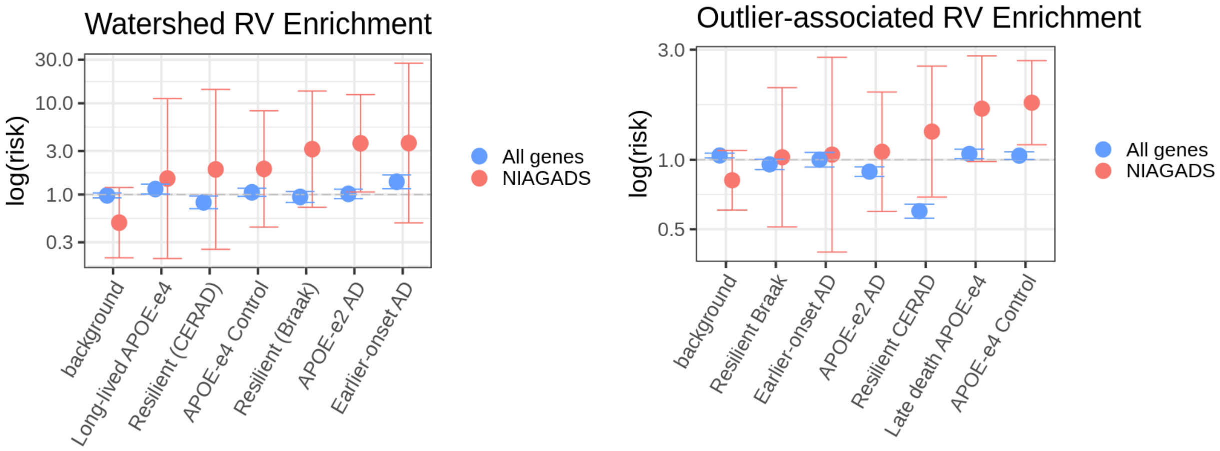


**Figure S12: *Watershed* rare variant prioritization across multi-omic data (continued).** **c,** Absolute AD GWAS effect estimates for background and posterior-selected rare variants (RVs) in AD-associated genes (left) and all genes (right). Labels give the modality, posterior cutoff and plotted record count. **d,** Rare-variant enrichment estimates in clinical groups defined by age of onset, APOE genotype or discordance between clinical diagnosis and neuropathology. Comparisons show posterior-selected candidates (left) and molecular-outlier-associated variants (right), either across all genes or restricted to genes in the ADSP Gene Verification Committee Phase 1 list[135]. Horizontal dashed lines mark one. Braak, neurofibrillary tangle stage; CERAD, Consortium to Establish a Registry for Alzheimer’s Disease neuritic plaque score (**Supplementary Note 5**).

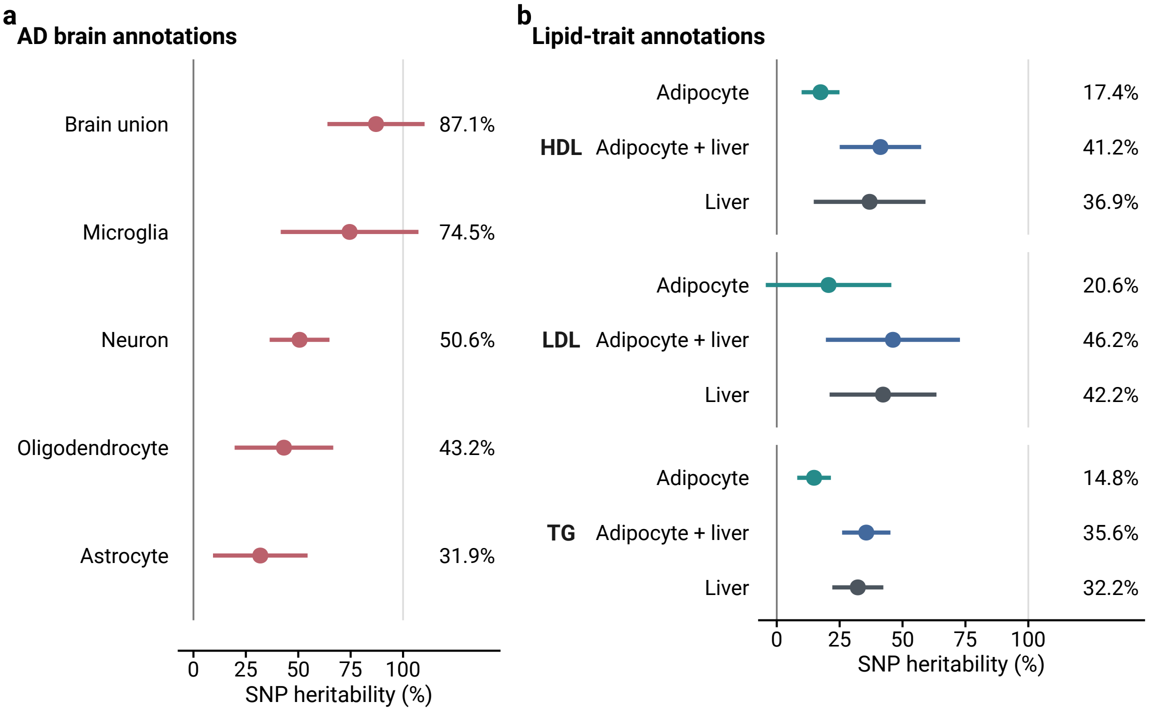


**Figure S13: Partitioned SNP heritability for promoter and enhancer annotations across AD and lipid traits.** **a,** Stratified LD score regression for the 2022 AD and related dementias GWAS[6], using the ADSP reference panel and brain enhancer/promoter annotations. **b,** Corresponding estimates for UK Biobank HDL, LDL and triglycerides using adipocyte, liver and combined annotations. In both panels, points and lines show SNP heritability fractions and 95% confidence intervals. See **Table S20** for full estimates and standard errors.

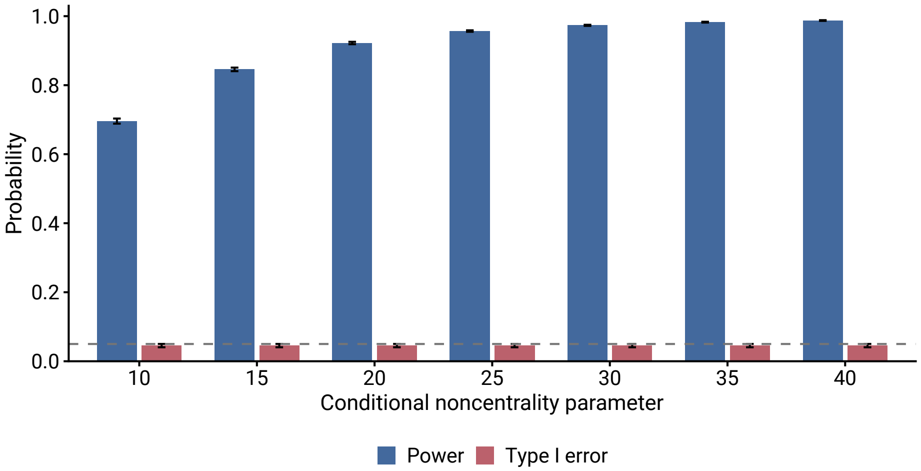


**Figure S14: Power and Type I error of the xQTL-constrained kriging test.** Blue bars show power to detect a set containing one to three causal variants; pink bars show the false-call probability for a separate null set in the same simulations. Sets were reported at $P < 0.05$ after within-set Bonferroni correction. Error bars show approximate 95% Monte Carlo intervals. The dashed line marks 0.05 (**Supplementary Methods**).

### Supplementary tables

**Tables S2, S3, S6, S9, S10** are included below; the remaining tables are provided as numbered sheets in a single Excel workbook.

#### Table S1. Comparison with prior brain QTL resources

Comparison with prior brain QTL resources[1,8,136–138] by cohort size, molecular coverage, cell-type resolution, fine-mapping, joint analysis, posterior model availability and AD follow-up. For details on SingleBrain[2] and PsychAD snTWAS[9], see **Table S9**.

#### Table S2. FunGen-xQTL companion studies

FunGen-xQTL companion studies, their key applications, new methods and AD genes nominated or discussed. A dash indicates no new methods developed or AD genes discussed.

| Article title and reference | Key Applications | New methods Proposed | AD genes nominated / discussed |
| --- | --- | --- | --- |
| Integrative multi-omics QTL colocalization maps regulatory architecture in aging human brain[20] | Links AD risk to molecular QTL at 120 loci, most not recovered by GWAS-only fine-mapping. | *ColocBoost* | *BLNK*, *CTSH*, *CR1*, *CR2*, *YOD1*, *BIN1* |
| Genetic and functional analysis of unproductive splicing using LeafCutter2[37] | Links increased unproductive splicing to lower gene expression and identifies splicing QTL that colocalize with AD risk. | *LeafCutter2* | *TSPAN14*, *CASS4*, *PICALM*, *CTSH* |
| fSuSiE enables fine-mapping of QTLs from genome-scale molecular profiles[17] | Identifies 6,355 single-variant credible sets for brain DNA methylation, compared with 328 from principal-component fine-mapping. | *fSuSiE* | *CASS4*, *CR1*, *CR2* |
| Accounting for uncertainty in residual variances improves calibration for fine-mapping with small sample sizes[18] | Improves credible set calibration in small-sample QTL studies. | *SuSiE* with *SS-SER* | *ADAM17*, *GAL3ST2* |
| Single-cell splicing analysis with ISSAC links cell type-specific and cell state-dependent sQTLs to neurological disorders[15] | On average, about two-thirds of genes with splicing QTL lacked a detectable expression QTL in the same brain cell type. | *ISSAC* | *MAPT*, *MTCH2*, *MT1X*, *MT1M*, *ZNF431*, *PTGDS*, *TRPT1* |
| Machine learning-based prediction of cell-type resolved brain eQTLs enhances discovery of variants explaining Alzheimer’s disease heritability[35] | Increases the number of genes with detectable eQTL by an average of 372 per brain cell type compared with fine-mapping under a uniform prior. | *scEEMS* | *PICALM*, *EED*, *OTULIN*, *GRN*, *YPEL3*, *FNBP4*, *RIN3*, *CTSH*, *PLEKHA1*, *APH1B* |
| A TAD-informed aging-brain xQTL atlas of multi-modal and cell-type-resolved regulatory variation[13] | Enables xQTL lookup by gene or variant and reports 644 loci with fine-mapping support only in single-nucleus expression data. | — | *ACE*, *PLCG2*, *MADD* |
| A multi-context regulome-wide association atlas for genetic studies of aging brain disorders[21] | Uses joint fine-mapping to prioritize 86 of 327 associations between genetically predicted molecular traits and AD. | Using *SuSiE*, *mvSuSiE* and *mr.mash* for RWAS | *PICALM*, *RABEP1*, *SCIMP*, *TREM2*, *EEF1G*, *MS4A7*, *CLU*, *APH1B*, *IRF2BP1*, *HIF3A*, *ZNF576*, *ZNF428*, *FBXO46* |
| Distributional genetic effects reveal context-dependent molecular regulation in human brain aging and Alzheimer’s disease[40] | Identifies regulatory associations missed by mean-based QTL mapping and nominates 44 candidate AD genes not detected by matched standard TWAS. | *qTWAS* | *PICALM*, *TMEM106B*, *APOE*, *PITRM1*, *ARRB2*, *SIX5*, *TMEM163*, *NICN1* |

*Table S2 (continued)*

| Article title and reference | Key Applications | New methods Proposed | AD genes nominated / discussed |
| --- | --- | --- | --- |
| Neuroimaging-derived brain endophenotypes link molecular mechanisms to Alzheimer’s disease and aging[65] | Integrates GWAS with brain xQTL to interpret the molecular basis of seven neuroimaging endophenotypes and prioritize candidate AD genes. | — | *NBEAL1*, *SCAP*, *TNIP1*, *MAPK3*, *SEZ6L2*, *DOC2A*, *NSF*, *CRHR1*, *KANSL1*, *CBY1*, *MAP4*, *BIN1*, *MON1A*, *USP19*, *DNAJC5*, *TRIM26*, *GGT7*, *KIF9*, *SETD2*, *KCTD13*, *EGFR*, *CTSB*, *MAPT* |
| Robust fine-mapping of molecular and complex traits with shareable LD references[19] | Improves agreement in fine-mapped signals across 12 AD GWAS datasets. | *SuSiE-rRSS*, genotype sketches | *CASS4*, *CR1*, *MS4A4A*, *INPP5D*, *PLCG2*, *ABCA7*, *APOE* |
| Genetic architecture of the human brain glycoproteome implicates glycosylation in Alzheimer’s disease and related dementias[14] | Identifies associations of brain glycosylation with AD and related dementias after accounting for total protein abundance. | — | *TMEM106B*, *ACE*, *FUCA2*, *SIRPA*, *EGFR*, *IGHG2*, *APOD*, *GRN* |
| A computational protocol for integrative analysis of molecular quantitative trait loci[97] | Provides example data and expected outputs for reproducing multi-omic QTL mapping and GWAS integration. | — | — |
| Reference-free isoform discovery links unannotated RNA processing to disease risk[38] | Finds widespread increases in intron retention in AD using 1,193 brain samples. | *Torino* | *KNOP1*, *MRPL43*, *CISD1*, *PFKP* |
| A multi-scale cell-type resolved map of trans-regulatory architecture in the aging human brain[16] | Links AD risk signals to distal expression programs and tests whether those signals are shared with protein, glycoprotein or metabolite traits. | *TransMap* | *MS4A4E*, *KNOP1*, *MS4A4A*, *MS4A6A*, *APOE*, *RIN3*, *ABCA1*, *INO80E*, *MAPK3*, *KCTD13*, *FDFT1* |

### Table S3. QTL types, methods and acronym glossary

QTL types, analytical methods, posterior statistics and abbreviations used in this study. For companion-study references, see **Table S2**.

| Term | Meaning |
| --- | --- |
| **QTL types** | |
| Molecular QTL (xQTL) | Molecular quantitative trait locus. In this study, an xQTL is one regulatory effect on a molecular trait, localized to a set of highly correlated candidate variants. Because these variants are hard to distinguish statistically, the set is treated as a unit. |
| *cis*-xQTL | A molecular QTL localized within the search region around the gene or feature being measured. For gene-level traits, this region spans both the TAD and its boundaries and the conventional window extending 1 Mb beyond either end of the gene. |
| *trans*-xQTL | A molecular QTL localized outside the local search region for the measured trait. This study used a 5 Mb distance cutoff for trans signals. |
| eQTL | QTL for gene expression in a tissue or cell type. |
| sQTL | Splicing QTL. In bulk RNA sequencing, the trait is the fraction of junction reads supporting an intron within its cluster, quantified with LeafCutter2. Junctions are annotated as productive or unproductive. Unproductive splicing can introduce a premature stop codon and trigger nonsense-mediated decay. |
| sn-sQTL | Splicing QTL for splice-site usage estimated with ISSAC from single-nucleus RNA sequencing. |
| tpQTL | Transcriptomic pattern QTL. The trait is the usage of an RNA coverage pattern learned across a gene using Torino. |
| pQTL | QTL for protein abundance. |
| glycoQTL | QTL for glycopeptide abundance. |
| metQTL | QTL for metabolite abundance. |
| mQTL | QTL for DNA methylation across CpG sites, fine-mapped jointly with fSuSiE. |
| haQTL | QTL for histone H3 lysine 9 acetylation (H3K9ac) across peaks, fine-mapped jointly with fSuSiE. |
| caQTL / r-caQTL | QTL for chromatin accessibility measured across a genomic region and fine-mapped jointly with fSuSiE. |
| qQTL | Quantile QTL. A nonlinear QTL in which genotype is associated with one or more quantiles of a trait, such as its lower or upper tail, without necessarily affecting the mean. |
| iQTL | Interaction QTL. The association with a molecular trait varies with a second factor, such as APOE genotype. |
| fQTL | Cell-fraction QTL. The trait is the proportion of cells of a given type or subtype. |
| **Methods** | |
| SuSiE | Sum of single effects model for Bayesian variable selection in linear regression. In fine-mapping, it separates signals in a region and gives a credible set of candidate variants for each localized signal. |
| mvSuSiE | Multivariate SuSiE. It localizes effects on at least one of the jointly analyzed traits and estimates which traits each effect influences. |

*Table S3 (continued)*

| **Term** | **Meaning** |
| --- | --- |
| fSuSiE | Functional SuSiE. It localizes variants and estimates where along a genomic region they affect a molecular profile, such as DNA methylation. It models spatial structure using wavelets or a hidden Markov model. |
| SuSiE-rRSS | Fine-maps association summary statistics while accounting for differences in linkage disequilibrium (LD) between the GWAS sample and the reference panel. |
| ColocBoost | A multi-trait colocalization method that can scan hundreds of molecular and GWAS traits. It identifies which traits share each genetic signal and localizes that signal to a set of candidate variants. |
| ISSAC | A pipeline to estimate splice-site usage and map cell-type-specific splicing QTL. |
| LeafCutter2 | An extension of LeafCutter that identifies splice junctions predicted to introduce premature stop codons and potentially trigger nonsense-mediated decay. |
| Torino | An empirical Bayes matrix factorization method that learns recurring RNA-seq coverage patterns across a gene and estimates their usage in each sample without predefined transcript annotations or molecular trait classes. |
| TransMap | A framework that maps distal genetic effects on individual genes and co-regulated gene programs, generates variant-level annotations, and can be extended to individual proteins and protein programs. |
| scEEMS | A machine learning method that uses fine-mapped eQTL PIPs and functional annotations to score variant–gene pairs in each cell type. These scores can improve fine-mapping resolution and power in eQTL studies and GWAS. |
| Watershed | Combines molecular outliers across modalities with functional annotations to estimate the probability that nearby rare variation has a regulatory effect in a carrier. |
| cV2F | Consensus variant-to-function classifier. Here it uses genome-wide functional and xQTL annotations to predict which variants have high PIPs or VCPs across AD GWAS. |
| sLDSC | Stratified LD score regression. Here it estimates how per-variant heritability varies with FunGen-xQTL PIPs while accounting for LD and other functional annotations. |
| EOO | Excess of overlap analysis for functional annotation enrichment. The fraction of tested variants in an annotation divided by the fraction of background variants in that annotation. |
| TWAS | Transcriptome-wide association study. It tests gene-level associations with a trait using genetic predictors of gene expression. |
| qTWAS | Quantile TWAS. It tests trait associations using genetic predictors fitted at different quantiles of a molecular phenotype. |
| cTWAS | Causal TWAS. It jointly models genetically predicted expression of nearby genes and direct effects of nearby variants to distinguish putative causal effects from associations induced by LD. |
| M-cTWAS | Multigroup causal TWAS. An extension of cTWAS that jointly models molecular predictors from multiple contexts along with direct effects of nearby variants. |
| MR | Mendelian randomization. |

*Table S3 (continued)*

| Term | Meaning |
| --- | --- |
| **Posterior statistics and derived quantities** | |
| CS | Credible set. For one QTL, the highest-weighted variants whose combined posterior probability reaches the required coverage, usually 95%. |
| CoS | Colocalization confidence set. For a QTL shared by a specified group of traits, the highest-weighted variants whose probabilities sum to the required coverage, usually 95%. |
| PIP | Posterior inclusion probability. The probability under the fitted model that a variant contributes to at least one effect on the trait. MaxPIP is the largest PIP across all traits. |
| VCP | Variant colocalization probability. The probability assigned to a variant as the source of a shared signal in a colocalization event. MaxVCP is the largest such value across events. |
| Detectable QTL | A 95% CS or CoS in which every pair of variants has an absolute genotype-dosage correlation greater than 0.8. |
| Mappable QTL | A detectable QTL whose set contains at most three variants. |
| xEvent | A molecular feature within a data type for which the PIPs across tested variants sum to at least 0.95. For an eGene, this sum estimates the expected number of eQTL. |
| **Cell types** | |
| Mic | Microglia. |
| Ast | Astrocytes. |
| Oli | Oligodendrocytes. |
| OPC | Oligodendrocyte precursor cells. |
| Exc | Excitatory neurons. |
| Inh | Inhibitory neurons. |
| **Brain regions** | |
| DLPFC | Dorsolateral prefrontal cortex. |
| PCC | Posterior cingulate cortex. |
| AC | Anterior caudate. |
| BM | Brodmann area (BM10, BM22, BM36, BM44). |
| GFM, GTS, SVZ, THA | MiGA sampled medial frontal gyrus (GFM), superior temporal gyrus (GTS), subventricular zone (SVZ) and thalamus (THA). |
| **Cohorts and datasets** | |
| MSBB | Mount Sinai Brain Bank. |
| MiGA | Microglia Genomic Atlas. |
| ROSMAP | Religious Orders Study and Rush Memory and Aging Project. |
| STARNET | Stockholm-Tartu Atherosclerosis Reverse Networks Engineering Task. |
| Knight-ADRC | Charles F. and Joanne Knight Alzheimer Disease Research Center. |
| CUIMC1 | ROSMAP single-nucleus RNA sequencing dataset from Columbia University Irving Medical Center.[8] |
| CUIMC2 | ROSMAP dataset measuring RNA and chromatin accessibility in the same nuclei, from Columbia University Irving Medical Center.[79] |
| MIT | ROSMAP single-nucleus dataset from the Massachusetts Institute of Technology.[138] |

*Table S3 (continued)*

| Term | Meaning |
| --- | --- |
| snRNA-mega | Pooled analysis of the CUIMC1, CUIMC2 and MIT single-nucleus datasets for expression and splicing, starting from the original RNA molecule counts for each nucleus. |

#### Table S4. xQTL discovery and sharing across modalities and contexts

Single-trait and multi-context xQTL counts and colocalization event counts by modality and context, with CS or CoS sizes, mappable fractions and the fraction outside the conventional $\pm 1$ Mb *cis* window. Colocalization summaries also include gene counts and the number of molecular traits per event.

#### Table S5. AD locus support by method, dataset and modality

Numbers of AD loci supported by each method, dataset and molecular modality, distinguishing *cis*-only, *trans*-only and combined support.

#### Table S6. Follow-up GWAS support at xQTL-prioritized AD loci

Counts give the number of loci reaching genome-wide significance out of the number evaluated. Enrichment divides the matched prioritized-locus rate by the weighted control rate. Parentheses give bootstrap 95% confidence intervals; $\infty$ indicates an unbounded upper limit. The two-sided Fisher's exact test for the unmatched main comparison gave $P = 6.19 \times 10^{-7}$ (**Supplementary Methods**).

| | Unmatched | | Matched | | |
| --- | --- | --- | --- | --- | --- |
| **Analysis** | **Prioritized** | **Controls** | **Prioritized** | **Weighted controls (%)** | **Enrichment (95% CI)** |
| **Main analysis** | 17/47 | 5/114 | 10/33 | 3.07 | 9.86 (2.42–$\infty$) |
| Exclude *APOE* | 17/47 | 5/114 | 10/33 | 3.07 | 9.86 (2.33–$\infty$) |
| Exclude *MAPT* | 17/47 | 5/114 | 10/33 | 3.07 | 9.86 (2.60–$\infty$) |
| Exclude *APOE* and *MAPT* | 17/47 | 5/114 | 10/33 | 3.07 | 9.86 (2.46–$\infty$) |
| Wider $P$ bins | 17/47 | 5/114 | 10/33 | 3.69 | 8.20 (2.43–152.03) |
| Controls more than 2 Mb from loci | 17/47 | 2/95 | 10/32 | 0.69 | 45.00 (9.33–$\infty$) |
| Prioritized loci more than 1 Mb from known signals | 16/39 | 5/114 | 10/29 | 3.20 | 10.78 (2.61–$\infty$) |
| Do not merge nearby loci | 18/49 | 5/114 | 11/35 | 2.90 | 10.84 (2.71–$\infty$) |
| Coarser MAF bins | 17/47 | 5/114 | 9/34 | 2.24 | 11.81 (2.70–$\infty$) |
| Distance filter for prioritized loci and coarser MAF bins | 16/39 | 5/114 | 9/30 | 2.22 | 13.50 (2.83–$\infty$) |
| Include *trans*-xQTL | 17/47 | 5/114 | 10/33 | 3.07 | 9.86 (2.41–$\infty$) |
| 2026 EADB no-proxy outcome | 13/47 | 2/94 | 7/33 | 2.02 | 10.50 (1.82–$\infty$) |
| 2026 EADB no-biobank outcome | 5/48 | 3/109 | 3/34 | 2.52 | 3.50 (0.00–$\infty$) |

#### Table S7. Unified annotation of 226 AD candidate loci

Unified annotations for the 226 AD candidate loci, recording locus identifiers, contributing GWAS and 95% CSs or CoSs, discovery analyses, lead variants and molecular support. The `Effect allele` column gives the alternate allele in the variant ID. Gene and molecular-event assignments include their modality, context, evidence tier and supporting analysis and CS or CoS identifiers.

#### Table S8. Prioritized AD genes with T1–T5 evidence tiers

Prioritized AD genes and their strongest evidence tier (T1–T5) across loci and contexts.

### Table S9. AD gene prioritization across brain QTL studies

| Study | Statistical methods | GWAS analysis | RNA sample size | AD gene counts | Gene evidence groups | Molecular traits |
| --- | --- | --- | --- | --- | --- | --- |
| SingleBrain[2] | *cis*/*trans*-eQTL meta-analysis; variant fine-mapping; pairwise *COLOC*; MR | Marginal summary statistics; selected-locus fine-mapping | 757 unique donors; 927–945 cohort records per major cell type | 91 colocalization only; 47 colocalization + MR; 138 total | Colocalization only; colocalization with MR support | Gene expression across cell types and subtypes |
| PsychAD snTWAS[9] | Expression prediction; summary-statistic TWAS; single- and multi-cell-type *FOCUS*; cross-ancestry TWAS meta-analysis | Marginal summary statistics for snTWAS | 904–918 European-ancestry donors per major cell type; 924 in bulk DLPFC comparator | 141 TWAS only; 269 TWAS + *FOCUS*; 410 total | TWAS only; TWAS with *FOCUS* support | Gene expression in bulk tissue, pooled nuclei, cell classes and subclasses |
| FunGen-xQTL | Single-trait, multi-context and multi-gene xQTL fine-mapping; *fSuSiE* for epigenomic traits; multi-trait *ColocBoost*; *TransMap* program construction and *trans*-QTL mapping; robust fine-mapping of summary statistics; TWAS, cTWAS and MR | Genome-wide robust fine-mapping (*SuSiE-rRSS*); multi-GWAS colocalization | 733–737 donors per major cell type; 784 in ROSMAP bulk DLPFC | T1 26; T2 39; T3 65; T4 57; T5 166; T6 90 (T1–T4 total 187) | T1–T6, combining localized *cis* evidence and gene-level analyses | Gene expression; bulk intron usage (productive and NMD-linked unproductive splicing); single-nucleus splice-site usage (SSU); transcriptomic patterns and expression programs; DNA methylation, histone acetylation, chromatin accessibility, protein abundance, glycosylation and metabolites |

SingleBrain gene nominations were taken from Supplementary Tables 11 and 13, which include SAIGE-QTL colocalization results. Colocalization required PP4 $> 0.8$ in any of four AD GWAS across all reported cell types and subtypes; MR support was as reported in Figure 4a. PsychAD counts use the AD All-Aggregate row in its Supplementary Table 18, pooling snBulk, class and subclass resolutions. *FOCUS* support required TWAS FDR $\leq 0.05$ and gene PIP $\geq 0.5$. Its cross-ancestry meta-analysis used individual-level TWAS, separate from this AD list. FunGen-xQTL included 2,328 participants across 77 datasets and eight modalities; the RNA sample sizes shown are context-specific. NMD denotes nonsense-mediated decay. FunGen-xQTL tier definitions and RNA-trait construction are given in **Methods**; participant counts are detailed in **Table S17**. Evaluations use genes represented in the corresponding expression or annotation background.

#### Table S10. *TMEM106B* molecular evidence and follow-up analyses

Molecular evidence at *TMEM106B*, including AD-colocalized and other xQTL, mediation analyses and downstream gene programs. Joint colocalization and mediation results are shown in **Extended Data Figure 3** and **Figure S10**, with full mediation estimates in **Table S11**. CLEAR network and protein interaction results are listed in **Table S12**.

| Evidence type | Study or molecular context | Credible set or analysis | Sentinel variant | Interpretation | Source |
|---|---|---|---|---|---|
| **AD GWAS and colocalized xQTL** | | | | | |
| GWAS fine-mapping | Bellenguez 2022 | chr7:12211934–12244752, 77 variants | chr7:12229042 | AD credible set spans *TMEM106B* and nearby regulatory sequence. | This study |
| GWAS fine-mapping | Wightman 2021, excluding 23andMe | chr7:12212914–12244382, 75 variants | chr7:12243650 | AD credible set supports the same locus. | This study |
| GWAS fine-mapping | Wightman 2021, excluding UK Biobank and 23andMe | chr7:12210752–12244382 | chr7:12242825 | AD credible set supports the same locus. | This study |
| GWAS fine-mapping | Wightman 2021, full GWAS | chr7:12210752–12244382, 66 variants | chr7:12229132 | AD credible set supports the same locus. | This study |
| mQTL | Parietal cortex, Knight-ADRC | chr7:11247223–13179137, 321 variants | chr7:11341466 | Colocalizes with AD, implicating methylation as another molecular trait at the locus. | *fSuSiE*[17] |
| mQTL | BM44, MSBB | chr7:11240946–13209087, 131 variants | chr7:12116553 | Colocalizes with AD in MSBB. | *fSuSiE*[17] |
| mQTL | DLPFC, ROSMAP | chr7:11247184–12575508, 66 variants | chr7:11638213 | Colocalizes with AD in ROSMAP. | *fSuSiE*[17] |
| haQTL (H3K9ac) | DLPFC, ROSMAP | chr7:11269697–12441763, 6 variants | chr7:11269697 | The six-variant chromatin QTL colocalizes with AD. | *fSuSiE*[17] |
| Bulk eQTL | Parietal cortex, Knight-ADRC | chr7:12194394–12244849, 23 variants | chr7:12194394 | Expression colocalizes with AD. | FunGen-xQTL Atlas[13] |
| Bulk eQTL | Posterior cingulate, ROSMAP | chr7:12194222–12244804, 35 variants | chr7:12244247 | Expression colocalizes with AD in posterior cingulate cortex. | FunGen-xQTL Atlas[13] |
| Bulk sQTL | Posterior cingulate, ROSMAP | chr7:12145981–12183547, 24 variants | chr7:12160460 | Splicing colocalizes with AD. | *LeafCutter2*[37] |
| tpQTL | Posterior cingulate, ROSMAP | chr7:12212914–12244804, 45 variants | chr7:12225111 | The transcriptomic pattern colocalizes with AD. | *Torino*[38] |
| tpQTL | Posterior cingulate, ROSMAP | chr7:12207683–12245514, 101 variants | chr7:12207704 | The transcriptomic pattern colocalizes with AD. | *Torino*[38] |
| tpQTL | Posterior cingulate, ROSMAP | chr7:12225111–12232490, 22 variants | chr7:12225111 | The transcriptomic pattern colocalizes with AD. | *Torino*[38] |
| tpQTL | Anterior caudate, ROSMAP | chr7:12228211–12240135, 18 variants | chr7:12233870 | The transcriptomic pattern colocalizes with AD. | *Torino*[38] |
| tpQTL | Anterior caudate, ROSMAP | chr7:12223912–12245514, 47 variants | chr7:12228456 | The transcriptomic pattern colocalizes with AD. | *Torino*[38] |
| tpQTL | Anterior caudate, ROSMAP | chr7:12227926–12240135, 21 variants | chr7:12228842 | The transcriptomic pattern colocalizes with AD. | *Torino*[38] |
| tpQTL | DLPFC, ROSMAP | chr7:12215808–12236419, 75 variants | chr7:12223912 | The transcriptomic pattern colocalizes with AD. | *Torino*[38] |
| Bulk sQTL | Anterior caudate, ROSMAP | chr7:12214241–12245703, 22 variants | chr7:12236408 | Splicing colocalizes with AD. | *LeafCutter2*[37] |
| sn-sQTL | Excitatory neuron, ROSMAP-CUIMC1 | chr7:12210752–12244382, 73 variants | chr7:12229042 | The splicing and Bellenguez 2022 GWAS credible sets share a sentinel variant. | *ISSAC*[15] |
| pQTL | DLPFC, ROSMAP | chr7:12225111–12245514, 44 variants | chr7:12229042 | *TMEM106B* protein abundance colocalizes with AD. | FunGen-xQTL Atlas[13] |
| glycoQTL | DLPFC, ROSMAP | Multiple credible sets spanning chr7:12211934–12245514 | chr7:12228456, chr7:12223912 | In the joint analysis, unadjusted gp_8489 and gp_8490 and protein-adjusted gp_8490 colocalize with AD and protein abundance. | Brain glycoproteomics[14] |
| Local *trans*-eQTL program | Excitatory neuron, ROSMAP-CUIMC | Multiple credible sets spanning chr7:12194221–12246599 | chr7:12228456, chr7:12194222, chr7:12212493 | Links the protein abundance signal to distal gene programs in excitatory neurons. | *TransMap*[16] |
| *CTSB trans*-eQTL | Excitatory neurons, ROSMAP | 65-variant joint CoS | chr7:12228456 | *CTSB* expression shares a CoS with AD and *TMEM106B* protein abundance. | This study |
| fQTL | Excitatory neuron subtype 3, ROSMAP-CUIMC | chr7:12194222–12245514, 96 variants | chr7:12228456 | Cell-fraction QTL for excitatory neuron subtype 3. | This study |
| **Additional xQTL** | | | | | |
| eQTL | Thalamus, MiGA | chr7:11912183–11931025, 11 variants | chr7:11928644 | Microglial eQTL without detected AD colocalization. | FunGen-xQTL Atlas[13] |
| eQTL | Blood macrophage, STARNET | chr7:12163271–12273382, 26 variants | chr7:12204880 | Peripheral eQTL without detected AD colocalization. | FunGen-xQTL Atlas[13] |
| eQTL | Excitatory neuron, ROSMAP-MIT | chr7:12198922–12284400, 8 variants | chr7:12283822 | Cell-type-specific eQTL without detected AD colocalization. | FunGen-xQTL Atlas[13] |

| Evidence type | Study or molecular context | Credible set or analysis | Sentinel variant | Interpretation | Source |
| --- | --- | --- | --- | --- | --- |
| eQTL | Excitatory neuron, ROSMAP-MEGA | chr7:12198922–12272890, 15 variants | chr7:12260168 | Cell-type-specific eQTL without detected AD colocalization. | FunGen-xQTL Atlas[13] |
| eQTL | Inhibitory neuron, ROSMAP-MEGA | chr7:12222285–12222285, 1 variant | chr7:12222285 | Single-variant eQTL without detected AD colocalization. | FunGen-xQTL Atlas[13] |
| Bulk sQTL | DLPFC, ROSMAP | chr7:11267790–11998188, 3 variants | chr7:11998188 | Splicing QTL without detected AD colocalization. | *LeafCutter2*[37] |
| tpQTL | DLPFC, ROSMAP | chr7:12215808–12238147, 75 variants | chr7:12215808 | Transcriptomic pattern QTL without detected AD colocalization. | *Torino*[38] |
| tpQTL | DLPFC, ROSMAP | chr7:12211934–12245514, 102 variants | chr7:12243601 | Transcriptomic pattern QTL without detected AD colocalization. | *Torino*[38] |
| q-eQTL | Excitatory neuron, ROSMAP-MEGA | chr7:12057779–12321711, 299 variants | chr7:12086129 | The genetic association varies across expression quantiles. | Distributional QTL[40] |
| iQTL (*APOE* genotype) | Excitatory neuron, ROSMAP-MEGA | chr7:12086129–12124984, 2 variants | chr7:12086129 | The expression association at *TMEM106B* varies with *APOE* genotype. | Distributional QTL[40] |
| *trans*-eQTL programs | DLPFC, PCC, AC, inhibitory neuron, oligodendrocyte | Multiple credible sets spanning chr7:11994568–12399871 | chr7:12212493, chr7:12244752, chr7:12229042 | *trans*-eQTL for gene programs across brain regions and cell types. | *TransMap*[16] |
| fQTL | Inhibitory neuron, astrocyte, microglia and oligodendrocyte subtypes | Multiple credible sets spanning chr7:11310411–13222994 | multiple | Cell-fraction QTL in additional neuronal and glial subtypes. | Cell-fraction QTL[8] |
| **Protein processing, mediation and gene programs** | | | | | |
| N183 glycosylation (T185S) | DLPFC glycoproteome and proteome | Coding variant in the N183 glycosylation motif | rs3173615 | Links T185S to N183 glycosylation and protein abundance. | Brain glycoproteomics[14] |
| Splicing and protein mediation | Anterior caudate splicing and DLPFC protein | Bidirectional SEM, chr7:12244247 G dosage | – | Neither direction reached nominal significance ($P = 0.062$ and $0.053$). | This study |
| Glycosylation and protein mediation | DLPFC glycoproteome and proteome | Bidirectional SEM, chr7:12228456 C dosage | – | Unadjusted gp_8489 and gp_8490 showed nominal indirect effects in both directions. None of the protein-adjusted glycopeptides did. | This study |
| Mediation of TDP-43 pathology | DLPFC protein, PCC expression and DLPFC N183 glycopeptides; TDP-43 dystrophic neurites, ROSMAP | SEM, chr7:12234787 CT dosage | – | Protein abundance showed the strongest evidence for an indirect effect ($P = 0.0074$), with weaker evidence for PCC expression ($P = 0.045$). None of the three glycopeptides reached nominal significance. | This study |
| Protein and *trans* program mediation | Excitatory neuron programs | Bidirectional SEM in 242 programs, chr7:12229042 C dosage | – | At nominal $P < 0.05$, 102 models supported protein-to-program mediation (56 positive, 46 negative) and 72 supported the reverse direction (all negative). Programs colocalizing with the protein QTL contained 48 T1–T4 AD genes in total. | *TransMap*[16] |
| TFEB/CLEAR network | Published HEK293-derived CLEAR network analyzed as a brain *trans*-QTL program | CLEAR genes and overlap with excitatory programs | – | The indirect effect from protein to CLEAR WPC1 was $-0.190$ ($P = 0.014$), and the reverse effect was $-0.052$ ($P = 0.024$). | *TransMap*[16]; CLEAR network[48–50] |
| Astrocyte-responsive neuronal programs | Excitatory neurons, ROSMAP; gene sets from astrocyte–neuron co-culture | Bidirectional SEM, chr7:12229042 C dosage | – | The indirect effect from protein to TFome WPC1 was $-0.122$ ($P = 0.0093$); the reverse effect was $-0.053$ ($P = 0.019$). | *TransMap*[16] |
| Cell fraction and *trans* program mediation | Excitatory neuron fraction and *trans* module 383 | Bidirectional SEM, chr7:12228456 C dosage | – | Neither direction reached nominal significance for module 383 (fraction to program, $P = 0.443$; reverse, $P = 0.155$). | This study |

#### Table S11. *TMEM106B* associations with AD pathology and molecular mediation

Associations and forward and reverse mediation analyses at *TMEM106B*, with tested variants, molecular traits and contexts, covariates, sample counts, effect estimates, standard errors, confidence intervals and $P$ values where available. Pathology association results include Bonferroni- and Benjamini–Hochberg-adjusted $P$ values; mediation $P$ values are nominal. Sample counts distinguish mediator measurements, outcome measurements, their overlap and the total records included in each fit. Sensitivity analyses compare estimators and covariate settings.

#### Table S12. CLEAR membership and protein interaction connections for T1–T5 AD genes

CLEAR membership and protein interaction connections for T1–T5 AD genes, with gene symbols, AD evidence tiers, source databases and interaction clusters, and membership in neuronal expression programs.

#### Table S13. *APOE*-region endophenotype associations and molecular mediation

Significant variant–endophenotype associations and molecular mediation results for the 19 prioritized *APOE*-region sets. Mediation results include analyses without mediation support. Entries identify candidate sets, tested variants, mediator genes and contexts, outcomes, covariates and model types. Association results include the reported multiple-testing-adjusted $P$ values; mediation results report direct, indirect and total effects, standard errors, 95% confidence intervals and nominal $P$ values where available. Sample counts distinguish mediator measurements, outcome measurements, their overlap and the total records included in each model. Outcome models additionally adjusted for $\varepsilon4$ dosage alone or for both $\varepsilon2$ and $\varepsilon4$ dosages. The rs429358 mediation results are from separate causal mediation analyses (quasi-Bayesian, 1,000 simulations; **Figure S11**).

#### Table S14. *APOE*-region xQTL candidate sets

The 415 candidate sets for the *APOE*-region xQTL-constrained kriging analysis, with set identifiers, member variants, associated genes, molecular traits, QTL types and contexts. Accompanying GWAS summaries include observed and predicted association scores, set-level $P$ values and reporting status. The conditional-variance kriging statistic and Bonferroni reporting rule are defined in **Methods**.

#### Table S15. ROSMAP neuropathology and cognitive associations at AD loci with xQTL support

Marginal association results for variants tested against neuropathology and cognitive traits in ROSMAP.

#### Table S16. *Watershed* posterior distributions across molecular modalities

Counts and fractions of gene–individual pairs in 40 posterior-probability bins of width 0.025 for expression, splicing and protein abundance. Fractions are normalized by the total number of pairs within each modality (**Figure S12a,b**; **Supplementary Note 5**).

#### Table S17. Analysis-ready cohort and sample summary

Analysis-ready sample counts for the 77 datasets, by cohort, molecular modality and context, with sex counts where available. Sample sizes describe genotype-matched molecular datasets or the reported sample size for external summary-statistic inputs.

#### Table S18. FILER annotation tracks used for functional overlap enrichment

The 1,150 FILER annotation tracks used for EOO analysis, with track identifiers, assay types, tissues or cell types, analysis categories, source accessions and resource versions.

#### Table S19. Annotation sets used for stratified LD score regression

Annotation definitions and sources for the 97-annotation conditioning model, with membership in the 53-annotation baseline subset. xQTL annotation inputs are identified by their use in single-context and joint multi-context analyses.

#### Table S20. Regulatory annotations and partitioned SNP-heritability estimates

Results for the 14 annotation–GWAS pairs shown in **Figure S13**, with annotation identifiers, reference-panel labels, SNP counts, genome-wide SNP heritability, SNP and heritability fractions, enrichment, regression coefficients, standardized coefficients ($\tau^*$), standard errors and nominal and adjusted $P$ values. The workbook includes column definitions. Confidence intervals use the estimate $\pm 1.96$ times its standard error, without truncation to the parameter range. Overlapping annotation fractions are not additive.
